# Temporal and subregional variation in temperature-attributable mortality and life-expectancy loss across five southern European countries

**DOI:** 10.64898/2026.12.24.26371428

**Authors:** Xinyi Chen, Florian Bonnet, Evangelos Chandakas, Remy Slama, Christopher Millett, Paolo Vineis, Marta Blangiardo, Garyfallos Konstantinoudis

**Affiliations:** School of Public Health, Imperial College London, London, UK; French Institute for Demographic Studies (Ined), Aubervilliers, France; PARSEC (Paris Research in Health, Environment and Climate), Inserm and Ecole Normale Supérieure, Paris, France; NOVA National School of Public Health, Public Health Research Centre, Comprehensive Health Research Centre, NOVA University Lisbon, Lisbon, Portugal; Centre for Research on Population and Health, Faculty of Health Sciences, American University of Beirut, Beirut, Lebanon; Grantham Institute for Climate Change and the Environment, Imperial College London, London, UK

## Abstract

Deviations from population-specific optimal temperatures increase all-cause mortality, yet evidence on trends and combined heat-cold burdens is scarce. We quantified non-optimal temperature impacts on mortality across five European countries, mapping effects across small areas and over time.

Daily all-cause mortality at subnational level in Greece, Italy, France, Spain and Portugal were linked to ERA-5 daily mean temperature data. We fitted Bayesian hierarchical distributed lag non-linear models to capture spatio-temporally varying exposure-response associations, adjusted for seasonality, long-term trends, holidays and spatial autocorrelation. We estimated the health impacts of non-optimal temperatures by country, region, year and age.

All countries showed U-shaped temperature-mortality relationships. The older populations bearing an increased burden. Almost 10% of the total observed deaths were attributed to non-optimal temperatures, leading to an average 11-month loss in life expectancy for people at age 65 years. Generally, cold dominated the burden. Higher cold-related burden (*>*9% of total deaths) were found in northeast France, both northern and southern Italy, and southern Greece; Above 2% of mortality in southern Portugal, central Spain, southern Italy and Greece were heat-related. Heat impacts increased over time in France, Greece, Italy, and Spain. Simultaneously, cold impacts decreased over time in Italy, Portugal, and Spain.

Non-optimal temperatures impose a substantial, spatially heterogeneous mortality burden across southern Europe. Rising heat-related mortality and marked regional disparities demand locally tailored, climate-responsive adaptation strategies, and strong mitigation policies.

## Introduction

Exposure to non-optimal ambient temperature, defined as deviation from a range of temperatures to which humans are adapted, is a major cause of premature mortality, with older adults, people living with chronic diseases and deprived populations disproportionately affected.^1,2^ Concurrently, anthropogenic climate change has driven substantial warming across Europe, where land temperatures have increased faster than the global average and have exceeded 2^*o*^C above pre-industrial levels.^3,4^ As a result, the health burden associated with non-optimal temperatures is expected to worsen, and projections indicate that, unless strong mitigation and adaptation measures are implemented, most European cities will experience increases in temperature-related mortality, with particularly large impacts in the Mediterranean regions. ^5^ Hence, characterising the geographical and temporal distribution of temperature-related health risks in these regions is essential for public health planning and local climate adaptation policies.

Previous European studies have quantified the mortality burden associated with non-optimal temperatures. Analyses of the 2022 summer estimated approximately 68,000 heat-related deaths across 539 million European population, with the greatest impacts observed in Mediterranean countries, including Italy, Greece, Spain, and Portugal.^6^ A health impact assessment across 854 European cities during 2000–2019, covering both heat and cold, identified a marked north-south gradient and heightened health burden in eastern Europe. ^7^ However, these studies did not assess whether temperature-related mortality risks have changed over time. Studies in a limited number of regions have reported temporal changes in temperature-related mortality, in several cases suggesting attenuated heat effects consistent with partial adaptation, although findings vary across settings and evidence for cold remains limited.^8–10^ A multi-country analysis reported adaptive mechanisms to heat in some countries, assessed by quantifying temporal shifts in the heat-mortality exposure-response relationship, but evidence extended only to 2012, leaving uncertainty about whether such adaptation has persisted/accelerated in more recent years. ^11^

Several studies have linked temperature-related premature deaths with lifespan. Some highlighted the non-linear U-/J-shaped association between temperature and years of life lost (YLL) in a small number of regions.^12–14^ A study across 14 European cities reported an annual 23,000 heat-related YLL among the urban population in the 1990s.^15^ Another Europe-wide study predicted an average loss of half and one year in life expectancy due to heat and cold, respectively, during the projection period 2041–2070 among southern European regions. ^16^ However, European evidence remains limited, with most analyses restricted to a small number of regions, on pre-2020 periods, and focused predominantly on heat-related effects in urban populations.

In this study, we investigated the spatio-temporal variation in excess mortality and life loss attributable to non-optimal temperatures in five southern European countries: Portugal, Spain, France, Italy, and Greece. Using large daily time-series datasets, we estimated age-specific and spatio-temporally varying mortality risks for adults aged 65 years or older. We then quantified the corresponding fractions and numbers of deaths attributable to heat and cold, and extended these estimates to assess temperature-attributable life burden across space, time, and age groups.

## Methods

### Data description

#### Outcome and population

We collected daily all-cause mortality data and annual population data for France (2004–2023), Greece (2004–2023), Italy (2011–2024), Portugal (2011–2023), and Spain (2004–2024) from national statistical offices and Eurostat (see Supplement Table 1). We focused the analysis on populations aged 65 years or older as they are more vulnerable to temperature exposures,^5,7,17^ and stratified by age groups (65-84, 85+, and the overall 65+). We did not consider years before 2004 to avoid bias from the anomalous 2003 summer; ^7^ the different study periods across the five countries reflect data availability.

#### Exposure

We retrieved daily mean temperature at 9km-resolution in the five countries from the ERA5-Land reanalysis product (https://cds.climate.copernicus.eu/datasets/reanalysis-era5-land?tab=overview). To match the spatial resolution of the outcome data, we aggregated temperatures to the third level of Nomenclature of Territorial Units for Statistics (NUTS3) (Supplement Figures 1 and 2) using annual population weights retrieved from WorldPop (www.worldpop.org).

#### Statistical model

We used a Bayesian hierarchical model to quantify the spatio-temporally varying non-linear effects of temperature on all-cause mortality, extending previous work. ^18^ Briefly, we modelled daily all-cause mortality using a Poisson regression with a log link and population offsets. The association between daily mean temperature and mortality was modelled using a distributed lag non-linear model, allowing for non-linear temperature effects and delayed effects over 0-21 days. Natural cubic splines were used for both temperature and lag, with temperature knots at the 10th, 75th, and 90th percentiles of the region-year-specific temperature distribution and two knots on the equally-spaced log-scaled lag dimension.^7^ The model included national holidays and day of week as categorical confounders, as well as terms accounting for seasonality, long-term temporal trends, and unmeasured spatial confounding. Temperature effects were allowed to vary across regions and years through separable spatial and temporal components.

We modelled the spatial slopes and the spatial term capturing unknown spatial confounding using BYM2 priors, allowing for dependency at the NUTS3 level and across the entire country.^19^ Temporal random effects, including the temporal slopes of the basis function and the seasonality component, were modelled using second-order random-walk processes, while long-term residual variation was modelled with a zero mean Gaussian prior with an unstructured covariance matrix. Penalised Complexity priors were used for the variance and spatial-mixing hyperparameters, with vague priors assigned to the fixed temperature-effect coefficients.^20^ Further details of the model specification and prior distributions are provided in the Supplement ‘Statistical analysis’ section.

#### Health impact assessment

Using the results of the statistical model, we estimated the exposure-response functions (ERFs) per region-year combination and quantified the cumulative relative risks (RRs) of mortality associated with temperatures across 0–21 lag days. Cumulative risks were expressed relative to the region-specific minimum mortality temperatures (MMTs), the temperature associated with the lowest mortality risk within the 1st–99th percentiles of the local temperature distribution.^21^

Using the estimated cumulative RRs, we calculated attributable fractions (AF) and number of deaths attributable to heat and cold separately as well as combined (defined as the net effect of non-optimal temperatures), together with the corresponding excess death rates per 10,000 population. We also quantified the associated life burden using loss in life expectancy (LLE) and years of life lost (YLL). We estimated the observed life expectancy from standard life tables based on observed age-specific mortality rates, while counterfactual life expectancy was estimated after removing the excess mortality attributable to non-optimal temperatures. LLE was defined as the difference between counterfactual and observed life expectancy. YLL was estimated by multiplying temperature-attributable excess deaths in each small age group by the corresponding counterfactual life expectancy, summing across small age groups above the pre-specified age threshold, and standardising the results per 100,000 population. Although COVID-19 years were used to estimate the ERFs, they were excluded from the health impact assessment to reduce pandemic-related bias. Further details of the calculation of these metrics are provided in the Supplement ‘Health impact assessment’ section.

#### Sensitivity analysis

Mortality data were obtained directly from each country’s national statistical office, to address potential discrepancies in data reporting and differences across datasets, we recalculated the burden attributable to non-optimal temperatures using weekly mortality data from Eurostat in three ways (https://ec.europa.eu/eurostat), see details in Supplement ‘Data description - Mortality data for sensitivity analysis’.

We fitted the models using Integrated Nested Laplace Approximation^22^ and generated 1,000 posterior samples to estimate temperature-related risks. Results were summarised using posterior means or medians, 95% credible intervals (CrIs), and posterior probabilities.

## Results

### Overall results

Across a study population of approximately 40 million people aged 65 and over, we recorded annual average 97,083 total observed deaths in Greece, 90,013 in Portugal, 569,770 in Italy, 310,631 in Spain, and 458,676 in France (Supplement Table 3). Mortality rates were highest in central Spain, northern Italy, and northern Greece in 2020, and in southern Portugal in 2021, consistent with the COVID-19 pandemic (Supplement Figure 3).

Overall, the association between non-optimal temperature and all-cause mortality was U-shaped, with increases in mortality risk observed at both low and high temperatures (Supplement Figures 4–8), and older populations being more vulnerable (Supplement Figure 9). The heat effect typically occurred within three days after exposure, while the cold exposure had a prolonged effect, lasting for 1–3 weeks after exposure (Supplement Figure 10). Italy had the highest number of deaths attributable to non-optimal temperatures, with 60,453 deaths annually (95% CrI: 56,986–64,007), followed by France and Spain (Table 1). However, the net AF was highest in Greece (11·59%; 95% CrI: 10·69%–12·51%), followed by Italy and France. Spain and Portugal had the lowest net AFs, and corresponding lowest LLE (*>* 9 months) at age 65. Cold accounted for more than 80% of the net AF in most countries, and this proportion reached 96% in France. Cold-related fractions were highest in Greece and France, whereas heat-related fractions ranged from 0·34% in France to 2·07% in Greece. On average, overall, cold-related deaths were associated with approximately ten months of LLE, compared with around two months for heat-related LLE.

**Table 1:**
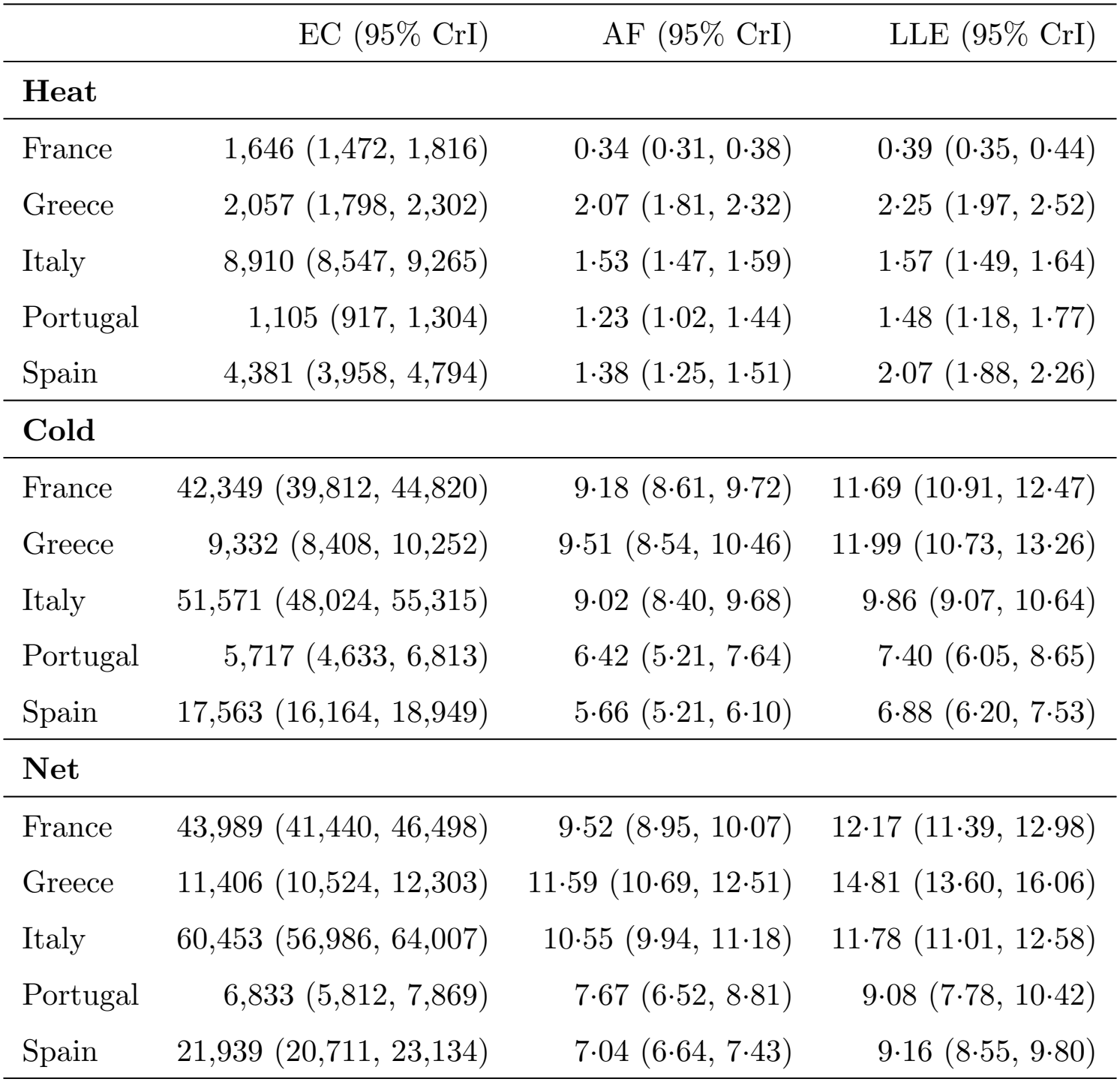
Country-level summary of heat-, cold- and non-optimal-temperature-(net) related annual average excess deaths counts (EC), attributable fraction (AF, %) for the population aged 65+, and loss in life expectancy (LLE, months) for people aged 65.

|  | EC (95% CrI) | AF (95% CrI) | LLE (95% CrI) |
|---|---|---|---|
| **Heat** |  |  |  |
| France | 1,646 (1,472, 1,816) | 0·34 (0·31, 0·38) | 0·39 (0·35, 0·44) |
| Greece | 2,057 (1,798, 2,302) | 2·07 (1·81, 2·32) | 2·25 (1·97, 2·52) |
| Italy | 8,910 (8,547, 9,265) | 1·53 (1·47, 1·59) | 1·57 (1·49, 1·64) |
| Portugal | 1,105 (917, 1,304) | 1·23 (1·02, 1·44) | 1·48 (1·18, 1·77) |
| Spain | 4,381 (3,958, 4,794) | 1·38 (1·25, 1·51) | 2·07 (1·88, 2·26) |
| **Cold** |  |  |  |
| France | 42,349 (39,812, 44,820) | 9·18 (8·61, 9·72) | 11·69 (10·91, 12·47) |
| Greece | 9,332 (8,408, 10,252) | 9·51 (8·54, 10·46) | 11·99 (10·73, 13·26) |
| Italy | 51,571 (48,024, 55,315) | 9·02 (8·40, 9·68) | 9·86 (9·07, 10·64) |
| Portugal | 5,717 (4,633, 6,813) | 6·42 (5·21, 7·64) | 7·40 (6·05, 8·65) |
| Spain | 17,563 (16,164, 18,949) | 5·66 (5·21, 6·10) | 6·88 (6·20, 7·53) |
| **Net** |  |  |  |
| France | 43,989 (41,440, 46,498) | 9·52 (8·95, 10·07) | 12·17 (11·39, 12·98) |
| Greece | 11,406 (10,524, 12,303) | 11·59 (10·69, 12·51) | 14·81 (13·60, 16·06) |
| Italy | 60,453 (56,986, 64,007) | 10·55 (9·94, 11·18) | 11·78 (11·01, 12·58) |
| Portugal | 6,833 (5,812, 7,869) | 7·67 (6·52, 8·81) | 9·08 (7·78, 10·42) |
| Spain | 21,939 (20,711, 23,134) | 7·04 (6·64, 7·43) | 9·16 (8·55, 9·80) |

### Subregional and temporal differences in attributable fractions (AFs)

Figure 1 shows the subregional annual average AFs for heat, cold, and non-optimal temperatures, with the probability that each region exceeded the overall average across all countries. Net AFs were highest in northern and southern Italy, and southern Greece, reaching or exceeding 12%. More than 9% of net AFs were also found in north-east France, Italy and Greece. Cold-related AFs showed a similar pattern, although the evidence was weaker in coastal France and central Italy. Spain had below-average cold-related AFs, while results for Portugal were mixed. Heat-related AF was highest in southern Portugal (*>*4%), where cold-related AF was generally lower. High heat-related AFs were also observed in central Spain (excluding Madrid), southern and eastern Italy, and Greece. France, north-eastern Italy, and the Atlantic coast of Spain generally had below-average heat-related AFs. Spatial patterns were similar for population aged 65–84 and those aged 85 years and older (Supplement Figures 11–12).

**Figure 1:**
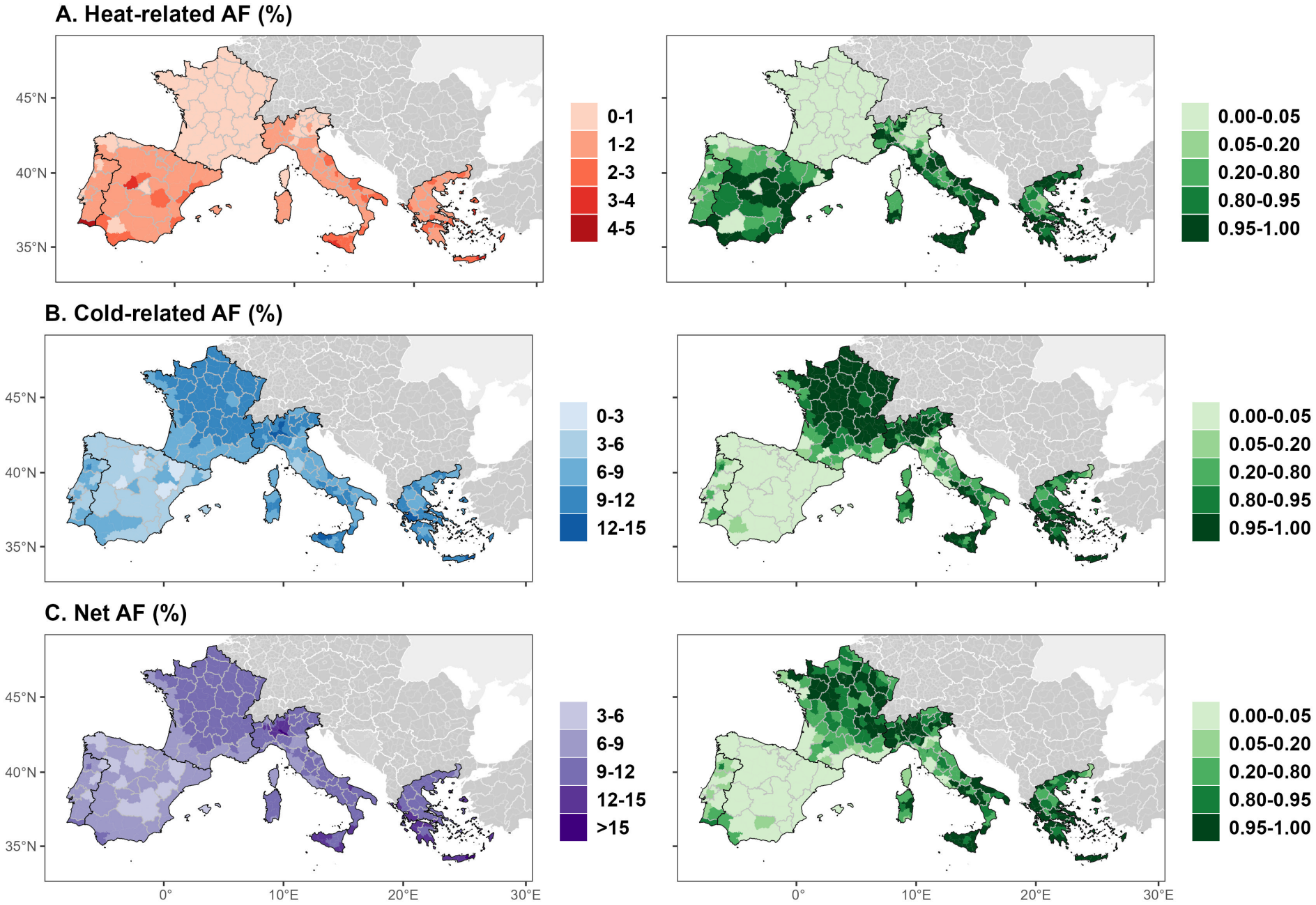
Spatial distributions of attributable fraction (AF, %) due to heat (**Panel A**), cold (**Panel B**), and non-optimal temperature (net) exposure (**Panel C**) for people aged 65 and over (annual mean, excluding 2020 and 2021) [Median estimates across the posterior samples on the **left**, and the posterior probabilities of heat-/cold-/non-optimal-temperature-related AF are higher than their respective overall mean across all countries on the **right**.]

Supplement Table 4 shows results for capital regions, Athens had the highest net AF, at 11·76% (95% CrI: 10·89%–12·78%), followed by Paris, at 9·54%. Athens also had the highest cold- and heat-related AFs, at 9·38% and 2·38%, respectively, while Paris had the second-highest cold-related AF, at 9·12%.

Figure 2 presents the temporal trends in AFs. Net AFs increased in Greece and France, declined in Portugal, and Spain, and showed no clear trend in Italy. Cold-related AFs increased in Greece and France but declined elsewhere. Heat-related AFs increased in Italy, Greece, Spain, and France. In Spain, heat-related AF reached 3·92% in 2022, exceeding the cold-related AF of 2·39% for the first time in the study (See Supplement Tables 5–7 for the yearly country-level summary). The temporal trends were similar at subregional level (Supplement Figure 13) and age groups (Supplement Figures 14–15).

**Figure 2:**
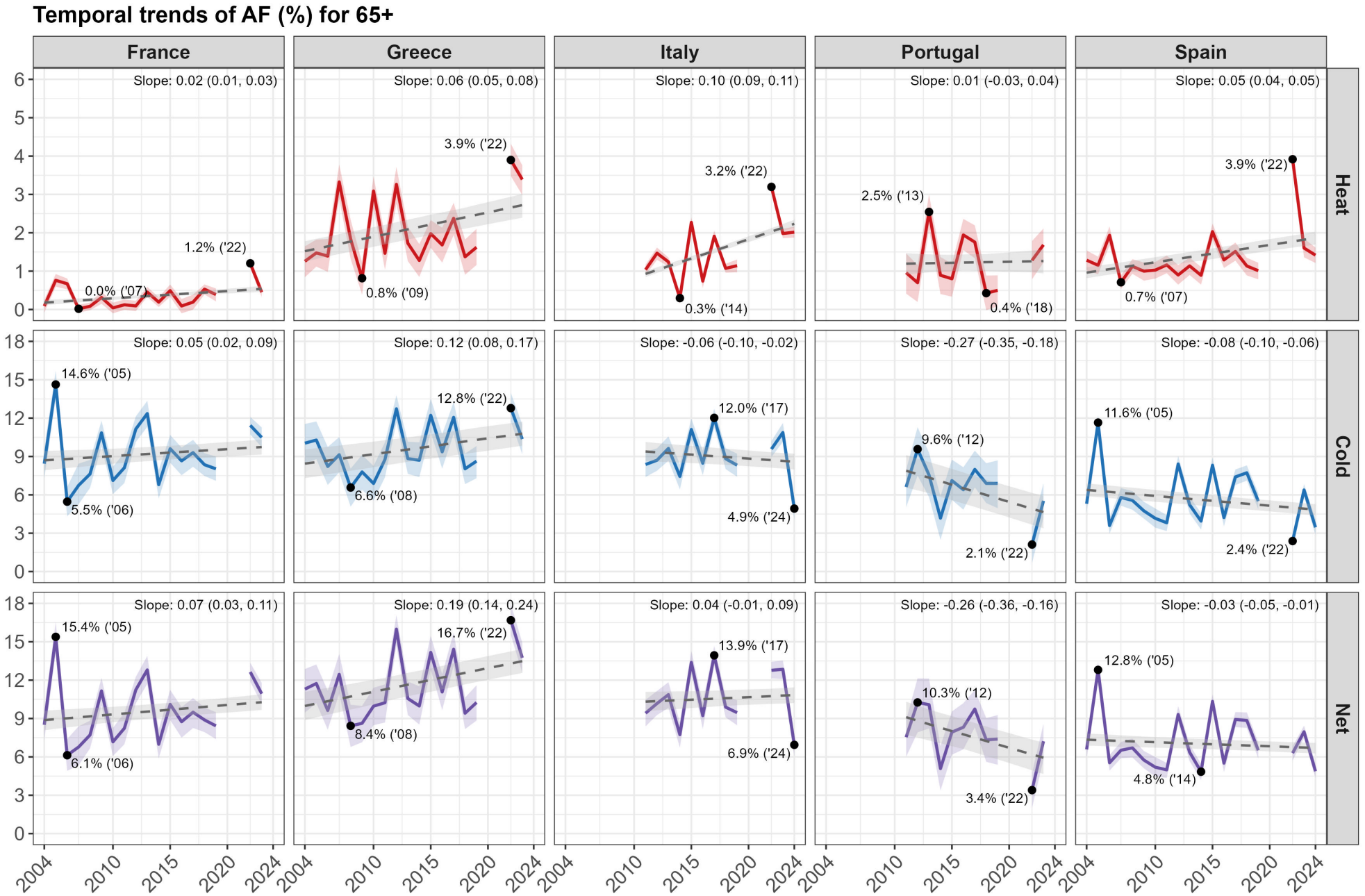
Temporal trends of the heat-, cold-, and non-optimal-temperature-related attributable fraction (AF, %) for people aged 65 years old and over [The solid lines show the median estimates, and the shaded areas represent the 95% CrIs; The minimum and maximum AF values for heat, cold, and net temperature effect (together with the corresponding years in parentheses, e.g. (^*′*^22) represents year 2022) in each country are highlighted.].

### Subregional and temporal differences in loss in life expectancy (LLE)

Figure 3 shows the spatial distributions of annual average LLE linked to heat, cold, and non-optimal temperatures and the corresponding exceedance probabilities for populations aged 65. The net effect was greatest in central-north Italy and southern/western Greece, where the associated LLEs were more than 18 months. This was followed by an LLE of more than 12 months in other parts of Greece, north-eastern France, and parts of Italy and central Spain (Madrid). Cold-related LLE showed a similar pattern, with the highest values in western Greece, northern Italy, north-eastern France, generally ranging from 12 to 18 months. Heat contributed more than 20% of the net LLE in Spain, around 15% in Greece, Italy, and Portugal, and 3% in France. Heat-related LLE was generally below three months.

**Figure 3:**
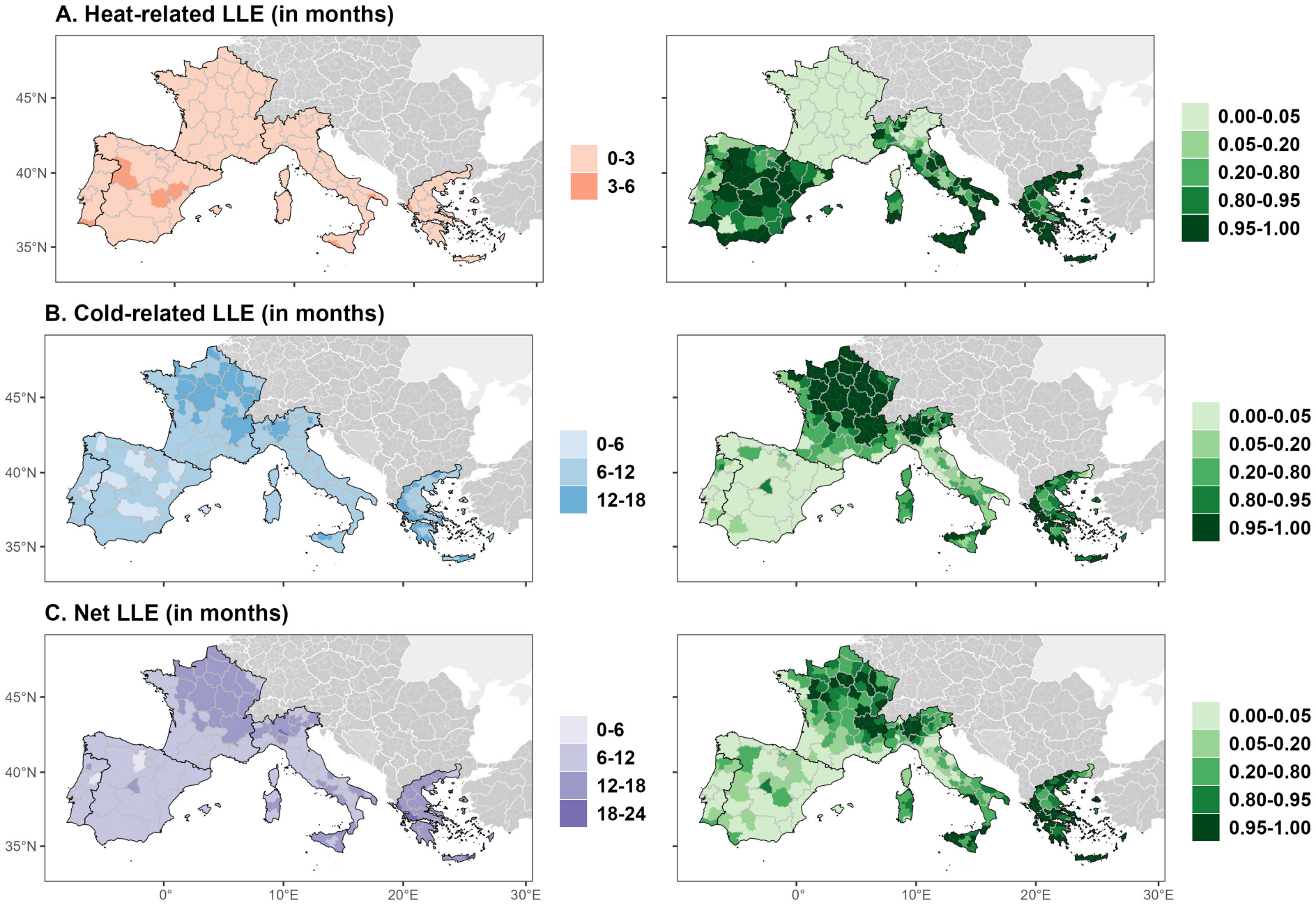
Spatial distributions of loss in life expectancy (LLE, in months) due to heat (**Panel A**), cold (**Panel B**) and non-optimal temperature (net) exposure (**Panel C**) for people aged at 65 (annual mean, exclude 2020 and 2021) [Median estimates across the posterior samples on the **left**, and the posterior probabilities of heat-/cold-/non-optimal-temperature-related LLE are higher than their respective overall mean across all countries on the **right**.]

Supplement Table 4 shows that, among capital regions, the heaviest net LLEs were in Athens and Paris (15 months), followed by Madrid (13 months). As cold exposure was the main contributor to the net burden, the greatest cold-related LLE were also in Paris (15 months) and Athens (12 months). The highest heat-related LLE were recorded in Athens (2·8 months), followed by Rome and Madrid (1·5 months).

Figure 4 presents the temporal trends in LLE at age 65. Net LLE remained largely stable in Italy and Spain, increased slightly in France by 0·12 months per year, and decreased in Greece and Portugal. Cold-related LLE declined over time in all countries except France, with the largest decrease observed in Portugal, driven mainly by 2022, followed by Greece and Spain, where LLE decreased by more than 0·15 months per year. In contrast, heat-related LLE increased in France, Italy and Spain, with the steepest increases observed in Italy and Spain, at 0·1 months per year. The temporal trends of LLE were also similar at subregional level within each country (Supplement Figure 16).

**Figure 4:**
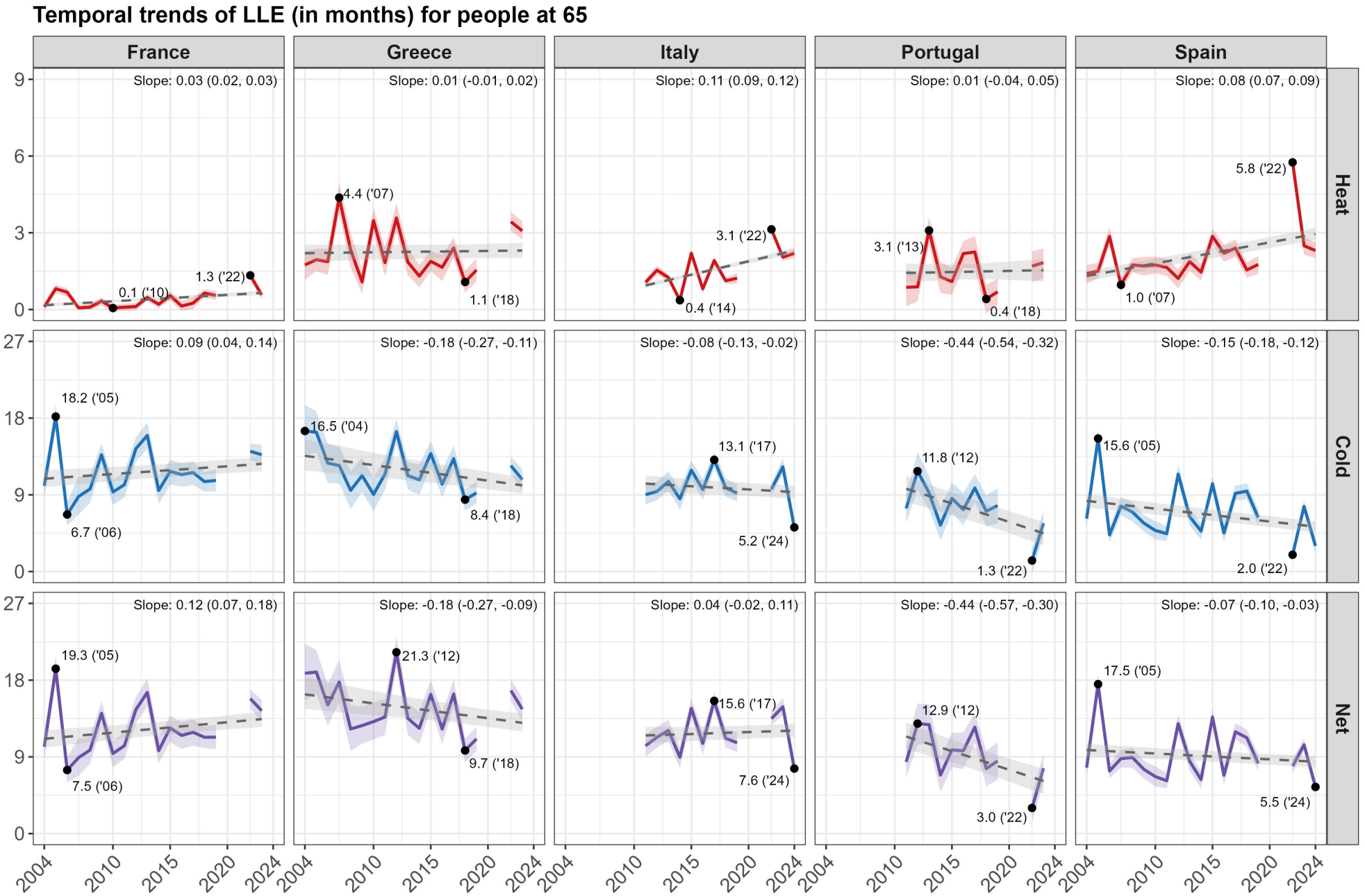
Temporal trends of the heat-, cold-, and non-optimal-temperature-related loss in life expectancy (LLE, in months) for people aged 65 years old [The solid lines show the median estimates, and the shaded areas represent the 95% CrIs; The minimum and maximum LLE values for heat, cold, and net temperature effect (together with the corresponding years in parentheses, e.g. (^*′*^22) represents year 2022) in each country are highlighted.].

### Spatio-temporal variations in AF and LLE

Supplement Figures 17–19 show the spatio-temporal variation in AFs related to heat, cold, and overall non-optimal temperature for those aged 65+, while the corresponding LLE estimates are shown in Supplement Figures 20–22. We reported the highest heat burden in year 2022, especially in central Spain: the maximum subregional heat-related AF reached 9·85%, and the corresponding LLE exceeded 15 months. The highest subregional cold burden was reported in north-central Italy in 2017, with 18·42% cold-related AF, and almost 23 months of LLE. Overall, we found the non-optimal temperatures were associated with a maximum of 21·03% deaths in western Greece in 2022, and correspondingly, 21 months of LLE. The regional annual estimates and region-year specific estimates across age groups are provided in https://doi.org/10.5281/zenodo.25524235.

### Sensitivity analysis

Our results are robust when using the Eurostat weekly data (Supplement Tables 8–10, see details in Supplement ‘Results - sensitivity analysis’).

## Discussion

In this study, we assessed the effects of non-optimal temperatures on all-cause mortality among older populations in five southern European countries. We found substantial variation in temperature-related mortality across demographic groups, geographic areas, and years. People aged 85 years and older were consistently the most vulnerable. Across geographic areas, we reported the highest heat-attributable burden in central Spain, southern Italy, southern Portugal, and Greece, and the heaviest cold burden in north-east France, northern and southern Italy, and Greece. Over time, we found diverging trends in heat and cold burden: the heat burden increased in general, and the cold burden substantially dropped in Portugal. Cold temperatures remained the dominant contributor to the net temperature effect; however, in 2022 in Spain, heat-related health burden exceeded the cold ones.

Our findings are consistent with previous studies. The estimated age-specific temperature-mortality associations were U-shaped across regions, years, and countries, with increased risks at both low and high temperature extremes and the lowest risks at intermediate, optimal temperatures.^6,7,17,21^ We also found greater vulnerability among people aged 85 years and older, likely reflecting the greater prevalence of chronic disease and reduced thermoregulatory capacity in this age group.^23^ Our reported heat-related deaths were mostly higher than those reported in the previous 2022 Europe-wide study^17^ (Supplement Table 11). This difference may be partly explained by the coarser temporal resolution used in previous studies: the use of weekly data can underestimate the exposure-response relationships, ^17^ whereas using weekly numbers of deaths to retrieve heat-related deaths may miss short-term mortality peaks within a week.^6^ Our reported numbers are not directly comparable with studies that estimate excess deaths from historical mortality trends,^24^ as differences may arise from the definition of excess heat. For example, temperatures higher than the MMT versus temperatures exceeding predefined heat-impact trigger thresholds. The selection of this baseline level can materially impact the numbers reported.^25^ Our reported attributable fractions were slightly higher than those reported in a study of 854 European cities,^7^ possibly because that study included a broader population aged 20 years and older. Other sources of the observed differences may reflect methodological choices, including the use of time-varying exposure-response functions in our study, as well as differences in the study period and spatial coverage. Nevertheless, we emphasise the value of considering the different sources of evidence together within a broader, more holistic framework. In line with the literature, cold imposed a substantially greater life burden than heat, with cold exposure associated with an average reduction of approximately ten months in life expectancy across the five countries, compared with 1·5 months attributable to heat.^13,16^

We found diverging trends in heat and cold burden across the five countries over the study period. A previous multi-country, multi-city study spanning a considerably longer temporal window (1985–2012) reported evidence of adaptive mechanisms to both heat and cold in Spain.^11^ In our analysis, heat-related burden increased in Italy, Greece, Spain, and France, driven by the exceptionally warm summers recorded in the most recent years of the study period. Earlier evidence from Italy found that heat-related relative risks attenuated between 1999–2002 but remained stable thereafter.^26^ In line with our findings, a study in Greece reported consistent heat-related risks during 2000–2019.^10^ For cold-related mortality, the downward trend we observed was more modest than that reported in the earlier study,^11^ and was concentrated in the most recent years in Italy, Portugal and Spain, mainly reflecting milder winters (Supplement Figure 2). Shifts in population vulnerability during the COVID-19 pandemic may also have contributed to the observed trends, although this explanation is less consistent with the simultaneous increase in heat-related burden across the same countries.

The mortality risk attributable to non-optimal temperatures shows substantial subregional heterogeneity. Consistent with the literature, cities and regions in Greece, Spain, and southern Italy were most affected by heat, whereas heat-related mortality in France was low and showed little spatial gradient (except in the exceptional 2022 summer).^7,17^ Regions in Portugal, southern Spain, north and southern Italy, north-east France, and Greece were the ones most affected by cold, consistent with previous study. ^7^ The observed spatial variation in heat- and cold-related mortality can be primarily explained by variations in non-optimal temperatures, but also by other spatial characteristics that have been reported to modify population vulnerability to non-optimal temperatures. These include environmental conditions (e.g., green space access, air-pollution, building structures),^27^ demographic characteristics (e.g., age and sex decomposition, socioeconomic deprivation, urbanicity),^1,18,28^ health (e.g., prevalence of chronic conditions and health care capacity, access, resilience and preparedness),^2^ and local adaption policies (e.g., heat warnings, cooling centres and targetted toolkits).^5^

Temperature-related mortality operates through fundamentally different pathways for heat and cold. Heat-related mortality is acute; the exposure-response relationship is rapid, with risk peaking within 0–3 days of exposure, consistent with direct physiological mechanisms including hyperthermia, cardiovascular strain and haemoconcentration.^29^ Cold mortality is more complex. Extreme cold can cause death acutely through two channels: direct cardiovascular stress in older adults with pre-existing disease, and hypothermia, which disproportionately affects socially marginalised groups including those experiencing homelessness and fuel poverty.^25^ However, moderate cold was the dominant contributor to cold-related mortality, mainly because moderate cold is considerably more frequent than extreme cold. Thus, even relatively small increases in mortality risk per exposure can contribute substantially to the overall absolute burden.^30^ The lag structure is mechanistically informative: cold-attributable deaths peak 1–3 weeks after exposure, a temporal signature more consistent with infectious disease mediation than direct physiological injury. Colder temperatures enhance viral survival in aerosols, impair mucociliary clearance and nasal interferon responses, and favour the indoor crowding and school attendance patterns that amplify respiratory pathogen transmission.^25^

There are several strengths in our study. To the best of our knowledge, this is the first multi-country study that provides a comprehensive assessment of the spatio-temporal patterns of temperature-related impacts across regions, years, and older age groups in southern Europe. Based on large daily time-series datasets, we characterized the spatio-temporal patterns of both heat- and cold-related impacts over a relatively long time window of almost two decades. Our modelling framework accounted for temporal adaptation in temperature-related vulnerability by allowing temperature effects to vary across years. Moreover, our joint Bayesian framework improved the stability and precision of estimates by borrowing information from neighbouring regions and adjacent years within a unified model. Finally, we provided a suite of metrics to assess the health impact of non-optimal temperatures, including life burden metrics, capturing different aspects of the effect of non-optimal temperatures on all-cause mortality.

Our study has some limitations. Although health burden estimates were derived on a yearly basis, approximately 20 years of data may not be sufficient to fully characterise long-term trends in population vulnerability to non-optimal temperatures, particularly where changes in exposure-response associations unfold gradually over successive decades. In addition, our results are subject to exposure misclassification, as daily mean outdoor temperature measured at 2 meters above the land surface may not accurately reflect actual individual-level exposure, particularly for those who spend the majority of their time indoors or in occupational settings with controlled environments. Our study is also subject to ecological bias, as group-level associations may not reflect individual-level relationships. Last, life-burden metrics were calculated using life expectancies from standard life tables. Because non-optimal temperatures disproportionately affect people with underlying chronic conditions, whose remaining life expectancy is likely to be lower than that of the general population, our results may overestimate the associated life-expectancy loss.

In conclusion, we provided the first comprehensive assessment of temporal changes in temperature-related mortality and life-expectancy burden across five southern European countries, accounting for age-specific vulnerability among older populations and spatial variation. Although cold exposure continued to account for the larger share of the temperature-related mortality burden, its contribution declined over time in Italy, Portugal and Spain, while heat-related burden increased in Italy, Greece and Spain. These diverging trends highlight the need to maintain and strengthen cold-related health interventions while urgently improving heat-adaptation measures. The marked spatial heterogeneity in temperature-related vulnerability further emphasises the importance of tailored, region-specific strategies to protect populations from both cold and increasingly harmful heat exposure. The substantial heat-related mortality observed in recent years underscores the growing health burden associated with rising temperatures and the continuing need to strengthen heat-health protection measures.

## Contributors

G.K. conceived the study. G.K. and M.B. supervised the study. E.C. retrieved the mortality and population data in Greece. F.B. retrieved the mortality data in France. X.C. downloaded and cleaned the mortality, population, and covariate data. X.C. developed the initial study protocol in discussion with F.B., M.B. and G.K. X.C. developed the statistical model, wrote the code for the analysis, and extracted the results. F.B. and G.K. validated the results. R.S.,

C.M. and P.V. helped with the critical interpretation of the results in France, Portugal and Italy. X.C. wrote the initial draft and all the authors contributed in reviewing the paper. All authors read and approved the final version for publication.

## Data availability

The daily mean temperature data, posterior results of exposure-response functions (ERFs) derived in this work, and the detailed estimates of health impact assessment are publicly available in a Zenodo repository https://doi.org/10.5281/zenodo.25524235. The daily mortality data was obtained from national statistical offices in Greece, France, Portugal and Spain, therefore cannot be shared due to restricted data use agreement. The daily mortality data for Italy is provided to reproduce the results. We also refitted the models with spatially varying temperature effect only, and the corresponding ERFs are also available in this repository per country, region, and age group. The R code used to fit the model and reproduce the analysis is available on https://github.com/fxinyichen/5EU.

## Acknowledgment

G.K. is supported by an Imperial College Research Fellowship and a European Union’s Horizon Europe research and innovation programme under grant agreement No 101296211 (EUROASIS project). X.C. is supported by an Imperial College London President’s PhD Scholarship. C.M. is supported by the National Institute for Health and Care Research Global Health Research Centre on Non-Communicable Diseases and Environmental Change (NIHR203247).

