## Supplementary material for "Temporal and subregional variation in temperature-attributable mortality and life-expectancy loss across five southern European countries": Online Supplement

[*]Corresponding author: g.konstantinoudis@imperial.ac.uk

### Contents

#### List of Supplement Tables



| | | |
|---|---|---|
| 1 | Description for mortality and population data for 65+, 65-84, and 85+ age groups across NUTS3 regions in each country. | 4 |
| 2 | Temporal coverage of 5-year age group weekly mortality data across NUTS3 regions in each country from Eurostat. | 4 |
| 3 | Deaths and population by age group and country | 7 |
| 4 | Capital-region summary of heat-, cold- and non-optimal-temperature- (net) related annual average attributable fraction (AF, %), excess mortality rate (ER, per 10,000 population), excess deaths counts (EC) for the population aged 65+, loss in life expectancy (LLE, months) for people aged 65, and years of life lost (YLL, years per 100,000 population) for people aged 65+. | 8 |
| 5 | Yearly summary of heat-related attributable fraction (AF, %), excess mortality rate (ER, per 10,000 population), excess deaths counts (EC) for the population aged 65+, loss in life expectancy (LLE, months) for people aged 65, and years of life lost (YLL, years per 100,000 population) for people aged 65+. | 9 |
| 6 | Yearly summary of cold-related attributable fraction (AF, %), excess mortality rate (ER, per 10,000 population), excess deaths counts (EC) for the population aged 65+, loss in life expectancy (LLE, months) for people aged 65, and years of life lost (YLL, years per 100,000 population) for people aged 65+. | 11 |
| 7 | Yearly summary of net-temperature-related attributable fraction (AF, %), excess mortality rate (ER, per 10,000 population), excess deaths counts (EC) for the population aged 65+, loss in life expectancy (LLE, months) for people aged 65, and years of life lost (YLL, years per 100,000 population) for people aged 65+. | 13 |
| 8 | Sensitivity analysis (i): Country-level summary of heat-, cold- and non-optimal-temperature- (net) related annual average excess deaths counts (EC), attributable fraction (AF, %) for the population aged 65+, and loss in life expectancy (LLE, months) for people aged 65. | 15 |
| 9 | Sensitivity analysis (ii): Country-level summary of heat-, cold- and non-optimal-temperature- (net) related annual average excess deaths counts (EC), attributable fraction (AF, %) for the population aged 65+, and loss in life expectancy (LLE, months) for people aged 65. | 16 |
| 10 | Sensitivity analysis (iii): Country-level summary of heat-, cold- and non-optimal-temperature- (net) related annual average excess deaths counts (EC), attributable fraction (AF, %) for the population aged 65+, and loss in life expectancy (LLE, months) for people aged 65. | 17 |
| 11 | Summary of results in existing studies. | 18 |

### List of Supplement Figures


| | | |
|---|---|---|
| 1 | Spatial distributions of summer (June - September) average daily mean temperature across years. | 19 |
| 2 | Spatial distributions of winter (November - February) average daily mean temperature across years. | 20 |
| 3 | Spatial distributions of annual mortality rates for population over 65 years old across years. | 21 |
| 4 | Spatio-temporally varying relative risk for 65-84 (**Panel A**), 85+ (**Panel B**), and 65+ (**Panel C**) age groups in Portugal. | 22 |
| 5 | Spatio-temporally varying relative risk for 65-84 (**Panel A**), 85+ (**Panel B**), and 65+ (**Panel C**) in Spain. | 23 |
| 6 | Spatio-temporally varying relative risk for 65-84 (**Panel A**), 85+ (**Panel B**), and 65+ (**Panel C**) in France. | 24 |
| 7 | Spatio-temporally varying relative risk for 65-84 (**Panel A**), 85+ (**Panel B**), and 65+ (**Panel C**) in Italy. | 25 |
| 8 | Spatio-temporally varying relative risk for 65-84 (**Panel A**), 85+ (**Panel B**), and 65+ (**Panel C**) in Greece. | 26 |
| 9 | Age-group-specific nationwide relative risk across temperature percentiles (1st-99th) in each country [The solid lines show the median estimates, and the shaded areas represent the 95% CrIs]. | 27 |
| 10 | Illustration of exposure-lag-response associations with the capital regions for the population aged 65+ in 2019. [The surfaces represent the median estimates of relative risk (RR) at specific temperature-lag; the lightblue curves illustrate cold-related lag-response association with the temperature closest to $5^\circ$C for each region-year; while the lightred curves show the heat-related lag-response relationship with the temperature closest to $30^\circ$C.] | 28 |
| 11 | Spatial distributions of attributable fraction (AF, %) due to heat (**Panel A**), cold (**Panel B**) and non-optimal temperature (net) exposure (**Panel C**) for people aged 65-84 (annual mean, exclude 2020 and 2021) [Median estimates across the posterior samples on the **left**, and the posterior probabilities of heat-/cold-/non-optimal-temperature-related AF is higher than their respective overall mean across all countries on the **right**.] | 29 |
| 12 | Spatial distributions of attributable fraction (AF, %) due to heat (**Panel A**), cold (**Panel B**) and non-optimal temperature (net) exposure (**Panel C**) for people aged 85 and over (annual mean, exclude 2020 and 2021) [Median estimates across the posterior samples on the **left**, and the posterior probabilities of heat-/cold-/non-optimal-temperature-related AF is higher than their respective overall mean across all countries on the **right**.] | 30 |
| 13 | Temporal trends of the heat-, cold-, and non-optimal-temperature-related attributable fraction (AF, %) across NUTS3 regions for people aged 65+. | 31 |
| 14 | Temporal trends of the heat-, cold-, and non-optimal-temperature-related AF (%) for people aged 65-84 [The solid lines show the median estimates, and the shaded areas represent the 95% CrIs; The minimum and maximum AF values for heat, cold, and net temperature effect in each country are highlighted.]. | 32 |
| 15 | Temporal trends of the heat-, cold-, and non-optimal-temperature-related AF (%) for people aged 85 years old and over [The solid lines show the median estimates, and the shaded areas represent the 95% CrIs; The minimum and maximum AF values for heat, cold, and net temperature effect in each country are highlighted.]. | 33 |
| 16 | Temporal trends of the heat-, cold-, and non-optimal-temperature-related loss in life expectancy (LLE, in months) across NUTS3 regions for people aged at 65. | 34 |
| 17 | **A.** Spatio-temporal distributions of median attributable fraction (AF, %) due to heat exposure for people aged 65 and over; **B.** The posterior probability of heat-related AF is higher than the overall mean for those aged 65+ across all countries. | 35 |
| 18 | **A.** Spatio-temporal distributions of median attributable fraction (AF, %) due to cold exposure for people aged 65 and over; **B.** The posterior probability of cold-related AF is higher than the overall mean for those aged 65+ across all countries. | 36 |
| 19 | **A.** Spatio-temporal distributions of median net attributable fraction (AF, %) due to non-optimal temperature exposure for people aged 65 and over; **B.** The posterior probability of net AF is higher than the overall mean for those aged 65+ across all countries. | 37 |
| 20 | **A.** Spatio-temporal distributions of median loss in life expectancy (LLE, in months) due to heat exposure for people aged at 65; **B.** The posterior probability of heat-related LLE is higher than the overall mean for those aged 65 across all countries. | 38 |
| 21 | **A.** Spatio-temporal distributions of median loss in life expectancy (LLE, in months) due to cold exposure for people aged at 65; **B.** The posterior probability of cold-related LLE is higher than the overall mean for those aged 65 across all countries. | 39 |
| 22 | **A.** Spatio-temporal distributions of median net loss in life expectancy (LLE, in months) due to non-optimal temperature exposure for people aged at 65; **B.** The posterior probability of net LLE is higher than the overall mean for those aged 65 across all countries. | 40 |

### Supplement text

#### Data description

**Supplement Table 1: Description for mortality and population data for 65+, 65-84, and 85+ age groups across NUTS3 regions in each country.**

| Country | Daily mortality source | Annual population source (date) | Period |
|---|---|---|---|
| Greece | Hellenic Statistical Authority [1] | Eurostat [2] (Jan 1st) ⋆ | 2004–2023 |
| Portugal | Statistics Portugal [3] | Statistics Portugal [3] (Dec 31st) | 2011–2023 |
| Italy | Istat (Italian National Institute of Statistics) [4] | Istat [4] (Jan 1st) | 2011–2024 |
| Spain | Ine (National Statistics Institute of Spain) [5] | Ine [5] (Jan 1st) | 2004–2024 |
| France | Insee (National Institute of Statistics and Economic Studies (France)) [6] | Insee [6] (Jan 1st) | 2004–2023 |

⋆ As the population data for people aged 65-84 and 85+ were not available for each year in Greece, we estimated the population for these two age groups based on the proportion of over 85 population within the 65+ population across all the NUTS3 regions in 2015 (the year closest to the mid year of our study period) [1] and the yearly population data for people over 65 years old from 2004 to 2023 [2]. The proportions of adults aged 85+ in each NUTS3 region were calculated by the 2015 annual population of this age group divide by the overall population greater than or equal to 65 years old in 2015. We applied this region-specific proportion to all the years (2004–2023) and estimated the daily population of 65-84 and 85+ age groups across NUTS3 regions and years based on the linearly interpolated daily population (explained in the next paragraph) for the 65+ age group in Greece.

##### Daily population for 65-84, 85+, and 65+ age groups:

Since the population data is only available on annual basis for the five countries (on January 1st for the Greece, Italy, France and Spain; and on December 31st for Portugal), we linearly interpolated them to retrieve daily population. For instance in Italy, we assumed that the reported annual population corresponds to the population on January 1 of each year. We further assumed that population changes linearly over the course of the year, meaning there is a straight-line relationship between calendar date and population between two consecutive January 1 estimates. Based on this assumption, we interpolated population values for each day and used these estimates as the daily population.

##### Yearly mortality and population data by 5-/10-year age groups:

To better understand the life loss attributable to non-optimal temperature exposure, we also estimated annual population counts for smaller age groups across NUTS3 regions in each country. According to the data availability, we estimated the yearly population (2004–2023) in Greece at 5-year age groups (65-69, 70-74, 75-79, 80-84, and 85+) based on the proportion of each small age group within the 65+ population in 2015, similar to the approach for 65-84 and 85+ Greek population estimation. The population data were directly available in the aforementioned 5-year age groups in Portugal and France, and provided at a finer age-specific resolution in Italy. In these cases, we aggregated the annual population data to the specified 5-year age groups for each NUTS3 region. For Spain, as the mortality data is only available at 10-year age groups (65-74, 75-84, 85+) from Ine, we estimated annual deaths counts using these 10-year age categories for each NUTS3 region.

##### Mortality data for sensitivity analysis:

We recalculated the metrics (excess deaths counts, attributable fraction, excess mortality rates, loss in life expectancy, and years of life lost) with the NUTS3-specific 5-year age group weekly mortality data from Eurostat [7]. The temporal coverage of the weekly data was described in Supplement Table 2. We approximated daily deaths by distributing the weekly deaths evenly across its seven days for each NUTS3 regions in all countries across three age groups (65-84, 85+, and the overall 65+). These approximated daily deaths were used to estimate the health-related burden estimates (excess deaths counts, attributable fraction, and excess mortality rates) in sensitivity analyses (i) and (ii). The yearly mortality data were aggregated based on the weekly data for life burden estimates (loss in life expectancy, and years of life lost). In sensitivity analysis (i), we aggregated the NUTS3-specific yearly mortality data at 5-year age groups (65-69, 70-74, 75-79, 80-84, and 85+) for Greece, Italy, Portugal, and France, and aggregated at 10-year age groups (65-74, 75-84, 85+) for Spain, consistent with the groupings in the main analysis. In sensitivity analysis (ii), we summarized the annual deaths at 5-year age groups for all the countries for the life burden metrics. In the third sensitivity analysis, we estimated the nationwide impact by restricting the temporal coverage of the main analysis data sets (from national statistical offices) to the periods in Supplement Table 2 for the health-related burden estimates, while using the 5-year age group annual mortality data (the same as the one used in the sensitivity analysis (ii)) for life burden estimations.

**Supplement Table 2: Temporal coverage of 5-year age group weekly mortality data across NUTS3 regions in each country from Eurostat.**

| Country | Period |
|---|---|
| Greece | 2015–2023 |
| Portugal | 2011–2023 |
| Italy | 2011–2024 |
| Spain | 2004–2024 |

| | |
|---|---|
| France | 2013–2023 |

#### Statistical analysis

In this section we describe in details the statistical methods used in the study.

##### Statistical model

Let $Y_{dts}$ represent the number of all-cause deaths on day $d$, of year $t$, region $s$. Using a Poisson distribution with a log-link function, we modelled the relationship between temperature and mortality:

$$
\begin{aligned}
Y_{dts} &\sim \text{Poisson}(E[Y_{dts}]) \\
\log(E[Y_{dts}]) &= \log(P_{dts}) + \beta_0 + X_{dts} \cdot \boldsymbol{\beta}_{ts} + Z_{dts} \cdot \boldsymbol{\gamma} + \omega_d + \delta_t + b_s,
\end{aligned}
\tag{1}
$$

where $\beta_0$ is the intercept, representing the baseline log mortality risk; $X_{dts}$ is the region-year-specific bi-dimension basis matrix on daily mean temperature across lags from the distributed lag non-linear models (DLNM)[8], and the $\boldsymbol{\beta}_{ts}$ contains the coefficients on each of the column in the $X_{dts}$ matrix, measuring the spatio-temporally varying effect of non-optimal temperatures across lags. $Z_{dts}$ is a set of categorical confounders (including the national holiday and day of week), with their corresponding coefficients in $\boldsymbol{\gamma}$; The terms $\omega_d$, $\delta_t$, and $b_s$ were included to capture seasonality, long-term trends, and unmeasured spatial confounding. To model the non-linearity in the exposure-lag-response dimensions, we used natural cubic splines on both the temperature and lag dimensions for each NUTS3-year combination. On the temperature dimension, we followed previous studies[9,10] and placed three knots on the NUTS3-year-specific temperature observations (10th, 75th, and 90th percentiles), while on the lag dimension we accounted for a lag period of 21 days (lags 0-21) with two knots placed at the equally-spaced log-values. Hence, we had a 16-column basis matrix $X_{dts}$, with a 16-element coefficient vector for each of the NUTS3 region and year, $\boldsymbol{\beta}_{st} = \beta + \beta'_s + \beta^\star_t$, where $\beta$ is the overall vector of the coefficients of the basis matrix for fixed effect, and $\beta'_s$ and $\beta^\star_t$ allow for separable spatio-temporal variations.

##### Priors

We used the Besag, York, and Mollie (BYM2) prior to model the spatially varying random effects $b_s$ and $\beta'_s$[11]. The BYM2 model is a combination of an intrinsic conditional autoregressive (ICAR) prior and a zero-mean Gaussian prior. Let $\beta\prime = [\beta\prime_1, \beta\prime_2, \cdots, \beta\prime_{16}]$, then:

$$
\beta\prime_j = \sigma_{\beta\prime_j} \left( \sqrt{1 - \phi_{\beta\prime_j}} v_{j\star} + \sqrt{\phi_{\beta\prime_j}} u_{j\star} \right), \quad j = 1, 2, \cdots, 16
$$

where $v_{j\star}$ is a standardised unstructured Gaussian prior of $v_j$, and $u_{j\star}$ is a standardised version of Gaussian ICAR prior ($u_j$) with spatial structure with both variances equal to 1[12]. The adjacent matrix for $u_{j\star}$ was defined by the queen criterion of contiguity, hence areas sharing a common edge or a common vertex were identified as neighbours. The spatial mixing parameter $\phi_{\beta\prime_j}$ measures the proportion of marginal variance that can be explained by the structured spatial effect ($u_\star$)[11], and the hyperparameter $\sigma_{\beta\prime_j}$ is the standard deviation of a spatial field.

For the temporal variation of temperature effects across years, we specified a random walk 2 (RW2) process on each of the coefficients of the basis matrix ($j = 1, 2, \cdots, 16$) to account for the temporal correlation across years:

$$
{\beta^\star}_{j,t} | {\beta^\star}_{j,t-1}, {\beta^\star}_{j,t-2}, \sigma^2_{\beta^\star_j} \sim N(2{\beta^\star}_{j,t-1} - {\beta^\star}_{j,t-2}, \sigma^2_{\beta^\star_j})
$$

where $\sigma^2_{\beta^\star_j}$ is the variance of the process and ${\beta^\star}_{j,t-1}$, ${\beta^\star}_{j,t-2}$ are the random effects for the two years before year $t$. The prior $\omega_d$ was defined in similar fashion. For the long-term trend residual, we specified a zero-mean Gaussian process, $\delta_t \overset{\text{iid}}{\sim} N(0, \sigma^2_\delta)$, with $\sigma_\delta$ as the standard deviation.

##### Hyperpriors

We specified Penalised Complexity (PC) priors on all the hyperparameters for a concise model[12,13]. We specified vague priors for the fixed effect coefficients of the basis matrix $\beta \sim N(0, 1000)$. For the random effects across region, year, as well as the spatially and yearly varying coefficients on the basis matrix, we assumed that the probability of the standard deviation higher than 1 is 0.01 (very small), corresponding to the mortality risk higher than $\exp(2)$. For the mixing parameter of the spatial field $\beta'_s$ and $b_s$, we set $Pr(\phi_{\beta'_j} < 0.5) = 0.5$ and $Pr(\phi_b < 0.5) = 0.5$ due to the lack of prior knowledge on the roles of overdispersion and spatial autocorrelation.

#### Health impact assessment

Based on the estimated exposure-response functions (ERFs, the cumulative RR curves), we calculated the daily fraction of deaths attributable to temperature observation $x$ in region $s$ and year $t$ ($\mathrm{AF}_{ts}(x)$) as follows:

$$\mathrm{AF}_{ts}(x) = \frac{\mathrm{RR}_{ts}(x) - 1}{\mathrm{RR}_{ts}(x)}, \quad x \in x_{ts},$$

where $x_{ts}$ represents all the temperature observations within region $s$ year $t$. Then, we calculated the spatio-temporally varying total numbers of deaths attributable to heat (ECH), cold (ECC), and the overall net effect of non-optimal temperature exposure (ECN), the excess death rates attributable to heat (ERH), cold (ERC) and net temperature effect (ERN), as well as the attributable fraction due to heat (AFH), cold (AFC) and net temperature effect (AFN):

$$\mathrm{ECH}_{ts} = \sum_{x>=\mathrm{MMT}} \mathrm{AF}_{ts}(x)\,\mathrm{Y}_{ts}(x);$$

$$\mathrm{ECC}_{ts} = \sum_{x<\mathrm{MMT}} \mathrm{AF}_{ts}(x)\,\mathrm{Y}_{ts}(x);$$

$$\mathrm{ECN}_{ts} = \mathrm{ECH}_{ts} + \mathrm{ECC}_{ts};$$

$$\mathrm{ERH}_{ts} = \frac{\mathrm{ECH}_{ts}}{\mathrm{P}_{ts}}; \quad \mathrm{ERC}_{ts} = \frac{\mathrm{ECC}_{ts}}{\mathrm{P}_{ts}}; \quad \mathrm{ERN}_{ts} = \mathrm{ERH}_{ts} + \mathrm{ERC}_{ts};$$

$$\mathrm{AFH}_{ts} = \frac{\mathrm{ECH}_{ts}}{\mathrm{Y}_{ts}}; \quad \mathrm{AFC}_{ts} = \frac{\mathrm{ECC}_{ts}}{\mathrm{Y}_{ts}}; \quad \mathrm{AFN}_{ts} = \mathrm{AFH}_{ts} + \mathrm{AFC}_{ts}.$$

where $\mathrm{Y}_{ts}(x)$ represents the daily deaths in region $s$ year $t$, while $\mathrm{P}_{ts}$ and $\mathrm{Y}_{ts}$ are the population and total deaths counts for year $t$ region $s$, respectively.

We quantified the life burden attributable to non-optimal temperatures (heat/cold/net) using Loss in Life Expectancy (LLE) at a given age $e$. We first estimated the observed life expectancy (OLE) using standard life tables based on observed mortality rates in 5- or 10-year small age groups (Supplement 'Data description - Yearly mortality and population data by 5-/10-year age groups'). We then estimated counterfactual mortality rates, which is the difference between observed mortality rates and non-optimal-temperature-attributable excess mortality rates, to retrieve counterfactual life expectancy (CLE) using the life tables. We estimated LLE as the difference between counterfactual and observed life expectancy at age $e$. Thus, for NUTS3 region $s$, year $t$, age threshold $a$, and age $e$:

$$\mathrm{LLE}_{tse} = \mathrm{CLE}_{tse} - \mathrm{OLE}_{tse};$$

We also quantified the life burden attributable to non-optimal temperatures using Years of Life Lost (YLL) above an age threshold $a$. We calculated age-specific YLL as the product of excess deaths (EC) and counterfactual life expectancy (CLE) for each small age group $g$ above age $a$, in year $t$ and NUTS3 region $s$. Then, we summed these values across small age groups, divided by the corresponding population, and expressed the result per 100,000 population. Thus, for NUTS3 region $s$, year $t$, and age threshold $a$:

$$\mathrm{YLL}_{tsa} = \frac{\sum_g \left(\mathrm{EC}_{tsg} \cdot \mathrm{CLE}_{tsg}\right)}{\sum_g P_{tsg}} \times 100,000, \quad a <= \mathrm{Age} \in g$$

#### Results - sensitivity analysis

The results of excess mortality and attributable fraction are robust when using the daily data approximated from Eurostat weekly data (Supplement Table 8 and 9), compared with the results obtained with daily mortality data from national statistical offices (Supplement Table 10). As expected, the results of LLE at 65 were slightly higher when using the 10-year small age group in Spain (Supplement Table 8) due to the higher health burden among the older population.

### Supplement tables

**Supplement Table 3: Deaths and population by age group and country**

| | France | Greece | Italy | Portugal | Spain |
|---|---:|---:|---:|---:|---:|
| **Deaths** | | | | | |
| 65-84 | 229,320 | 55,085 | 278,865 | 47,508 | 173,412 |
| 85+ | 229,356 | 41,998 | 290,905 | 42,504 | 137,219 |
| Total (65+) | 458,676 | 97,083 | 569,770 | 90,013 | 310,631 |
| **Population** | | | | | |
| 65-84 | 9,864,617 | 1,909,387 | 11,420,188 | 1,842,671 | 6,902,889 |
| 85+ | 1,749,567 | 294,972 | 2,018,084 | 297,721 | 1,170,944 |
| Total (65+) | 11,614,184 | 2,204,359 | 13,438,272 | 2,140,392 | 8,073,833 |

**Supplement Table 4: Capital-region summary of heat-, cold- and non-optimal-temperature- (net) related annual average attributable fraction (AF, %), excess mortality rate (ER, per 10,000 population), excess deaths counts (EC) for the population aged 65+, loss in life expectancy (LLE, months) for people aged 65, and years of life lost (YLL, years per 100,000 population) for people aged 65+.**

| | AF (95% CrI) | ER (95% CrI) | EC (95% CrI) | LLE (95% CrI) | YLL (95% CrI) |
|---|---|---|---|---|---|
| **Heat** | | | | | |
| Paris (France) | 0.40% (0.26%, 0.55%) | 1 (1, 2) | 46 (30, 62) | 0.59 (0.42, 0.75) | 195.49 (138.79, 249.93) |
| Athens (Greece) | 2.38% (2.02%, 2.74%) | 11 (9, 12) | 546 (464, 626) | 2.78 (2.38, 3.20) | 1,108.06 (936.30, 1,281.40) |
| Rome (Italy) | 1.43% (1.28%, 1.56%) | 6 (5, 6) | 536 (483, 585) | 1.53 (1.38, 1.69) | 545.79 (487.36, 613.64) |
| Lisbon (Portugal) | 0.93% (0.74%, 1.11%) | 4 (3, 4) | 215 (173, 257) | 1.11 (0.89, 1.31) | 394.72 (308.14, 472.06) |
| Madrid (Spain) | 0.89% (0.74%, 1.04%) | 3 (2, 3) | 300 (253, 347) | 1.47 (1.25, 1.68) | 386.95 (317.03, 459.34) |
| **Cold** | | | | | |
| Paris (France) | 9.12% (8.06%, 10.10%) | 30 (27, 34) | 1,030 (910, 1,138) | 15.13 (13.30, 16.91) | 4,476.74 (3,938.72, 4,997.72) |
| Athens (Greece) | 9.38% (8.47%, 10.36%) | 42 (38, 46) | 2,129 (1,928, 2,343) | 12.02 (10.83, 13.31) | 4,761.69 (4,259.91, 5,262.44) |
| Rome (Italy) | 6.74% (5.90%, 7.57%) | 28 (24, 31) | 2,479 (2,173, 2,783) | 7.65 (6.69, 8.74) | 2,805.40 (2,389.91, 3,257.29) |
| Lisbon (Portugal) | 6.65% (4.88%, 8.27%) | 27 (19, 33) | 1,526 (1,117, 1,900) | 8.29 (6.19, 10.14) | 2,986.11 (2,163.44, 3,782.84) |
| Madrid (Spain) | 7.10% (6.21%, 8.01%) | 22 (19, 25) | 2,271 (1,987, 2,563) | 11.20 (9.62, 12.66) | 3,706.26 (3,234.79, 4,141.88) |
| **Net** | | | | | |
| Paris (France) | 9.54% (8.44%, 10.50%) | 32 (28, 35) | 1,077 (955, 1,185) | 15.86 (14.00, 17.65) | 4,709.41 (4,150.13, 5,232.64) |
| Athens (Greece) | 11.76% (10.89%, 12.78%) | 52 (48, 57) | 2,674 (2,481, 2,897) | 15.47 (14.13, 16.79) | 6,103.57 (5,556.21, 6,634.00) |
| Rome (Italy) | 8.17% (7.30%, 9.07%) | 34 (30, 37) | 3,015 (2,698, 3,343) | 9.48 (8.45, 10.65) | 3,448.26 (3,015.73, 3,934.34) |
| Lisbon (Portugal) | 7.58% (5.76%, 9.18%) | 30 (23, 37) | 1,739 (1,321, 2,114) | 9.58 (7.44, 11.53) | 3,441.25 (2,584.38, 4,265.64) |
| Madrid (Spain) | 7.98% (7.00%, 8.99%) | 25 (22, 28) | 2,568 (2,256, 2,888) | 12.88 (11.16, 14.50) | 4,148.28 (3,607.92, 4,651.86) |

**Supplement Table 5: Yearly summary of heat-related attributable fraction (AF, %), excess mortality rate (ER, per 10,000 population), excess deaths counts (EC) for the population aged 65+, loss in life expectancy (LLE, months) for people aged 65, and years of life lost (YLL, years per 100,000 population) for people aged 65+.**

| | AF (95% CrI) | ER (95% CrI) | EC (95% CrI) | LLE (95% CrI) | YLL (95% CrI) |
|---|---|---|---|---|---|
| **Heat** | | | | | |
| France (2004) | 0.09% (-0.07%, 0.25%) | 0 (0, 1) | 363 (-299, 1,010) | 0.11 (-0.06, 0.25) | 36.65 (-38.84, 105.62) |
| France (2005) | 0.76% (0.60%, 0.92%) | 3 (2, 4) | 3,191 (2,498, 3,872) | 0.81 (0.65, 0.98) | 314.49 (237.43, 386.06) |
| France (2006) | 0.67% (0.53%, 0.81%) | 3 (2, 3) | 2,738 (2,145, 3,300) | 0.68 (0.49, 0.83) | 265.68 (187.51, 332.45) |
| France (2007) | 0.02% (-0.08%, 0.12%) | 0 (0, 0) | 79 (-328, 504) | 0.06 (-0.03, 0.17) | 32.51 (-7.29, 80.07) |
| France (2008) | 0.08% (-0.02%, 0.18%) | 0 (0, 1) | 355 (-77, 763) | 0.09 (-0.01, 0.21) | 32.56 (-11.65, 85.70) |
| France (2009) | 0.31% (0.15%, 0.47%) | 1 (1, 2) | 1,334 (636, 1,999) | 0.33 (0.16, 0.48) | 132.72 (62.38, 197.82) |
| France (2010) | 0.04% (-0.10%, 0.18%) | 0 (0, 1) | 183 (-426, 763) | 0.06 (-0.08, 0.19) | 29.90 (-31.58, 85.98) |
| France (2011) | 0.12% (-0.01%, 0.26%) | 0 (0, 1) | 525 (-35, 1,113) | 0.09 (-0.05, 0.23) | 34.18 (-20.89, 95.28) |
| France (2012) | 0.09% (-0.04%, 0.23%) | 0 (0, 1) | 422 (-183, 1,033) | 0.12 (-0.03, 0.26) | 49.02 (-8.20, 110.86) |
| France (2013) | 0.46% (0.33%, 0.59%) | 2 (1, 2) | 2,066 (1,492, 2,688) | 0.47 (0.33, 0.62) | 180.65 (122.86, 241.32) |
| France (2014) | 0.19% (0.07%, 0.32%) | 1 (0, 1) | 853 (294, 1,422) | 0.20 (0.07, 0.33) | 87.00 (32.42, 141.87) |
| France (2015) | 0.49% (0.33%, 0.65%) | 2 (1, 3) | 2,361 (1,597, 3,131) | 0.54 (0.36, 0.72) | 203.40 (128.69, 272.95) |
| France (2016) | 0.09% (-0.10%, 0.27%) | 0 (0, 1) | 441 (-474, 1,324) | 0.14 (-0.06, 0.34) | 64.36 (-12.93, 142.61) |
| France (2017) | 0.19% (0.00%, 0.39%) | 1 (0, 2) | 957 (-16, 1,915) | 0.25 (0.02, 0.48) | 102.65 (13.04, 187.67) |
| France (2018) | 0.53% (0.39%, 0.65%) | 2 (2, 3) | 2,647 (1,959, 3,265) | 0.64 (0.47, 0.80) | 243.01 (180.89, 301.71) |
| France (2019) | 0.39% (0.21%, 0.55%) | 1 (1, 2) | 1,967 (1,073, 2,770) | 0.55 (0.37, 0.73) | 209.31 (139.42, 278.49) |
| France (2022) | 1.20% (1.08%, 1.32%) | 5 (4, 5) | 6,767 (6,088, 7,406) | 1.34 (1.18, 1.49) | 499.78 (433.39, 564.08) |
| France (2023) | 0.45% (0.33%, 0.58%) | 2 (1, 2) | 2,398 (1,730, 3,101) | 0.57 (0.40, 0.73) | 206.77 (143.78, 271.82) |
| Greece (2004) | 1.26% (0.84%, 1.65%) | 5 (4, 7) | 1,083 (725, 1,419) | 1.74 (1.17, 2.27) | 608.17 (378.97, 833.30) |
| Greece (2005) | 1.48% (1.12%, 1.82%) | 6 (5, 8) | 1,275 (966, 1,575) | 1.95 (1.51, 2.37) | 697.44 (504.41, 872.43) |
| Greece (2006) | 1.39% (0.98%, 1.84%) | 6 (4, 8) | 1,213 (856, 1,599) | 1.87 (1.35, 2.38) | 682.46 (459.85, 896.23) |
| Greece (2007) | 3.33% (2.90%, 3.78%) | 15 (13, 17) | 3,016 (2,626, 3,429) | 4.38 (3.79, 4.95) | 1,671.62 (1,434.33, 1,915.35) |
| Greece (2008) | 1.84% (1.32%, 2.34%) | 8 (6, 10) | 1,638 (1,176, 2,086) | 2.33 (1.64, 3.01) | 892.67 (604.09, 1,183.98) |
| Greece (2009) | 0.82% (0.39%, 1.22%) | 3 (2, 5) | 728 (347, 1,093) | 1.08 (0.62, 1.55) | 361.42 (166.25, 560.72) |
| Greece (2010) | 3.09% (2.63%, 3.47%) | 13 (11, 15) | 2,790 (2,376, 3,133) | 3.48 (2.98, 3.97) | 1,304.02 (1,098.37, 1,514.33) |
| Greece (2011) | 1.46% (1.04%, 1.92%) | 6 (4, 8) | 1,355 (959, 1,777) | 1.84 (1.30, 2.41) | 724.62 (496.90, 963.99) |
| Greece (2012) | 3.26% (2.76%, 3.71%) | 15 (12, 17) | 3,196 (2,700, 3,638) | 3.58 (3.05, 4.16) | 1,425.22 (1,194.27, 1,681.90) |
| Greece (2013) | 1.73% (1.26%, 2.16%) | 7 (5, 9) | 1,615 (1,180, 2,021) | 1.86 (1.34, 2.40) | 750.25 (526.93, 974.08) |
| Greece (2014) | 1.28% (0.85%, 1.70%) | 5 (4, 7) | 1,224 (813, 1,632) | 1.31 (0.87, 1.75) | 543.53 (358.66, 724.09) |
| Greece (2015) | 1.98% (1.61%, 2.33%) | 9 (7, 10) | 2,032 (1,653, 2,393) | 1.88 (1.50, 2.30) | 778.63 (601.05, 956.83) |
| Greece (2016) | 1.68% (1.22%, 2.13%) | 7 (5, 9) | 1,683 (1,225, 2,135) | 1.65 (1.11, 2.13) | 626.20 (398.15, 830.12) |
| Greece (2017) | 2.38% (1.94%, 2.78%) | 11 (9, 13) | 2,512 (2,050, 2,936) | 2.41 (2.02, 2.80) | 996.58 (830.45, 1,180.88) |
| Greece (2018) | 1.37% (0.91%, 1.82%) | 6 (4, 8) | 1,396 (921, 1,854) | 1.07 (0.66, 1.53) | 387.49 (211.10, 582.87) |
| Greece (2019) | 1.62% (1.16%, 2.10%) | 7 (5, 9) | 1,722 (1,232, 2,229) | 1.55 (1.10, 1.98) | 658.10 (460.40, 843.39) |
| Greece (2022) | 3.90% (3.48%, 4.32%) | 20 (18, 22) | 4,754 (4,243, 5,268) | 3.43 (3.08, 3.81) | 1,613.44 (1,439.30, 1,797.06) |
| Greece (2023) | 3.39% (2.98%, 3.76%) | 16 (14, 17) | 3,746 (3,299, 4,152) | 3.08 (2.73, 3.45) | 1,319.91 (1,160.93, 1,493.27) |
| Italy (2011) | 1.04% (0.90%, 1.17%) | 4 (4, 5) | 5,505 (4,755, 6,203) | 1.06 (0.90, 1.21) | 415.43 (345.08, 481.95) |
| Italy (2012) | 1.47% (1.30%, 1.62%) | 6 (6, 7) | 8,043 (7,097, 8,849) | 1.54 (1.35, 1.72) | 606.65 (526.46, 685.13) |
| Italy (2013) | 1.24% (1.12%, 1.36%) | 5 (5, 6) | 6,650 (6,017, 7,264) | 1.25 (1.11, 1.37) | 475.24 (416.11, 526.57) |
| Italy (2014) | 0.30% (0.15%, 0.42%) | 1 (1, 2) | 1,596 (820, 2,279) | 0.36 (0.21, 0.50) | 138.11 (77.80, 191.83) |
| Italy (2015) | 2.27% (2.15%, 2.40%) | 10 (9, 11) | 13,221 (12,502, 13,969) | 2.20 (2.06, 2.33) | 889.48 (829.93, 944.71) |
| Italy (2016) | 0.74% (0.57%, 0.92%) | 3 (2, 4) | 4,111 (3,163, 5,133) | 0.81 (0.63, 0.99) | 317.89 (243.29, 391.95) |
| Italy (2017) | 1.91% (1.78%, 2.06%) | 8 (8, 9) | 11,232 (10,445, 12,083) | 1.91 (1.75, 2.06) | 766.79 (697.98, 833.74) |
| Italy (2018) | 1.07% (0.96%, 1.19%) | 4 (4, 5) | 6,108 (5,471, 6,797) | 1.12 (0.99, 1.24) | 439.10 (381.09, 489.23) |
| Italy (2019) | 1.14% (0.97%, 1.30%) | 5 (4, 5) | 6,574 (5,579, 7,497) | 1.22 (1.02, 1.43) | 470.70 (389.38, 555.37) |
| Italy (2022) | 3.20% (3.05%, 3.33%) | 15 (14, 15) | 20,514 (19,604, 21,367) | 3.14 (2.98, 3.28) | 1,313.35 (1,246.07, 1,377.16) |
| Italy (2023) | 1.98% (1.86%, 2.10%) | 8 (8, 9) | 11,727 (11,022, 12,456) | 2.05 (1.91, 2.19) | 789.63 (730.90, 847.86) |
| Italy (2024) | 2.02% (1.87%, 2.16%) | 8 (8, 9) | 11,732 (10,900, 12,567) | 2.20 (2.01, 2.38) | 807.93 (730.97, 877.91) |
| Portugal (2011) | 0.96% (0.41%, 1.46%) | 4 (2, 6) | 777 (335, 1,186) | 0.87 (0.13, 1.57) | 307.08 (-36.72, 631.18) |
| Portugal (2012) | 0.70% (0.20%, 1.16%) | 3 (1, 5) | 603 (170, 1,000) | 0.89 (0.32, 1.42) | 372.33 (118.27, 630.40) |
| Portugal (2013) | 2.54% (2.09%, 3.00%) | 11 (9, 13) | 2,171 (1,782, 2,558) | 3.09 (2.55, 3.62) | 1,324.81 (1,081.26, 1,566.15) |
| Portugal (2014) | 0.89% (0.40%, 1.37%) | 4 (2, 6) | 752 (340, 1,154) | 1.28 (0.65, 1.86) | 564.70 (297.89, 815.64) |
| Portugal (2015) | 0.80% (0.33%, 1.19%) | 3 (1, 5) | 707 (295, 1,052) | 1.09 (0.57, 1.63) | 485.37 (253.37, 722.67) |
| Portugal (2016) | 1.94% (1.55%, 2.36%) | 8 (7, 10) | 1,750 (1,394, 2,127) | 2.19 (1.64, 2.68) | 916.50 (674.81, 1,136.80) |
| Portugal (2017) | 1.76% (1.34%, 2.19%) | 7 (6, 9) | 1,572 (1,198, 1,964) | 2.25 (1.58, 2.87) | 895.29 (602.08, 1,178.15) |
| Portugal (2018) | 0.43% (-0.02%, 0.89%) | 2 (0, 4) | 395 (-15, 820) | 0.41 (-0.15, 0.96) | 138.03 (-107.40, 386.13) |
| Portugal (2019) | 0.50% (0.08%, 0.89%) | 2 (0, 4) | 458 (75, 817) | 0.69 (0.18, 1.20) | 272.87 (58.50, 490.06) |
| Portugal (2022) | 1.28% (0.79%, 1.78%) | 6 (3, 8) | 1,318 (813, 1,837) | 1.69 (1.09, 2.29) | 738.95 (479.67, 997.33) |
| Portugal (2023) | 1.68% (1.22%, 2.11%) | 7 (5, 8) | 1,652 (1,200, 2,071) | 1.84 (1.20, 2.38) | 715.71 (454.81, 955.16) |
| Spain (2004) | 1.29% (1.02%, 1.54%) | 5 (4, 6) | 3,568 (2,818, 4,271) | 1.40 (1.02, 1.75) | 578.62 (436.69, 711.17) |
| Spain (2005) | 1.15% (0.92%, 1.38%) | 5 (4, 6) | 3,354 (2,674, 4,005) | 1.50 (1.21, 1.82) | 594.29 (463.92, 730.10) |
| Spain (2006) | 1.93% (1.67%, 2.16%) | 8 (6, 8) | 5,361 (4,632, 5,997) | 2.86 (2.52, 3.22) | 907.62 (770.57, 1,039.72) |
| Spain (2007) | 0.71% (0.54%, 0.89%) | 3 (2, 4) | 2,054 (1,552, 2,584) | 0.96 (0.70, 1.23) | 351.03 (246.65, 451.30) |
| Spain (2008) | 1.13% (0.93%, 1.31%) | 4 (4, 5) | 3,265 (2,701, 3,804) | 1.74 (1.46, 2.01) | 614.97 (506.39, 721.20) |
| Spain (2009) | 1.00% (0.75%, 1.23%) | 4 (3, 5) | 2,904 (2,186, 3,559) | 1.70 (1.33, 2.05) | 519.49 (370.68, 649.07) |
| Spain (2010) | 1.03% (0.81%, 1.24%) | 4 (3, 5) | 2,971 (2,329, 3,584) | 1.74 (1.41, 2.06) | 552.50 (433.92, 681.05) |
| Spain (2011) | 1.16% (0.95%, 1.41%) | 4 (4, 5) | 3,424 (2,786, 4,140) | 1.65 (1.31, 1.98) | 541.41 (420.36, 659.54) |

| | | | | | |
|---|---|---|---|---|---|
| Spain (2012) | 0.90% (0.65%, 1.16%) | 4 (3, 5) | 2,778 (1,999, 3,585) | 1.21 (0.83, 1.58) | 403.68 (263.90, 542.46) |
| Spain (2013) | 1.14% (0.90%, 1.35%) | 4 (3, 5) | 3,389 (2,682, 4,027) | 1.88 (1.52, 2.20) | 598.20 (469.67, 723.49) |
| Spain (2014) | 0.89% (0.65%, 1.11%) | 3 (2, 4) | 2,704 (1,970, 3,368) | 1.46 (1.13, 1.79) | 464.44 (344.03, 593.33) |
| Spain (2015) | 2.03% (1.81%, 2.24%) | 8 (7, 9) | 6,723 (6,001, 7,410) | 2.86 (2.52, 3.16) | 1,057.25 (935.83, 1,180.57) |
| Spain (2016) | 1.29% (1.08%, 1.52%) | 5 (4, 6) | 4,142 (3,468, 4,869) | 2.20 (1.86, 2.53) | 745.55 (615.65, 867.23) |
| Spain (2017) | 1.51% (1.27%, 1.74%) | 6 (5, 7) | 5,053 (4,247, 5,820) | 2.40 (2.07, 2.73) | 851.75 (720.12, 976.21) |
| Spain (2018) | 1.13% (0.89%, 1.35%) | 4 (3, 5) | 3,801 (2,976, 4,516) | 1.55 (1.25, 1.84) | 555.93 (439.34, 671.61) |
| Spain (2019) | 1.01% (0.79%, 1.22%) | 4 (3, 5) | 3,322 (2,583, 4,000) | 1.76 (1.39, 2.09) | 593.42 (458.36, 718.39) |
| Spain (2022) | 3.92% (3.67%, 4.15%) | 15 (14, 16) | 14,193 (13,281, 15,035) | 5.75 (5.40, 6.11) | 2,132.85 (1,993.65, 2,277.51) |
| Spain (2023) | 1.60% (1.36%, 1.85%) | 6 (5, 7) | 5,448 (4,629, 6,282) | 2.49 (2.14, 2.84) | 878.34 (741.96, 1,001.95) |
| Spain (2024) | 1.42% (1.21%, 1.62%) | 5 (4, 6) | 4,835 (4,137, 5,515) | 2.30 (2.01, 2.62) | 772.45 (668.66, 885.69) |

**Supplement Table 6: Yearly summary of cold-related attributable fraction (AF, %), excess mortality rate (ER, per 10,000 population), excess deaths counts (EC) for the population aged 65+, loss in life expectancy (LLE, months) for people aged 65, and years of life lost (YLL, years per 100,000 population) for people aged 65+.**

| | AF (95% CrI) | ER (95% CrI) | EC (95% CrI) | LLE (95% CrI) | YLL (95% CrI) |
|---|---|---|---|---|---|
| **Cold** | | | | | |
| France (2004) | 8.44% (7.29%, 9.64%) | 34 (29, 39) | 33,930 (29,323, 38,771) | 10.06 (8.59, 11.53) | 3,668.67 (3,094.33, 4,274.91) |
| France (2005) | 14.63% (13.52%, 15.71%) | 61 (56, 65) | 61,350 (56,679, 65,874) | 18.18 (16.81, 19.57) | 6,854.37 (6,272.44, 7,444.59) |
| France (2006) | 5.47% (4.32%, 6.61%) | 22 (17, 26) | 22,286 (17,629, 26,949) | 6.69 (5.39, 8.14) | 2,587.58 (2,065.83, 3,141.88) |
| France (2007) | 6.74% (5.26%, 8.44%) | 27 (21, 34) | 27,771 (21,691, 34,783) | 8.81 (6.68, 11.13) | 3,258.62 (2,465.30, 4,109.48) |
| France (2008) | 7.63% (6.55%, 8.73%) | 31 (27, 36) | 32,233 (27,678, 36,898) | 9.69 (8.06, 11.28) | 3,505.39 (2,893.29, 4,078.26) |
| France (2009) | 10.85% (9.79%, 11.80%) | 44 (40, 48) | 46,325 (41,787, 50,367) | 13.70 (12.40, 15.03) | 5,034.10 (4,470.38, 5,545.75) |
| France (2010) | 7.12% (6.06%, 8.21%) | 29 (25, 33) | 30,652 (26,077, 35,328) | 9.33 (7.83, 10.67) | 3,474.40 (2,882.30, 3,995.10) |
| France (2011) | 8.12% (6.92%, 9.28%) | 32 (27, 37) | 34,638 (29,520, 39,599) | 10.19 (8.68, 11.71) | 3,694.09 (3,118.81, 4,284.79) |
| France (2012) | 11.15% (10.13%, 12.13%) | 45 (41, 49) | 50,448 (45,839, 54,914) | 14.40 (12.88, 15.74) | 5,247.39 (4,614.73, 5,775.92) |
| France (2013) | 12.35% (11.32%, 13.35%) | 49 (45, 53) | 56,096 (51,390, 60,617) | 15.97 (14.44, 17.48) | 5,734.57 (5,162.14, 6,303.14) |
| France (2014) | 6.79% (5.72%, 7.92%) | 26 (22, 30) | 30,326 (25,529, 35,363) | 9.51 (7.93, 11.12) | 3,316.69 (2,767.94, 3,874.20) |
| France (2015) | 9.61% (8.51%, 10.68%) | 38 (34, 42) | 46,145 (40,875, 51,299) | 11.75 (10.22, 13.07) | 4,297.66 (3,707.00, 4,795.13) |
| France (2016) | 8.66% (7.53%, 9.69%) | 33 (29, 37) | 41,711 (36,294, 46,705) | 11.37 (9.96, 12.75) | 4,063.54 (3,513.01, 4,574.68) |
| France (2017) | 9.30% (8.19%, 10.30%) | 36 (32, 40) | 46,087 (40,613, 51,023) | 11.62 (10.17, 12.92) | 4,111.09 (3,588.08, 4,610.86) |
| France (2018) | 8.36% (7.47%, 9.26%) | 32 (29, 35) | 41,731 (37,332, 46,250) | 10.55 (9.38, 11.68) | 3,679.55 (3,246.18, 4,077.82) |
| France (2019) | 8.03% (7.10%, 8.99%) | 30 (27, 34) | 40,510 (35,799, 45,346) | 10.69 (9.42, 11.98) | 3,738.16 (3,297.36, 4,218.00) |
| France (2022) | 11.43% (10.72%, 12.09%) | 46 (43, 49) | 64,244 (60,248, 67,929) | 14.10 (13.11, 15.01) | 5,158.15 (4,789.68, 5,517.45) |
| France (2023) | 10.49% (9.72%, 11.27%) | 40 (37, 43) | 55,765 (51,693, 59,940) | 13.71 (12.55, 14.88) | 4,649.37 (4,246.94, 5,080.88) |
| Greece (2004) | 10.04% (8.43%, 11.54%) | 43 (37, 50) | 8,653 (7,262, 9,946) | 16.49 (13.70, 19.56) | 5,892.90 (4,804.22, 6,948.04) |
| Greece (2005) | 10.28% (8.79%, 11.73%) | 44 (38, 50) | 8,888 (7,598, 10,142) | 16.34 (13.93, 18.79) | 5,932.88 (4,976.28, 6,888.39) |
| Greece (2006) | 8.22% (6.78%, 9.74%) | 35 (29, 42) | 7,155 (5,900, 8,478) | 12.72 (10.41, 14.97) | 4,641.36 (3,773.10, 5,524.80) |
| Greece (2007) | 9.14% (7.75%, 10.52%) | 40 (34, 46) | 8,284 (7,031, 9,538) | 12.44 (10.33, 14.64) | 4,673.48 (3,815.48, 5,516.81) |
| Greece (2008) | 6.57% (5.07%, 8.05%) | 28 (22, 35) | 5,858 (4,522, 7,172) | 9.52 (7.33, 11.77) | 3,525.49 (2,631.53, 4,418.47) |
| Greece (2009) | 7.79% (6.40%, 9.13%) | 33 (27, 39) | 6,957 (5,711, 8,152) | 11.26 (9.33, 13.37) | 4,089.64 (3,294.30, 4,875.19) |
| Greece (2010) | 6.89% (5.55%, 8.25%) | 29 (24, 35) | 6,223 (5,016, 7,454) | 9.05 (7.10, 10.95) | 3,347.99 (2,569.29, 4,100.25) |
| Greece (2011) | 8.76% (7.37%, 10.11%) | 37 (32, 43) | 8,108 (6,820, 9,357) | 11.43 (9.57, 13.33) | 4,483.51 (3,706.99, 5,235.88) |
| Greece (2012) | 12.73% (11.65%, 13.79%) | 57 (52, 62) | 12,469 (11,413, 13,509) | 16.42 (14.97, 17.86) | 6,549.04 (5,939.25, 7,130.98) |
| Greece (2013) | 8.83% (7.64%, 10.15%) | 37 (32, 43) | 8,262 (7,142, 9,499) | 11.25 (9.62, 12.83) | 4,297.99 (3,618.60, 4,904.50) |
| Greece (2014) | 8.70% (7.39%, 10.10%) | 37 (31, 43) | 8,335 (7,075, 9,674) | 10.76 (8.99, 12.58) | 4,139.03 (3,442.58, 4,847.73) |
| Greece (2015) | 12.22% (10.89%, 13.50%) | 55 (49, 61) | 12,547 (11,182, 13,868) | 13.84 (12.33, 15.30) | 5,639.59 (4,968.08, 6,266.18) |
| Greece (2016) | 9.36% (8.05%, 10.74%) | 41 (35, 47) | 9,366 (8,057, 10,743) | 10.25 (8.73, 11.87) | 4,019.22 (3,368.15, 4,702.83) |
| Greece (2017) | 12.06% (10.75%, 13.26%) | 55 (49, 60) | 12,734 (11,356, 13,998) | 13.24 (11.84, 14.81) | 5,351.83 (4,772.53, 6,019.14) |
| Greece (2018) | 8.03% (6.84%, 9.23%) | 35 (30, 40) | 8,165 (6,952, 9,378) | 8.44 (7.17, 9.71) | 3,278.85 (2,745.31, 3,818.48) |
| Greece (2019) | 8.63% (7.30%, 9.82%) | 39 (33, 44) | 9,161 (7,743, 10,419) | 9.23 (7.99, 10.51) | 3,758.04 (3,207.22, 4,268.39) |
| Greece (2022) | 12.78% (11.72%, 13.97%) | 65 (60, 71) | 15,592 (14,303, 17,041) | 12.43 (11.39, 13.50) | 5,756.96 (5,265.16, 6,266.50) |
| Greece (2023) | 10.36% (9.18%, 11.50%) | 47 (42, 53) | 11,450 (10,148, 12,712) | 10.78 (9.50, 11.98) | 4,451.90 (3,900.05, 4,963.19) |
| Italy (2011) | 8.37% (7.40%, 9.37%) | 36 (32, 40) | 44,416 (39,238, 49,692) | 9.02 (7.84, 10.25) | 3,515.02 (3,014.59, 4,014.77) |
| Italy (2012) | 8.71% (7.88%, 9.64%) | 38 (34, 42) | 47,691 (43,179, 52,777) | 9.41 (8.37, 10.53) | 3,670.98 (3,221.72, 4,146.09) |
| Italy (2013) | 9.63% (8.67%, 10.57%) | 40 (36, 44) | 51,622 (46,453, 56,654) | 10.57 (9.49, 11.74) | 3,967.42 (3,524.27, 4,452.49) |
| Italy (2014) | 7.44% (6.43%, 8.38%) | 31 (26, 34) | 39,914 (34,495, 44,981) | 8.53 (7.28, 9.68) | 3,084.26 (2,563.10, 3,531.06) |
| Italy (2015) | 11.11% (10.29%, 11.97%) | 49 (45, 53) | 64,668 (59,867, 69,632) | 11.89 (10.86, 12.97) | 4,704.06 (4,267.25, 5,163.92) |
| Italy (2016) | 8.47% (7.54%, 9.45%) | 35 (31, 39) | 47,112 (41,925, 52,559) | 9.63 (8.44, 10.85) | 3,643.55 (3,168.21, 4,117.59) |
| Italy (2017) | 12.02% (11.26%, 12.73%) | 52 (49, 55) | 70,649 (66,172, 74,839) | 13.11 (12.14, 14.04) | 5,116.06 (4,737.57, 5,501.40) |
| Italy (2018) | 8.82% (8.02%, 9.64%) | 37 (34, 40) | 50,261 (45,671, 54,938) | 9.84 (8.82, 10.91) | 3,712.99 (3,320.87, 4,151.68) |
| Italy (2019) | 8.32% (7.42%, 9.22%) | 35 (31, 38) | 47,848 (42,659, 53,021) | 9.19 (8.20, 10.23) | 3,452.43 (3,051.90, 3,868.22) |
| Italy (2022) | 9.58% (8.95%, 10.21%) | 44 (41, 46) | 61,461 (57,455, 65,509) | 9.67 (8.99, 10.38) | 4,031.89 (3,731.57, 4,348.06) |
| Italy (2023) | 10.87% (10.14%, 11.61%) | 45 (42, 48) | 64,366 (60,027, 68,740) | 12.28 (11.38, 13.25) | 4,587.98 (4,232.57, 4,957.11) |
| Italy (2024) | 4.93% (4.07%, 5.78%) | 20 (16, 23) | 28,667 (23,674, 33,633) | 5.18 (4.05, 6.18) | 1,872.75 (1,429.82, 2,266.56) |
| Portugal (2011) | 6.61% (5.04%, 7.95%) | 27 (21, 33) | 5,358 (4,088, 6,446) | 7.40 (5.71, 9.14) | 2,879.95 (2,213.00, 3,518.35) |
| Portugal (2012) | 9.57% (7.50%, 11.30%) | 42 (33, 50) | 8,262 (6,476, 9,749) | 11.77 (9.58, 13.97) | 4,669.99 (3,750.51, 5,561.86) |
| Portugal (2013) | 7.55% (5.82%, 9.29%) | 32 (25, 40) | 6,439 (4,969, 7,929) | 9.24 (7.27, 11.20) | 3,704.03 (2,897.52, 4,542.80) |
| Portugal (2014) | 4.18% (2.48%, 5.89%) | 17 (10, 24) | 3,518 (2,090, 4,960) | 5.45 (3.68, 7.50) | 2,190.19 (1,486.39, 2,910.85) |
| Portugal (2015) | 7.11% (5.61%, 8.76%) | 30 (24, 37) | 6,278 (4,948, 7,728) | 8.58 (6.86, 10.46) | 3,442.69 (2,718.30, 4,182.11) |
| Portugal (2016) | 6.40% (4.84%, 8.15%) | 27 (21, 35) | 5,765 (4,360, 7,343) | 7.26 (5.45, 9.20) | 2,982.41 (2,229.43, 3,733.49) |
| Portugal (2017) | 7.99% (6.59%, 9.45%) | 33 (27, 39) | 7,152 (5,896, 8,460) | 9.80 (8.16, 11.43) | 3,780.11 (3,142.08, 4,355.86) |
| Portugal (2018) | 6.89% (5.36%, 8.47%) | 29 (23, 36) | 6,385 (4,961, 7,847) | 7.08 (5.29, 8.94) | 2,656.86 (1,920.88, 3,402.06) |
| Portugal (2019) | 6.89% (4.96%, 8.69%) | 28 (20, 36) | 6,325 (4,551, 7,976) | 7.74 (5.66, 9.75) | 2,838.06 (2,075.75, 3,560.32) |
| Portugal (2022) | 2.11% (0.66%, 3.46%) | 9 (3, 15) | 2,177 (676, 3,559) | 1.29 (-0.25, 2.71) | 462.25 (-176.82, 1,057.06) |
| Portugal (2023) | 5.53% (4.21%, 6.90%) | 22 (17, 28) | 5,423 (4,125, 6,764) | 5.67 (4.22, 7.13) | 2,132.18 (1,593.17, 2,691.95) |
| Spain (2004) | 5.30% (4.63%, 5.93%) | 21 (19, 24) | 14,711 (12,853, 16,449) | 6.21 (5.27, 7.14) | 2,443.03 (2,058.59, 2,830.92) |
| Spain (2005) | 11.65% (11.01%, 12.24%) | 48 (46, 51) | 33,899 (32,034, 35,625) | 15.61 (14.70, 16.59) | 5,942.75 (5,527.76, 6,345.81) |
| Spain (2006) | 3.60% (2.97%, 4.23%) | 14 (12, 16) | 9,964 (8,216, 11,717) | 4.29 (3.45, 5.11) | 1,690.17 (1,344.52, 2,037.71) |
| Spain (2007) | 5.80% (5.15%, 6.53%) | 23 (21, 26) | 16,779 (14,912, 18,890) | 7.68 (6.64, 8.76) | 2,935.50 (2,514.16, 3,373.85) |
| Spain (2008) | 5.57% (4.83%, 6.29%) | 22 (19, 25) | 16,147 (14,023, 18,247) | 6.98 (5.86, 8.15) | 2,790.76 (2,337.33, 3,267.12) |
| Spain (2009) | 4.75% (4.14%, 5.45%) | 18 (16, 21) | 13,791 (12,038, 15,845) | 5.68 (4.72, 6.62) | 2,163.36 (1,748.69, 2,538.68) |
| Spain (2010) | 4.16% (3.43%, 4.93%) | 16 (13, 19) | 12,035 (9,924, 14,260) | 4.82 (3.77, 5.92) | 1,821.52 (1,408.27, 2,288.21) |
| Spain (2011) | 3.81% (3.17%, 4.41%) | 14 (12, 17) | 11,224 (9,323, 12,981) | 4.44 (3.57, 5.35) | 1,729.91 (1,392.42, 2,098.31) |

| | | | | | |
|---|---|---|---|---|---|
| Spain (2012) | 8.41% (7.84%, 9.04%) | 33 (31, 35) | 25,977 (24,222, 27,919) | 11.44 (10.48, 12.47) | 4,060.06 (3,687.08, 4,433.22) |
| Spain (2013) | 5.22% (4.54%, 5.85%) | 19 (17, 22) | 15,570 (13,542, 17,441) | 6.45 (5.42, 7.40) | 2,311.15 (1,931.15, 2,688.05) |
| Spain (2014) | 3.94% (3.29%, 4.58%) | 15 (12, 17) | 11,961 (9,968, 13,887) | 4.75 (3.72, 5.65) | 1,761.84 (1,387.15, 2,111.72) |
| Spain (2015) | 8.32% (7.69%, 8.91%) | 33 (31, 36) | 27,543 (25,468, 29,500) | 10.29 (9.46, 11.16) | 3,831.42 (3,493.34, 4,179.42) |
| Spain (2016) | 4.22% (3.54%, 4.88%) | 16 (13, 19) | 13,531 (11,340, 15,643) | 4.52 (3.45, 5.48) | 1,827.98 (1,449.65, 2,207.21) |
| Spain (2017) | 7.40% (6.76%, 7.98%) | 29 (26, 31) | 24,690 (22,566, 26,636) | 9.17 (8.34, 10.06) | 3,405.71 (3,076.57, 3,738.88) |
| Spain (2018) | 7.72% (7.11%, 8.30%) | 30 (28, 32) | 25,889 (23,840, 27,818) | 9.43 (8.47, 10.35) | 3,581.65 (3,209.28, 3,930.59) |
| Spain (2019) | 5.50% (4.87%, 6.13%) | 21 (18, 23) | 18,066 (15,993, 20,114) | 6.32 (5.39, 7.26) | 2,325.28 (1,973.15, 2,676.70) |
| Spain (2022) | 2.39% (1.84%, 2.90%) | 9 (7, 11) | 8,647 (6,667, 10,521) | 1.97 (1.28, 2.63) | 862.26 (577.83, 1,131.58) |
| Spain (2023) | 6.38% (5.88%, 6.84%) | 23 (21, 25) | 21,714 (20,001, 23,257) | 7.64 (6.88, 8.32) | 2,719.39 (2,457.79, 2,975.86) |
| Spain (2024) | 3.46% (2.87%, 4.09%) | 12 (10, 15) | 11,803 (9,801, 13,948) | 3.01 (2.17, 3.79) | 974.74 (655.01, 1,265.83) |

**Supplement Table 7: Yearly summary of net-temperature-related attributable fraction (AF, %), excess mortality rate (ER, per 10,000 population), excess deaths counts (EC) for the population aged 65+, loss in life expectancy (LLE, months) for people aged 65, and years of life lost (YLL, years per 100,000 population) for people aged 65+.**

| | AF (95% CrI) | ER (95% CrI) | EC (95% CrI) | LLE (95% CrI) | YLL (95% CrI) |
|---|---|---|---|---|---|
| **Net** | | | | | |
| France (2004) | 8.51% (7.32%, 9.81%) | 34 (29, 39) | 34,225 (29,446, 39,445) | 10.19 (8.63, 11.77) | 3,710.57 (3,072.55, 4,363.43) |
| France (2005) | 15.39% (14.17%, 16.56%) | 64 (59, 69) | 64,524 (59,415, 69,435) | 19.34 (17.85, 20.87) | 7,282.86 (6,658.66, 7,955.45) |
| France (2006) | 6.13% (4.91%, 7.39%) | 25 (20, 30) | 24,984 (20,004, 30,129) | 7.45 (6.02, 9.00) | 2,880.27 (2,288.61, 3,463.39) |
| France (2007) | 6.77% (5.33%, 8.39%) | 27 (21, 34) | 27,901 (21,978, 34,575) | 8.91 (6.79, 11.14) | 3,306.05 (2,521.98, 4,113.87) |
| France (2008) | 7.71% (6.68%, 8.83%) | 31 (27, 36) | 32,582 (28,201, 37,298) | 9.80 (8.20, 11.36) | 3,550.23 (2,960.07, 4,114.40) |
| France (2009) | 11.16% (10.02%, 12.17%) | 45 (41, 50) | 47,640 (42,787, 51,965) | 14.12 (12.70, 15.51) | 5,193.51 (4,602.52, 5,754.91) |
| France (2010) | 7.17% (6.07%, 8.27%) | 29 (25, 34) | 30,882 (26,127, 35,587) | 9.40 (7.79, 10.85) | 3,508.98 (2,866.24, 4,065.35) |
| France (2011) | 8.24% (6.99%, 9.46%) | 32 (28, 37) | 35,136 (29,800, 40,336) | 10.31 (8.79, 11.86) | 3,733.95 (3,142.47, 4,332.64) |
| France (2012) | 11.25% (10.18%, 12.26%) | 46 (41, 50) | 50,889 (46,070, 55,480) | 14.54 (12.91, 16.01) | 5,311.51 (4,649.27, 5,867.34) |
| France (2013) | 12.80% (11.71%, 13.89%) | 51 (46, 55) | 58,123 (53,185, 63,065) | 16.56 (14.91, 18.20) | 5,960.44 (5,333.54, 6,577.76) |
| France (2014) | 6.99% (5.89%, 8.14%) | 26 (22, 31) | 31,185 (26,278, 36,351) | 9.72 (8.23, 11.35) | 3,411.77 (2,861.09, 4,000.95) |
| France (2015) | 10.10% (8.88%, 11.24%) | 40 (35, 44) | 48,537 (42,670, 53,977) | 12.40 (10.75, 13.83) | 4,536.69 (3,892.41, 5,089.51) |
| France (2016) | 8.75% (7.50%, 9.89%) | 34 (29, 38) | 42,153 (36,142, 47,646) | 11.52 (9.93, 13.07) | 4,131.55 (3,516.05, 4,700.90) |
| France (2017) | 9.49% (8.26%, 10.60%) | 37 (32, 41) | 47,056 (40,929, 52,521) | 11.89 (10.31, 13.39) | 4,226.72 (3,637.66, 4,788.13) |
| France (2018) | 8.89% (7.94%, 9.86%) | 34 (30, 38) | 44,399 (39,641, 49,257) | 11.29 (10.05, 12.54) | 3,951.22 (3,497.63, 4,392.77) |
| France (2019) | 8.42% (7.39%, 9.50%) | 32 (28, 36) | 42,488 (37,265, 47,916) | 11.32 (9.91, 12.75) | 3,979.29 (3,504.04, 4,489.59) |
| France (2022) | 12.64% (11.88%, 13.35%) | 51 (48, 54) | 71,019 (66,733, 75,032) | 15.83 (14.71, 16.89) | 5,791.05 (5,378.73, 6,185.46) |
| France (2023) | 10.94% (10.14%, 11.78%) | 41 (38, 44) | 58,165 (53,897, 62,642) | 14.41 (13.17, 15.69) | 4,902.82 (4,452.67, 5,360.21) |
| Greece (2004) | 11.30% (9.46%, 12.87%) | 49 (41, 56) | 9,736 (8,154, 11,094) | 18.80 (15.65, 22.23) | 6,664.22 (5,476.09, 7,844.22) |
| Greece (2005) | 11.74% (10.21%, 13.22%) | 50 (44, 57) | 10,145 (8,821, 11,430) | 18.95 (16.38, 21.53) | 6,842.29 (5,836.00, 7,828.07) |
| Greece (2006) | 9.63% (8.12%, 11.17%) | 41 (35, 48) | 8,380 (7,071, 9,720) | 15.09 (12.65, 17.50) | 5,490.22 (4,553.46, 6,407.93) |
| Greece (2007) | 12.45% (10.95%, 14.05%) | 55 (48, 62) | 11,293 (9,928, 12,744) | 17.78 (15.42, 20.35) | 6,683.52 (5,685.18, 7,638.73) |
| Greece (2008) | 8.43% (6.78%, 10.08%) | 36 (29, 43) | 7,511 (6,040, 8,982) | 12.27 (9.69, 15.05) | 4,553.77 (3,511.49, 5,691.14) |
| Greece (2009) | 8.63% (7.14%, 9.98%) | 37 (30, 43) | 7,702 (6,380, 8,914) | 12.67 (10.56, 14.88) | 4,542.99 (3,679.67, 5,344.32) |
| Greece (2010) | 9.97% (8.48%, 11.40%) | 42 (36, 48) | 9,002 (7,656, 10,301) | 13.14 (11.04, 15.43) | 4,860.61 (4,030.42, 5,719.95) |
| Greece (2011) | 10.24% (8.69%, 11.67%) | 44 (37, 50) | 9,468 (8,039, 10,798) | 13.68 (11.57, 15.77) | 5,351.24 (4,473.31, 6,206.59) |
| Greece (2012) | 15.99% (14.75%, 17.08%) | 71 (66, 76) | 15,664 (14,445, 16,736) | 21.27 (19.55, 23.05) | 8,422.33 (7,695.12, 9,144.37) |
| Greece (2013) | 10.56% (9.27%, 11.90%) | 44 (39, 50) | 9,879 (8,674, 11,134) | 13.53 (11.59, 15.26) | 5,183.01 (4,415.64, 5,860.00) |
| Greece (2014) | 9.98% (8.53%, 11.51%) | 42 (36, 49) | 9,555 (8,165, 11,025) | 12.35 (10.50, 14.28) | 4,786.63 (4,046.88, 5,566.31) |
| Greece (2015) | 14.17% (12.84%, 15.45%) | 64 (58, 70) | 14,555 (13,192, 15,866) | 16.33 (14.67, 17.94) | 6,640.08 (5,928.32, 7,313.51) |
| Greece (2016) | 11.07% (9.66%, 12.47%) | 48 (42, 54) | 11,078 (9,663, 12,476) | 12.27 (10.50, 14.22) | 4,784.16 (4,047.78, 5,583.75) |
| Greece (2017) | 14.42% (13.12%, 15.71%) | 65 (59, 71) | 15,225 (13,855, 16,593) | 16.38 (14.83, 18.04) | 6,629.61 (5,975.53, 7,365.96) |
| Greece (2018) | 9.41% (8.17%, 10.63%) | 41 (35, 46) | 9,565 (8,305, 10,807) | 9.75 (8.36, 11.18) | 3,761.08 (3,164.42, 4,338.55) |
| Greece (2019) | 10.25% (8.84%, 11.60%) | 46 (39, 52) | 10,877 (9,377, 12,308) | 11.11 (9.70, 12.51) | 4,532.74 (3,927.35, 5,120.95) |
| Greece (2022) | 16.68% (15.51%, 17.94%) | 85 (79, 92) | 20,354 (18,922, 21,887) | 16.79 (15.60, 18.07) | 7,756.01 (7,190.12, 8,350.65) |
| Greece (2023) | 13.75% (12.59%, 14.92%) | 63 (58, 68) | 15,193 (13,912, 16,487) | 14.60 (13.23, 15.92) | 6,044.03 (5,471.98, 6,598.20) |
| Italy (2011) | 9.41% (8.39%, 10.46%) | 40 (36, 45) | 49,948 (44,501, 55,479) | 10.30 (9.04, 11.60) | 4,007.33 (3,480.44, 4,528.95) |
| Italy (2012) | 10.17% (9.27%, 11.15%) | 44 (40, 48) | 55,731 (50,769, 61,089) | 11.31 (10.11, 12.55) | 4,397.92 (3,902.67, 4,938.04) |
| Italy (2013) | 10.87% (9.83%, 11.84%) | 45 (41, 49) | 58,251 (52,700, 63,457) | 12.11 (10.90, 13.33) | 4,540.93 (4,083.64, 5,049.10) |
| Italy (2014) | 7.73% (6.73%, 8.70%) | 32 (28, 36) | 41,499 (36,089, 46,669) | 8.95 (7.71, 10.12) | 3,237.13 (2,719.13, 3,705.51) |
| Italy (2015) | 13.39% (12.51%, 14.28%) | 59 (55, 63) | 77,911 (72,817, 83,113) | 14.69 (13.56, 15.83) | 5,812.17 (5,341.35, 6,290.56) |
| Italy (2016) | 9.22% (8.20%, 10.27%) | 38 (34, 43) | 51,258 (45,572, 57,102) | 10.58 (9.25, 11.91) | 4,013.42 (3,485.47, 4,535.02) |
| Italy (2017) | 13.94% (13.12%, 14.68%) | 61 (57, 64) | 81,938 (77,136, 86,278) | 15.57 (14.52, 16.60) | 6,085.49 (5,664.82, 6,509.37) |
| Italy (2018) | 9.89% (9.09%, 10.75%) | 41 (38, 45) | 56,345 (51,776, 61,238) | 11.19 (10.12, 12.27) | 4,233.69 (3,823.16, 4,676.52) |
| Italy (2019) | 9.46% (8.48%, 10.43%) | 39 (35, 44) | 54,404 (48,757, 60,003) | 10.66 (9.55, 11.84) | 4,011.64 (3,561.08, 4,486.25) |
| Italy (2022) | 12.77% (12.14%, 13.43%) | 58 (55, 61) | 81,963 (77,924, 86,195) | 13.48 (12.70, 14.29) | 5,602.62 (5,272.38, 5,944.73) |
| Italy (2023) | 12.85% (12.08%, 13.54%) | 53 (50, 56) | 76,057 (71,491, 80,131) | 14.88 (13.92, 15.88) | 5,560.17 (5,195.46, 5,950.77) |
| Italy (2024) | 6.94% (6.04%, 7.81%) | 28 (24, 32) | 40,391 (35,154, 45,475) | 7.63 (6.42, 8.75) | 2,762.84 (2,299.30, 3,191.58) |
| Portugal (2011) | 7.54% (6.00%, 8.89%) | 31 (25, 37) | 6,109 (4,863, 7,205) | 8.41 (6.58, 10.36) | 3,236.51 (2,481.11, 4,039.30) |
| Portugal (2012) | 10.26% (7.92%, 12.14%) | 45 (35, 53) | 8,853 (6,834, 10,479) | 12.90 (10.43, 15.25) | 5,135.72 (4,132.19, 6,105.76) |
| Portugal (2013) | 10.08% (8.23%, 12.12%) | 43 (35, 52) | 8,604 (7,018, 10,345) | 12.79 (10.64, 15.15) | 5,213.15 (4,268.68, 6,173.11) |
| Portugal (2014) | 5.08% (3.38%, 6.85%) | 21 (14, 28) | 4,282 (2,845, 5,768) | 6.86 (4.86, 8.90) | 2,795.03 (1,957.66, 3,553.99) |
| Portugal (2015) | 7.94% (6.17%, 9.55%) | 34 (26, 41) | 7,005 (5,443, 8,429) | 9.82 (7.78, 11.82) | 3,988.27 (3,180.74, 4,815.46) |
| Portugal (2016) | 8.32% (6.59%, 10.20%) | 36 (28, 44) | 7,490 (5,935, 9,185) | 9.71 (7.58, 11.87) | 3,987.28 (3,119.54, 4,850.04) |
| Portugal (2017) | 9.74% (8.31%, 11.22%) | 41 (35, 47) | 8,719 (7,439, 10,047) | 12.49 (10.63, 14.19) | 4,832.79 (4,074.92, 5,489.45) |
| Portugal (2018) | 7.33% (5.61%, 9.03%) | 31 (24, 38) | 6,787 (5,200, 8,362) | 7.62 (5.56, 9.69) | 2,839.40 (1,986.74, 3,711.12) |
| Portugal (2019) | 7.39% (5.38%, 9.27%) | 30 (22, 38) | 6,782 (4,937, 8,505) | 8.52 (6.30, 10.71) | 3,144.05 (2,282.81, 3,972.72) |
| Portugal (2022) | 3.40% (2.00%, 4.74%) | 15 (9, 20) | 3,500 (2,064, 4,880) | 3.01 (1.42, 4.59) | 1,210.03 (550.77, 1,859.30) |
| Portugal (2023) | 7.22% (5.79%, 8.58%) | 29 (23, 34) | 7,080 (5,679, 8,409) | 7.66 (6.03, 9.35) | 2,912.99 (2,278.83, 3,570.72) |
| Spain (2004) | 6.58% (5.88%, 7.28%) | 26 (24, 29) | 18,266 (16,319, 20,198) | 7.74 (6.72, 8.82) | 3,069.25 (2,643.98, 3,475.37) |
| Spain (2005) | 12.80% (12.08%, 13.44%) | 53 (50, 56) | 37,259 (35,163, 39,125) | 17.53 (16.52, 18.66) | 6,672.70 (6,219.15, 7,111.65) |
| Spain (2006) | 5.54% (4.92%, 6.14%) | 22 (19, 24) | 15,343 (13,642, 17,018) | 7.34 (6.48, 8.21) | 2,649.73 (2,306.12, 2,974.05) |
| Spain (2007) | 6.52% (5.90%, 7.16%) | 26 (24, 29) | 18,867 (17,076, 20,730) | 8.80 (7.78, 9.81) | 3,336.03 (2,906.31, 3,742.55) |
| Spain (2008) | 6.70% (5.96%, 7.43%) | 27 (24, 29) | 19,448 (17,276, 21,552) | 8.93 (7.70, 10.09) | 3,475.04 (3,002.73, 3,950.25) |
| Spain (2009) | 5.75% (5.11%, 6.46%) | 22 (20, 25) | 16,716 (14,837, 18,770) | 7.54 (6.48, 8.54) | 2,726.79 (2,308.89, 3,145.39) |
| Spain (2010) | 5.19% (4.46%, 5.99%) | 20 (17, 23) | 15,021 (12,895, 17,319) | 6.69 (5.54, 7.87) | 2,407.14 (1,957.77, 2,896.65) |
| Spain (2011) | 4.98% (4.36%, 5.52%) | 19 (17, 21) | 14,667 (12,829, 16,254) | 6.20 (5.30, 7.11) | 2,307.13 (1,961.70, 2,657.18) |

| | | | | | |
|---|---|---|---|---|---|
| Spain (2012) | 9.31% (8.69%, 9.95%) | 36 (34, 39) | 28,763 (26,841, 30,741) | 12.90 (11.80, 14.01) | 4,536.73 (4,110.18, 4,951.78) |
| Spain (2013) | 6.36% (5.67%, 6.97%) | 24 (21, 26) | 18,963 (16,902, 20,783) | 8.51 (7.39, 9.54) | 2,953.35 (2,568.94, 3,346.77) |
| Spain (2014) | 4.84% (4.19%, 5.46%) | 18 (16, 20) | 14,684 (12,714, 16,558) | 6.33 (5.30, 7.23) | 2,260.77 (1,895.12, 2,618.95) |
| Spain (2015) | 10.34% (9.74%, 10.89%) | 41 (39, 43) | 34,254 (32,268, 36,075) | 13.67 (12.79, 14.58) | 5,058.68 (4,715.67, 5,424.11) |
| Spain (2016) | 5.51% (4.81%, 6.20%) | 21 (18, 24) | 17,648 (15,407, 19,857) | 6.84 (5.72, 7.90) | 2,615.18 (2,199.10, 3,038.12) |
| Spain (2017) | 8.93% (8.32%, 9.50%) | 35 (33, 37) | 29,783 (27,766, 31,707) | 11.94 (11.06, 12.93) | 4,368.39 (4,023.59, 4,739.18) |
| Spain (2018) | 8.85% (8.27%, 9.47%) | 34 (32, 37) | 29,665 (27,715, 31,748) | 11.24 (10.21, 12.22) | 4,219.65 (3,833.33, 4,589.71) |
| Spain (2019) | 6.51% (5.88%, 7.13%) | 24 (22, 27) | 21,382 (19,299, 23,388) | 8.24 (7.31, 9.26) | 2,969.93 (2,614.07, 3,344.46) |
| Spain (2022) | 6.30% (5.72%, 6.83%) | 25 (23, 27) | 22,813 (20,716, 24,755) | 7.91 (7.12, 8.75) | 3,060.22 (2,744.65, 3,399.89) |
| Spain (2023) | 7.96% (7.48%, 8.43%) | 29 (27, 30) | 27,086 (25,450, 28,697) | 10.42 (9.68, 11.14) | 3,686.07 (3,417.25, 3,958.68) |
| Spain (2024) | 4.87% (4.35%, 5.46%) | 17 (16, 20) | 16,637 (14,863, 18,633) | 5.47 (4.64, 6.25) | 1,794.50 (1,476.58, 2,087.09) |

**Supplement Table 8: Sensitivity analysis (i): Country-level summary of heat-, cold- and non-optimal-temperature- (net) related annual average excess deaths counts (EC), attributable fraction (AF, %) for the population aged 65+, and loss in life expectancy (LLE, months) for people aged 65.**

| | EC (95% CrI) | AF (95% CrI) | LLE (95% CrI) |
|---|---:|---:|---:|
| **Heat** | | | |
| France | 1,073 (817, 1,350) | 0.21 (0.16, 0.27) | 0.24 (0.18, 0.30) |
| Greece | 2,099 (1,820, 2,374) | 1.92 (1.66, 2.17) | 1.87 (1.63, 2.12) |
| Italy | 8,465 (8,095, 8,804) | 1.45 (1.39, 1.51) | 1.48 (1.41, 1.55) |
| Portugal | 1,063 (879, 1,259) | 1.18 (0.98, 1.39) | 1.42 (1.13, 1.71) |
| Spain | 4,589 (4,140, 5,020) | 1.36 (1.23, 1.49) | 1.68 (1.52, 1.83) |
| **Cold** | | | |
| France | 41,564 (38,344, 44,770) | 8.27 (7.62, 8.92) | 10.74 (9.84, 11.60) |
| Greece | 9,983 (8,862, 11,165) | 9.17 (8.13, 10.26) | 10.18 (9.02, 11.43) |
| Italy | 53,724 (50,082, 57,471) | 9.41 (8.77, 10.07) | 10.30 (9.52, 11.11) |
| Portugal | 5,748 (4,665, 6,845) | 6.46 (5.25, 7.68) | 7.44 (6.08, 8.68) |
| Spain | 18,624 (17,103, 20,104) | 5.65 (5.18, 6.10) | 5.93 (5.37, 6.47) |
| **Net** | | | |
| France | 42,656 (39,366, 45,856) | 8.49 (7.83, 9.15) | 11.02 (10.13, 11.90) |
| Greece | 12,099 (11,001, 13,259) | 11.10 (10.10, 12.17) | 12.53 (11.39, 13.79) |
| Italy | 62,156 (58,662, 65,757) | 10.86 (10.24, 11.50) | 12.13 (11.35, 12.95) |
| Portugal | 6,822 (5,798, 7,858) | 7.65 (6.51, 8.81) | 9.05 (7.75, 10.39) |
| Spain | 23,213 (21,890, 24,479) | 7.01 (6.60, 7.40) | 7.79 (7.28, 8.32) |

Note: In sensitivity analysis (i), we used the approximated daily mortality data from Eurostat weekly data for EC and AF, and aggregated the NUTS3-specific yearly mortality data at 5-year age groups (65-69, 70-74, 75-79, 80-84, and 85+) for Greece, Italy, Portugal, and France, and aggregated at 10-year age groups (65-74, 75-84, 85+) for Spain for LLE.

**Supplement Table 9: Sensitivity analysis (ii): Country-level summary of heat-, cold- and non-optimal-temperature- (net) related annual average excess deaths counts (EC), attributable fraction (AF, %) for the population aged 65+, and loss in life expectancy (LLE, months) for people aged 65.**

| | EC (95% CrI) | AF (95% CrI) | LLE (95% CrI) |
|---|---:|---:|---:|
| **Heat** | | | |
| France | 1,073 (817, 1,350) | 0.21 (0.16, 0.27) | 0.24 (0.18, 0.30) |
| Greece | 2,099 (1,820, 2,374) | 1.92 (1.66, 2.17) | 1.87 (1.63, 2.12) |
| Italy | 8,465 (8,095, 8,804) | 1.45 (1.39, 1.51) | 1.48 (1.41, 1.55) |
| Portugal | 1,063 (879, 1,259) | 1.18 (0.98, 1.39) | 1.42 (1.13, 1.71) |
| Spain | 4,589 (4,140, 5,020) | 1.36 (1.23, 1.49) | 1.65 (1.50, 1.80) |
| **Cold** | | | |
| France | 41,564 (38,344, 44,770) | 8.27 (7.62, 8.92) | 10.74 (9.84, 11.60) |
| Greece | 9,983 (8,862, 11,165) | 9.17 (8.13, 10.26) | 10.18 (9.02, 11.43) |
| Italy | 53,724 (50,082, 57,471) | 9.41 (8.77, 10.07) | 10.30 (9.52, 11.11) |
| Portugal | 5,748 (4,665, 6,845) | 6.46 (5.25, 7.68) | 7.44 (6.08, 8.68) |
| Spain | 18,624 (17,103, 20,104) | 5.65 (5.18, 6.10) | 5.84 (5.29, 6.37) |
| **Net** | | | |
| France | 42,656 (39,366, 45,856) | 8.49 (7.83, 9.15) | 11.02 (10.13, 11.90) |
| Greece | 12,099 (11,001, 13,259) | 11.10 (10.10, 12.17) | 12.53 (11.39, 13.79) |
| Italy | 62,156 (58,662, 65,757) | 10.86 (10.24, 11.50) | 12.13 (11.35, 12.95) |
| Portugal | 6,822 (5,798, 7,858) | 7.65 (6.51, 8.81) | 9.05 (7.75, 10.39) |
| Spain | 23,213 (21,890, 24,479) | 7.01 (6.60, 7.40) | 7.67 (7.16, 8.19) |

Note: In sensitivity analysis (ii), we used the approximated daily mortality data from Eurostat weekly data for EC and AF, and summarized the annual deaths at 5-year age groups for all the countries for LLE.

**Supplement Table 10: Sensitivity analysis (iii): Country-level summary of heat-, cold- and non-optimal-temperature- (net) related annual average excess deaths counts (EC), attributable fraction (AF, %) for the population aged 65+, and loss in life expectancy (LLE, months) for people aged 65.**

| | EC (95% CrI) | AF (95% CrI) | LLE (95% CrI) |
|---|---:|---:|---:|
| **Heat** | | | |
| France | 1,108 (844, 1,395) | 0.22 (0.17, 0.28) | 0.25 (0.19, 0.31) |
| Greece | 2,086 (1,814, 2,355) | 1.95 (1.69, 2.20) | 1.91 (1.65, 2.15) |
| Italy | 8,910 (8,547, 9,265) | 1.53 (1.47, 1.59) | 1.51 (1.44, 1.58) |
| Portugal | 1,105 (917, 1,304) | 1.23 (1.02, 1.44) | 1.48 (1.18, 1.77) |
| Spain | 4,381 (3,958, 4,794) | 1.38 (1.25, 1.51) | 1.70 (1.54, 1.85) |
| **Cold** | | | |
| France | 41,293 (38,066, 44,473) | 8.26 (7.60, 8.90) | 10.69 (9.79, 11.55) |
| Greece | 9,804 (8,702, 10,962) | 9.18 (8.14, 10.27) | 10.10 (8.94, 11.34) |
| Italy | 51,571 (48,024, 55,315) | 9.02 (8.40, 9.68) | 10.28 (9.50, 11.08) |
| Portugal | 5,717 (4,633, 6,813) | 6.42 (5.21, 7.64) | 7.39 (6.04, 8.63) |
| Spain | 17,563 (16,164, 18,949) | 5.66 (5.21, 6.10) | 5.79 (5.24, 6.32) |
| **Net** | | | |
| France | 42,414 (39,150, 45,590) | 8.48 (7.82, 9.14) | 10.98 (10.09, 11.86) |
| Greece | 11,902 (10,822, 13,044) | 11.14 (10.14, 12.22) | 12.50 (11.36, 13.74) |
| Italy | 60,453 (56,986, 64,007) | 10.55 (9.94, 11.18) | 12.15 (11.37, 12.96) |
| Portugal | 6,833 (5,812, 7,869) | 7.67 (6.52, 8.81) | 9.07 (7.77, 10.41) |
| Spain | 21,939 (20,711, 23,134) | 7.04 (6.64, 7.43) | 7.67 (7.16, 8.19) |

Note: In sensitivity analysis (iii), we estimated the nationwide impact by restricting the temporal coverage of the main analysis data sets (from national statistical offices) to the periods in Supplement Table 2 for EC and AF, while using the 5-year age group annual mortality data (the same as the one used in the sensitivity analysis (ii)) for LLE.

**Supplement Table 11: Summary of results in existing studies.**

| Region | Period (resolution) | Age | Results in previous studies | Reference |
| --- | --- | --- | --- | --- |
| Greece (14 cities) | 2000–2019 (daily) | 20+ | annual excess deaths counts (EC) due to cold: 3,132 (2,315-3,913) and heat 507 (337-663); attributable fraction (AF, %) due to cold 6.90 (5.10-8.62) and heat 1.12 (0.74-1.46). | [9] |
| Italy (87 cities) | 2000–2019 (daily) | 20+ | annual EC due to cold: 13,885 (10,465-17,220) and heat 3,259 (2,498-3,936); AF due to cold 6.28 (4.74-7.79) and heat 1.47 (1.13-1.78). | [9] |
| France (72 cities) | 2000–2019 (daily) | 20+ | annual EC due to cold: 10,531 (7,798-13,303) and heat 897 (719-1,071); AF due to cold 5.45 (4.04-6.89) and heat 0.46 (0.37-0.55). | [9] |
| Spain (90 cities) | 2000–2019 (daily) | 20+ | annual EC due to cold: 10,095 (6,771 to 13,354) and heat 1,762 (1,253-2,282); AF due to cold 5.02 (3.37-6.65) and heat 0.88 (0.62-1.14). | [9] |
| Portugal (14 cities) | 2000–2019 (daily) | 20+ | annual EC due to cold: 2,798 (2,121 to 3,436) and heat 344 (254-440); AF due to cold 6.51 (4.93-7.99) and heat 0.80 (0.59-1.02). | [9] |
| Greece | 2022 (weekly, 30 May-4 September) | 65–79 | EC: 321 (-10, 649), excess deaths rate (ER) per million: 198 (-6, 401) | [14] |
| Greece | 2022 (summer, weekly) | 80+ | EC: 2,245 (1437, 3054), ER: 2,977 (1,905, 4,050) | [14] |
| Italy | 2022 (summer, weekly) | 65–79 | EC: 2,326 (1,026, 3,601), ER: 244 (108, 377) | [14] |
| Italy | 2022 (summer, weekly) | 80+ | EC: 14,821 (12,004, 17,483), ER: 3,290 (2,664, 3,880) | [14] |
| France | 2022 (summer, weekly) | 65–79 | EC: 1,673 (-87, 3,443), ER: 169 (-9, 348) | [14] |
| France | 2022 (summer, weekly) | 80+ | EC: 2,832 (4, 5,395), ER: 706 (1, 1,346) | [14] |
| Spain | 2022 (summer, weekly) | 65–79 | EC: 1,476 (357, 2,544), ER: 222 (54, 383) | [14] |
| Spain | 2022 (summer, weekly) | 80+ | EC: 9,436 (5,855, 12,563), ER: 3,273 (2,031, 4,357) | [14] |
| Portugal | 2022 (summer, weekly) | 65–79 | EC: 379 (129, 617), ER: 219 (74, 357) | [14] |
| Portugal | 2022 (summer, weekly) | 80+ | EC: 1,464 (937, 1,947), ER: 2,036 (1,302, 2,706) | [14] |
| Greece | 2022 (summer 1 June-30 September, daily-ERFs, weekly) | Total | EC: 2,517 (1,475-3,444), ER (per million): 241 (141-329) | [15] |
| Greece | 2023 (summer 1 June-30 September, daily-ERFs, weekly) | Total | EC: 3,887 (2,849-4,780), ER (per million): 373 (274-459) | [15] |
| Greece | 2024 (summer 1 June-30 September, daily-ERFs, weekly) | Total | EC: 5,980 (4,455-7,282), ER (per million): 574 (428-699) | [15] |
| Italy | 2022 (summer, daily-ERFs, weekly) | Total | EC: 18,801 (13,761-23,133), ER (per million): 318 (233-392) | [15] |
| Italy | 2023 (summer, daily-ERFs, weekly) | Total | EC: 13,790 (10,199-16,836), ER (per million): 234 (173-285) | [15] |
| Italy | 2024 (summer, daily-ERFs, weekly) | Total | EC: 19,038 (13,858-23,506), ER (per million): 323 (235-398) | [15] |
| France | 2022 (summer, daily-ERFs, weekly) | Total | EC: 5,839 (1,882-9,189), ER (per million): 89 (29–140) | [15] |
| France | 2023 (summer, daily-ERFs, weekly) | Total | EC: 3,614 (1,148-5,669), ER (per million): 55 (17-86) | [15] |
| France | 2024 (summer, daily-ERFs, weekly) | Total | EC: 2,451 (861-3,785), ER (per million): 37 (13-57) | [15] |
| Spain | 2022 (summer, daily-ERFs, weekly) | Total | EC: 12,135 (8,207-15,431), ER (per million): 256 (173-325) | [15] |
| Spain | 2023 (summer, daily-ERFs, weekly) | Total | EC: 8,335 (5,627-10,614), ER (per million): 173 (117-221) | [15] |
| Spain | 2024 (summer, daily-ERFs, weekly) | Total | EC: 6,743 (4,655-8,513), ER (per million): 140 (97-177) | [15] |
| Portugal | 2022 (summer, daily-ERFs, weekly) | Total | EC: 1,622 (1,155-2,009), ER (per million): 156 (111-193) | [15] |
| Portugal | 2023 (summer, daily-ERFs, weekly) | Total | EC: 1,075 (753-1,335), ER (per million): 102 (72-127) | [15] |
| Portugal | 2024 (summer, daily-ERFs, weekly) | Total | EC: 938 (637-1,190), ER (per million): 89 (61-113) | [15] |

### Supplement figures

#### Supplement Figure 1: Spatial distributions of summer (June - September) average daily mean temperature across years.

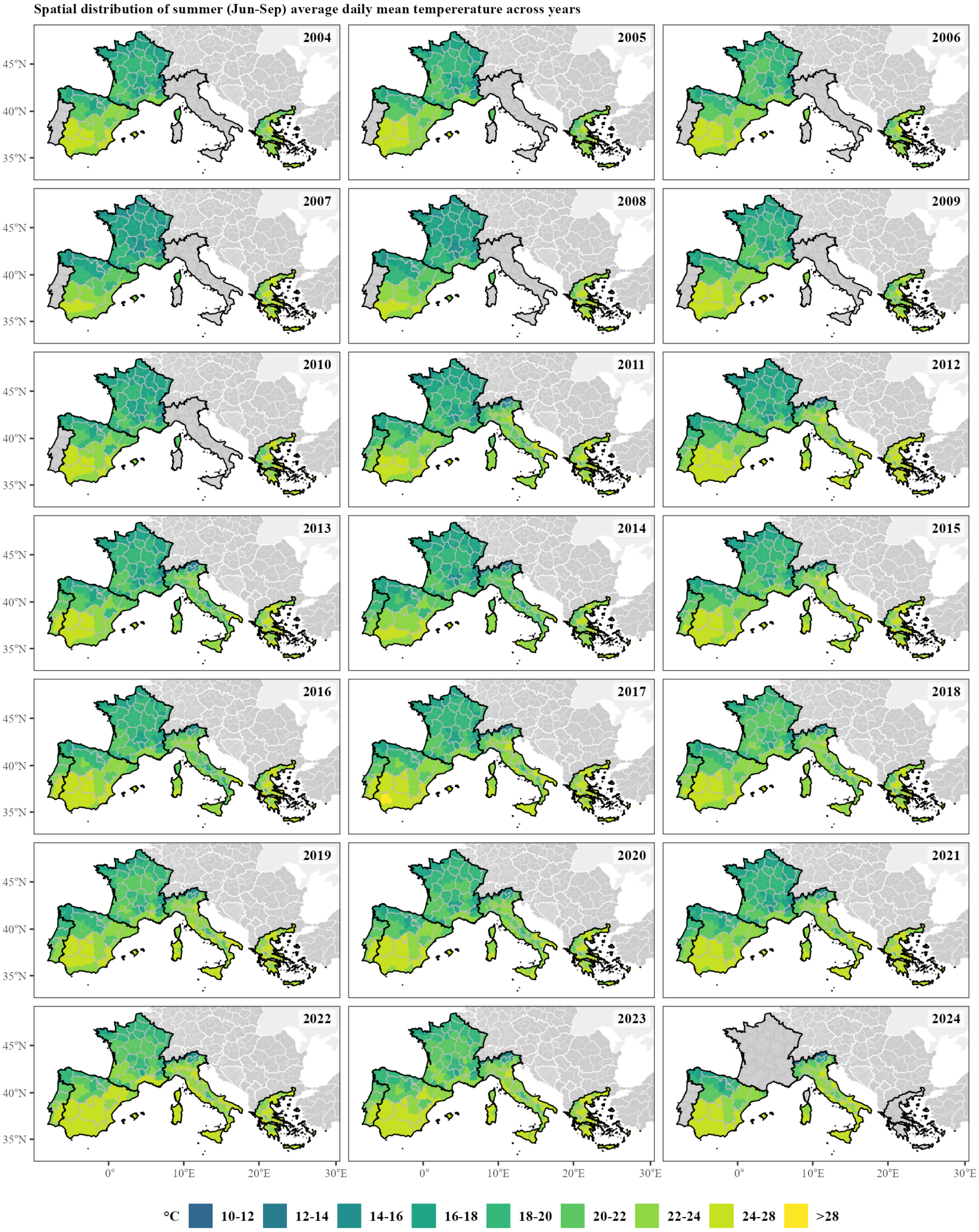

**Supplement Figure 2: Spatial distributions of winter (November - February) average daily mean temperature across years.**

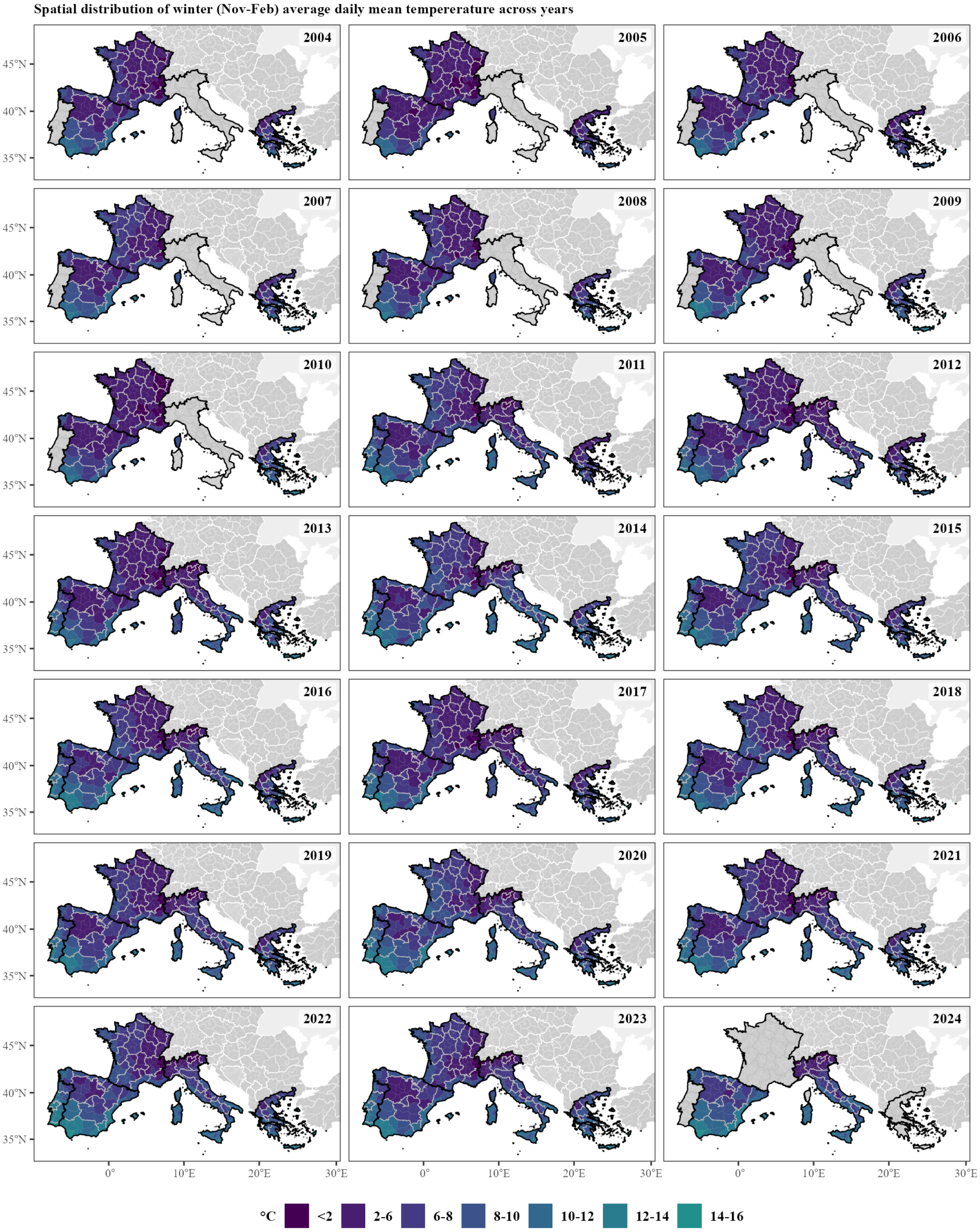

**Supplement Figure 3: Spatial distributions of annual mortality rates for population over 65 years old across years.**

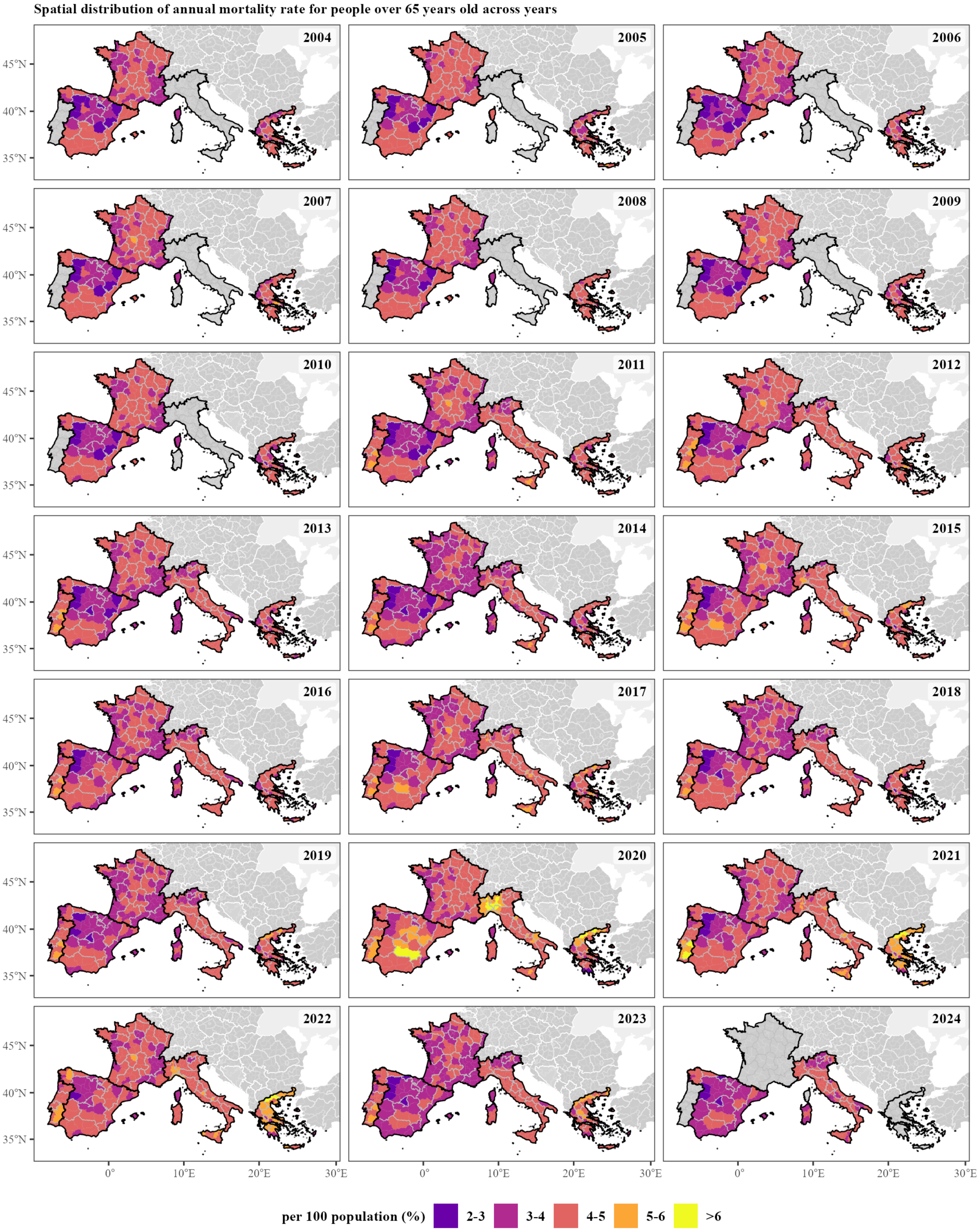

### Supplement Figure 4: Spatio-temporally varying relative risk for 65-84 (Panel A), 85+ (Panel B), and 65+ (Panel C) age groups in Portugal.

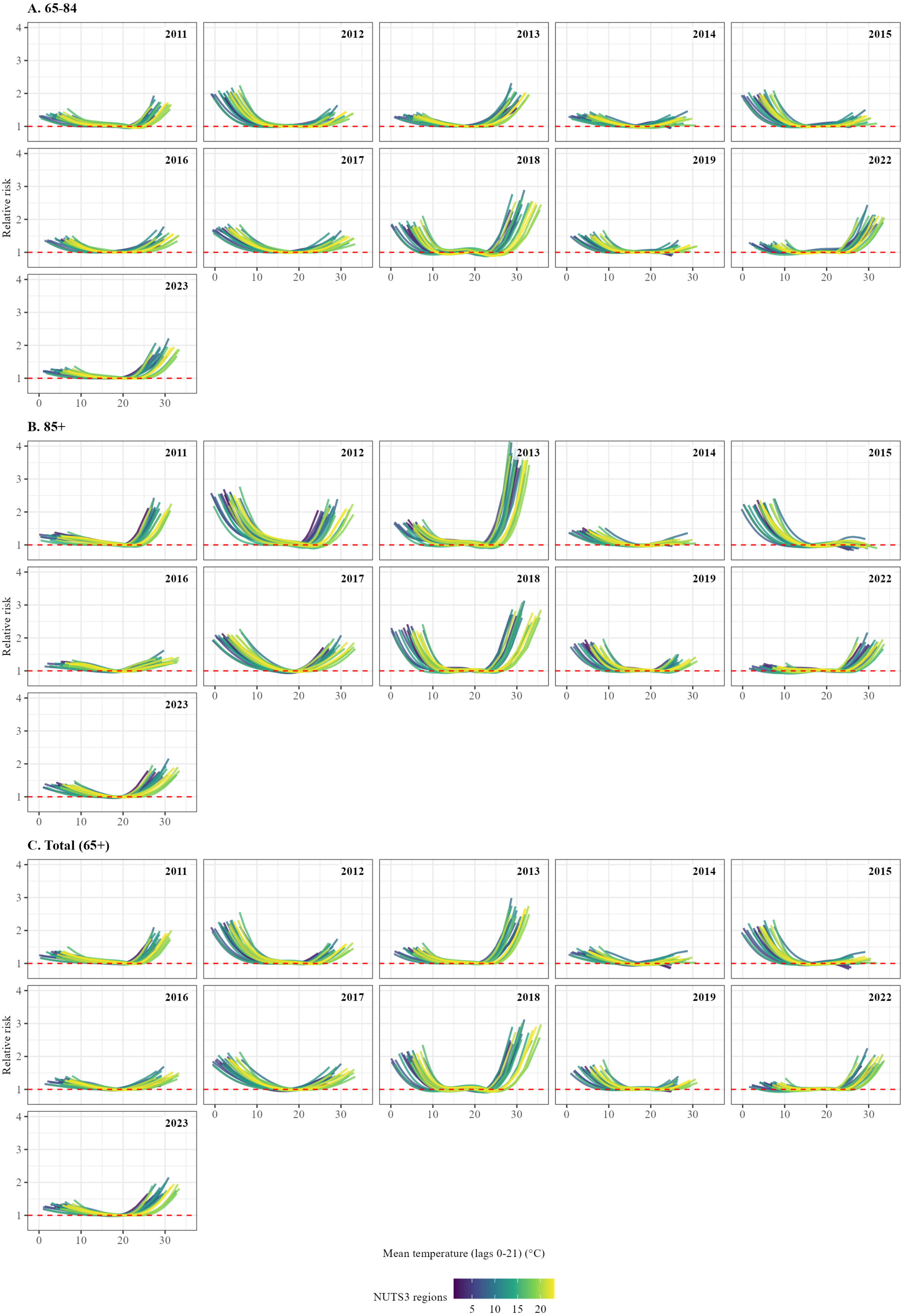

### Supplement Figure 5: Spatio-temporally varying relative risk for 65-84 (Panel A), 85+ (Panel B), and 65+ (Panel C) in Spain.

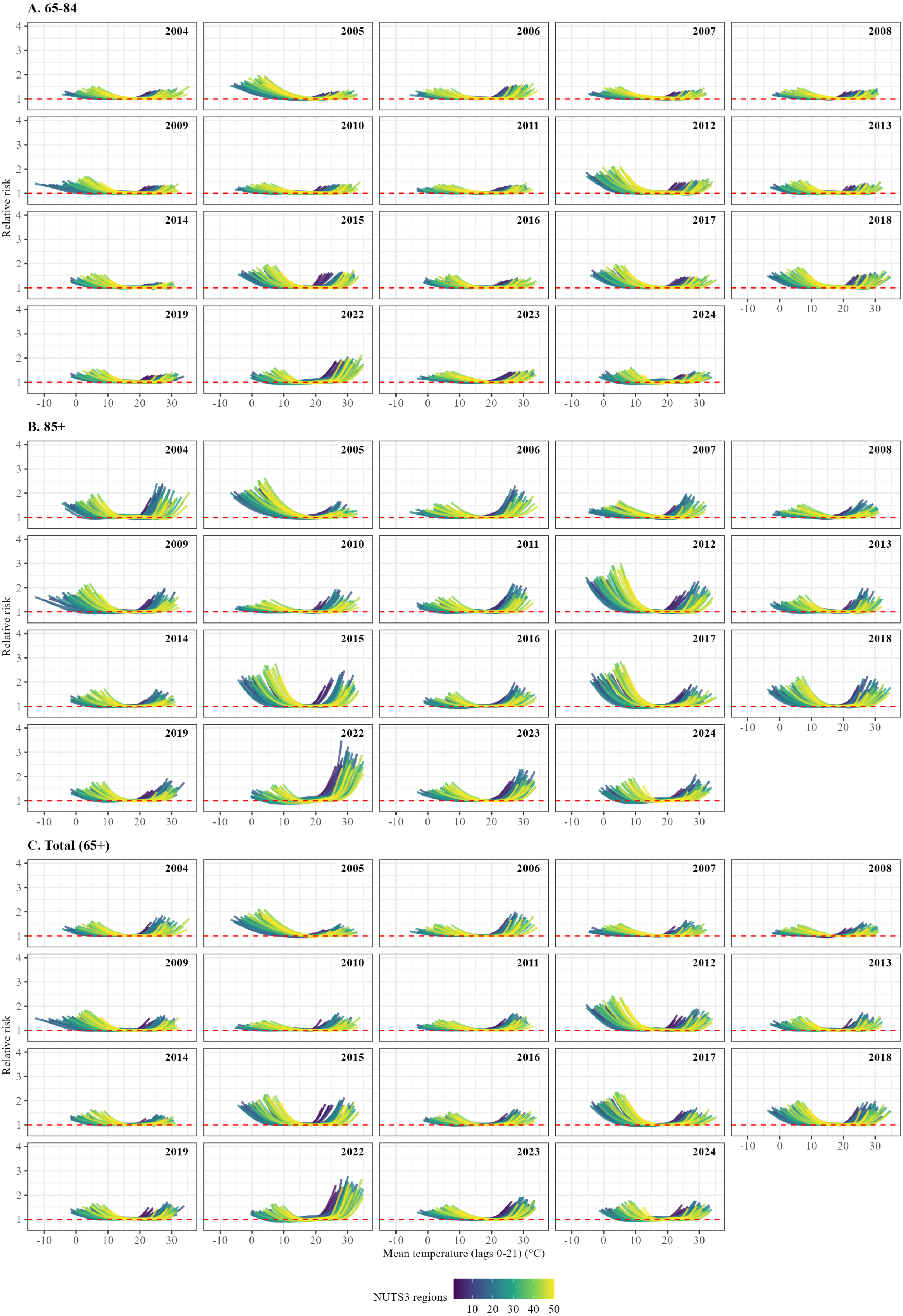

**Supplement Figure 6: Spatio-temporally varying relative risk for 65-84 (Panel A), 85+ (Panel B), and 65+ (Panel C) in France.**

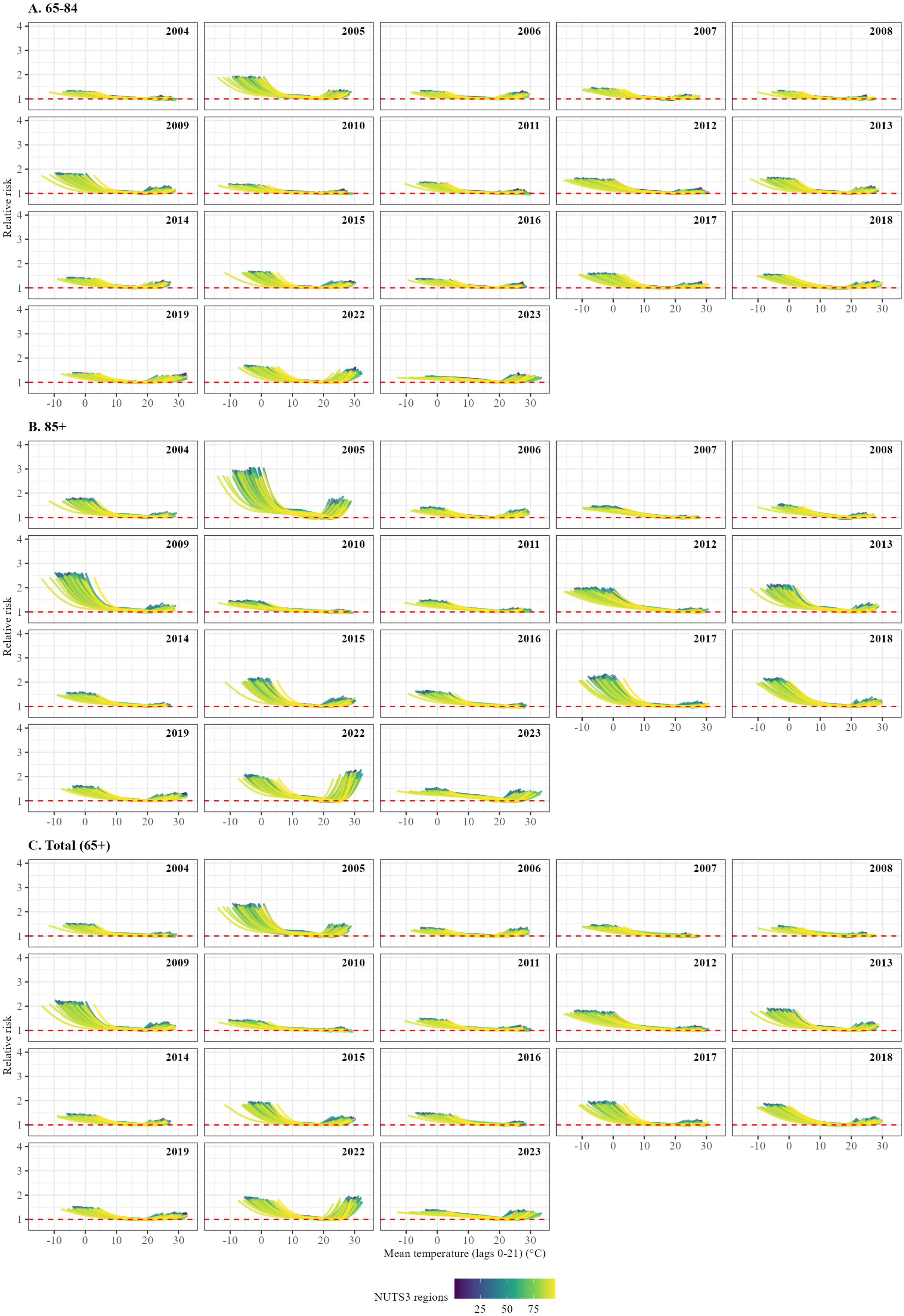

**Supplement Figure 7: Spatio-temporally varying relative risk for 65-84 (Panel A), 85+ (Panel B), and 65+ (Panel C) in Italy.**

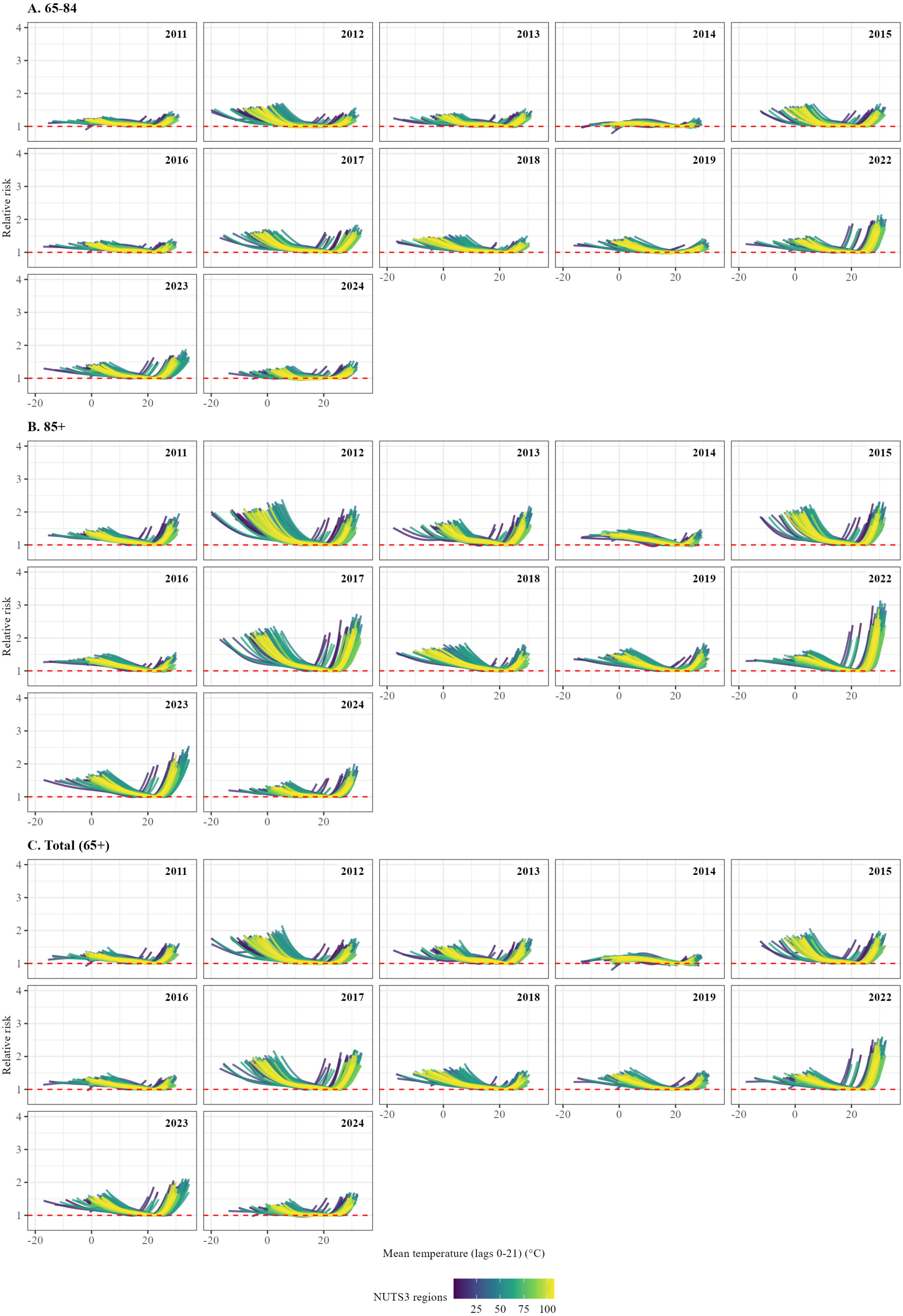

**Supplement Figure 8: Spatio-temporally varying relative risk for 65-84 (Panel A), 85+ (Panel B), and 65+ (Panel C) in Greece.**

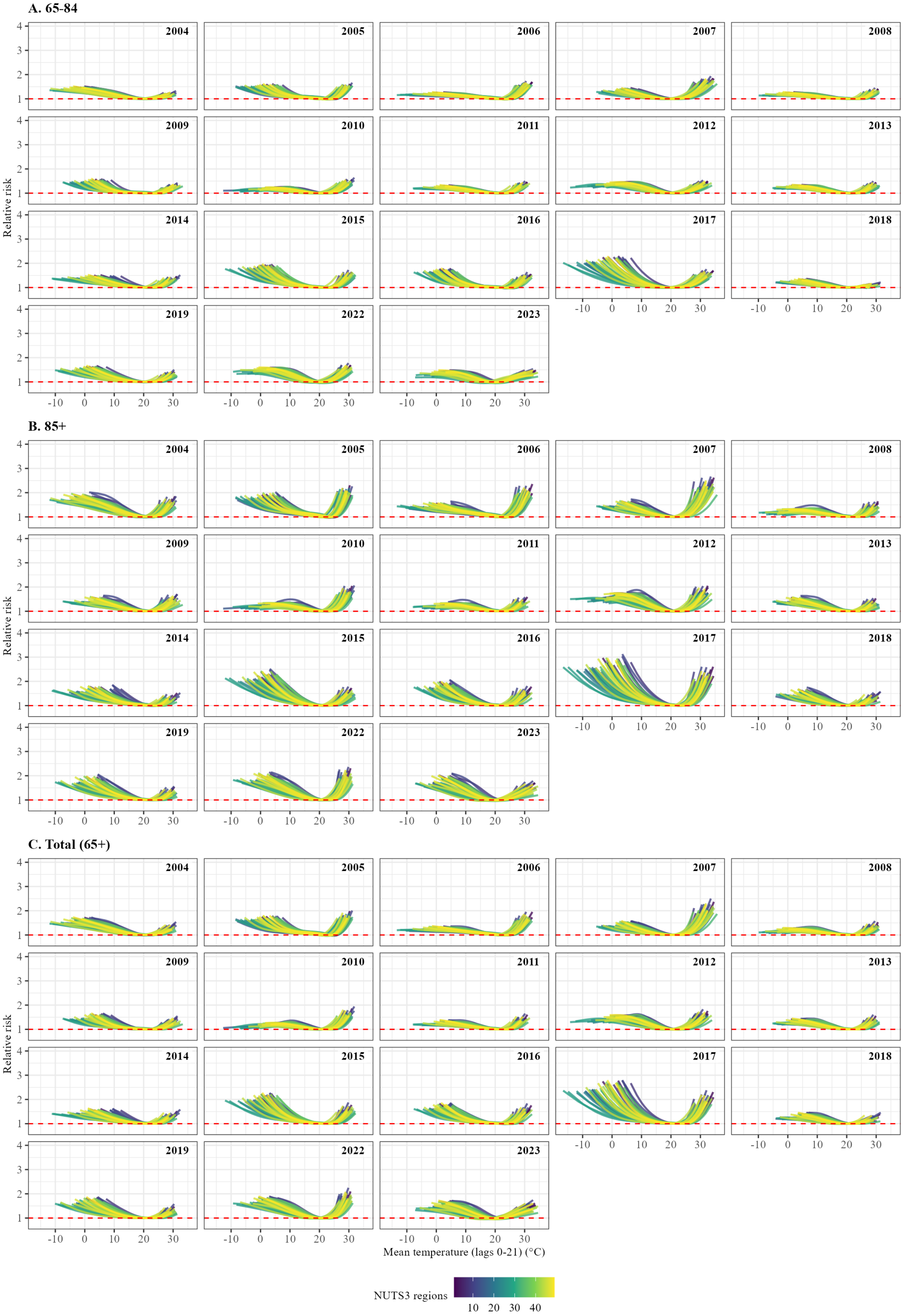

**Supplement Figure 9: Age-group-specific nationwide relative risk across temperature percentiles (1st-99th) in each country [The solid lines show the median estimates, and the shaded areas represent the 95% CrIs].**

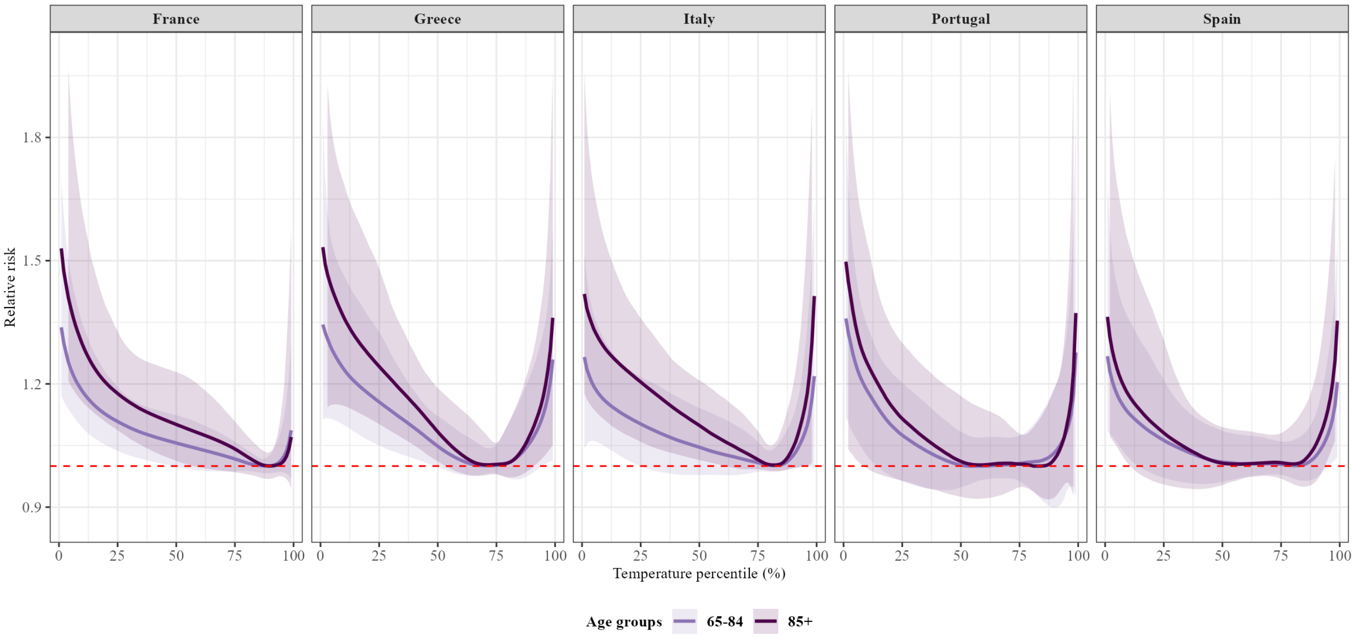

**Supplement Figure 10: Illustration of exposure-lag-response associations with the capital regions for the population aged 65+ in 2019. [The surfaces represent the median estimates of relative risk (RR) at specific temperature-lag; the lightblue curves illustrate cold-related lag-response association with the temperature closest to $5^\circ$C for each region-year; while the lightred curves show the heat-related lag-response relationship with the temperature closest to $30^\circ$C.]**

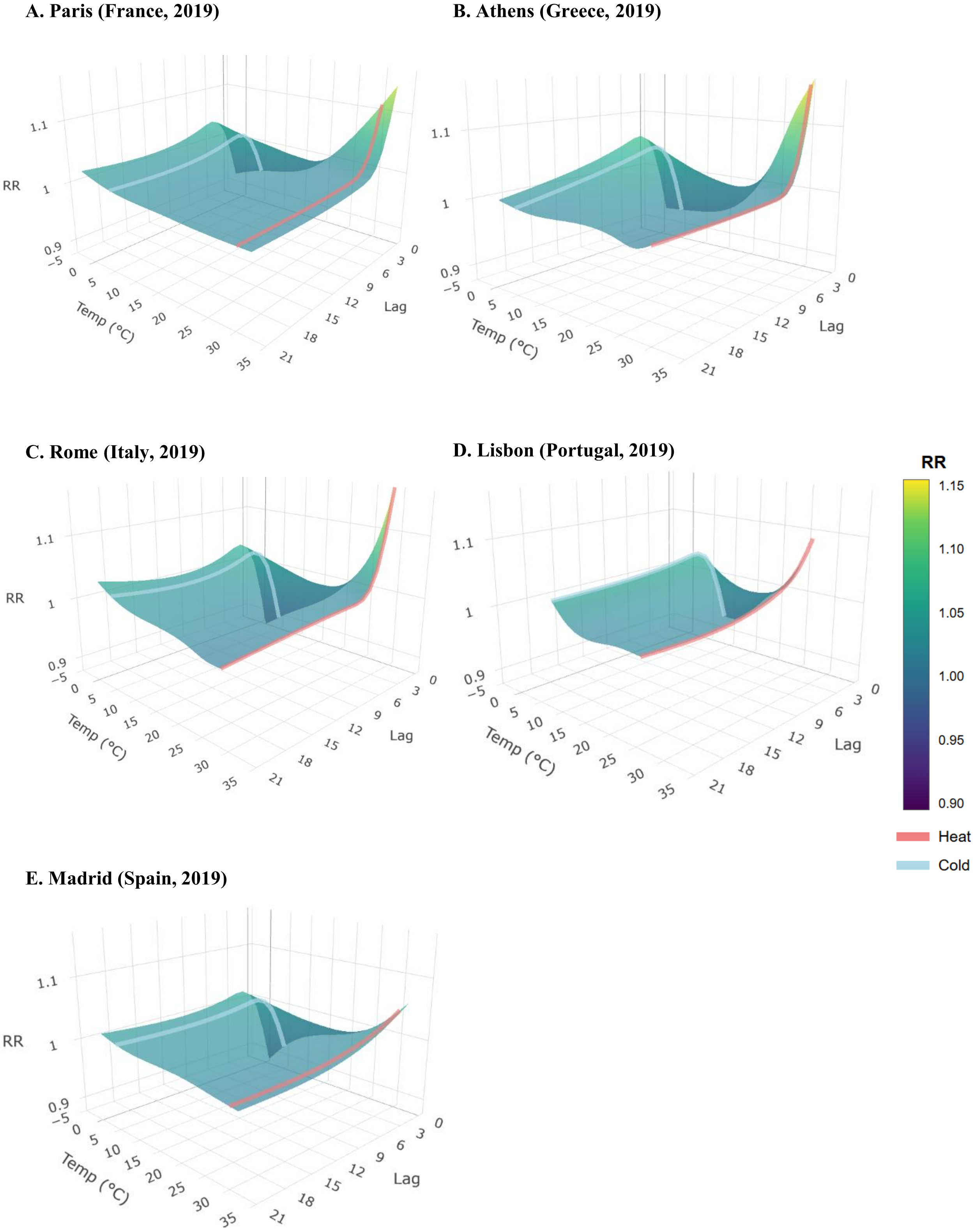

**Supplement Figure 11: Spatial distributions of attributable fraction (AF, %) due to heat (Panel A), cold (Panel B) and non-optimal temperature (net) exposure (Panel C) for people aged 65-84 (annual mean, exclude 2020 and 2021) [Median estimates across the posterior samples on the left, and the posterior probabilities of heat-/cold-/non-optimal-temperature-related AF is higher than their respective overall mean across all countries on the right.]**

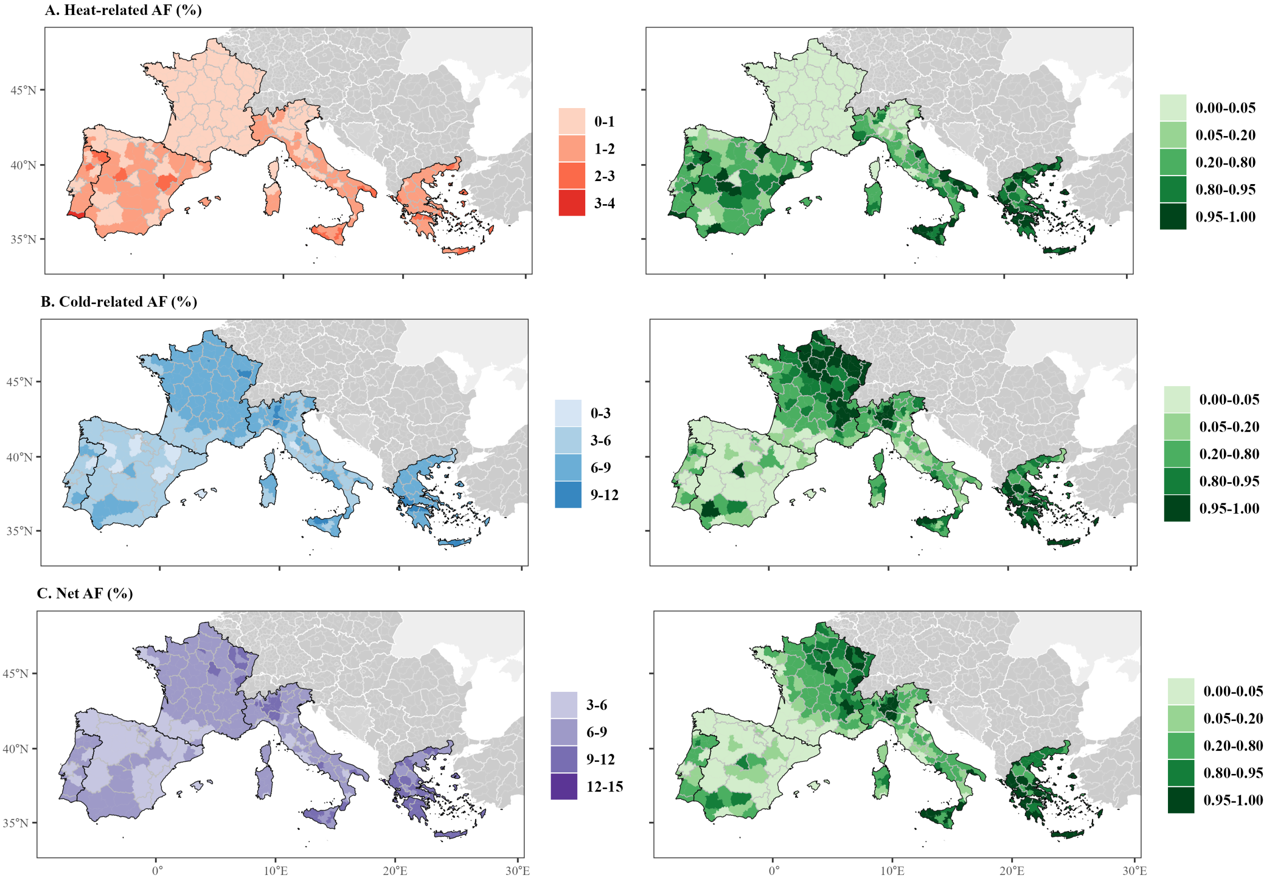

**Supplement Figure 12: Spatial distributions of attributable fraction (AF, %) due to heat (Panel A), cold (Panel B) and non-optimal temperature (net) exposure (Panel C) for people aged 85 and over (annual mean, exclude 2020 and 2021) [Median estimates across the posterior samples on the left, and the posterior probabilities of heat-/cold-/non-optimal-temperature-related AF is higher than their respective overall mean across all countries on the right.]**

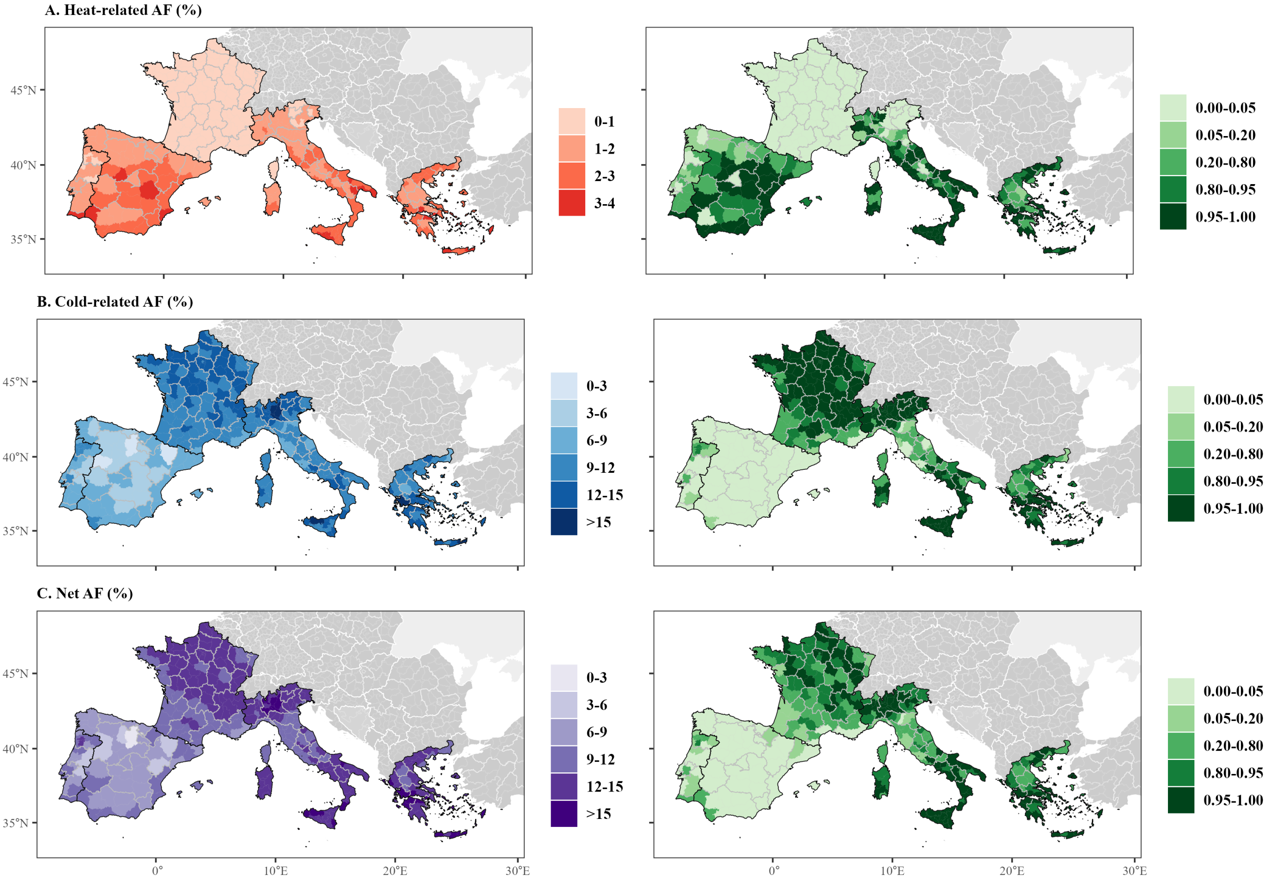

**Supplement Figure 13: Temporal trends of the heat-, cold-, and non-optimal-temperature-related attributable fraction (AF, %) across NUTS3 regions for people aged 65+.**

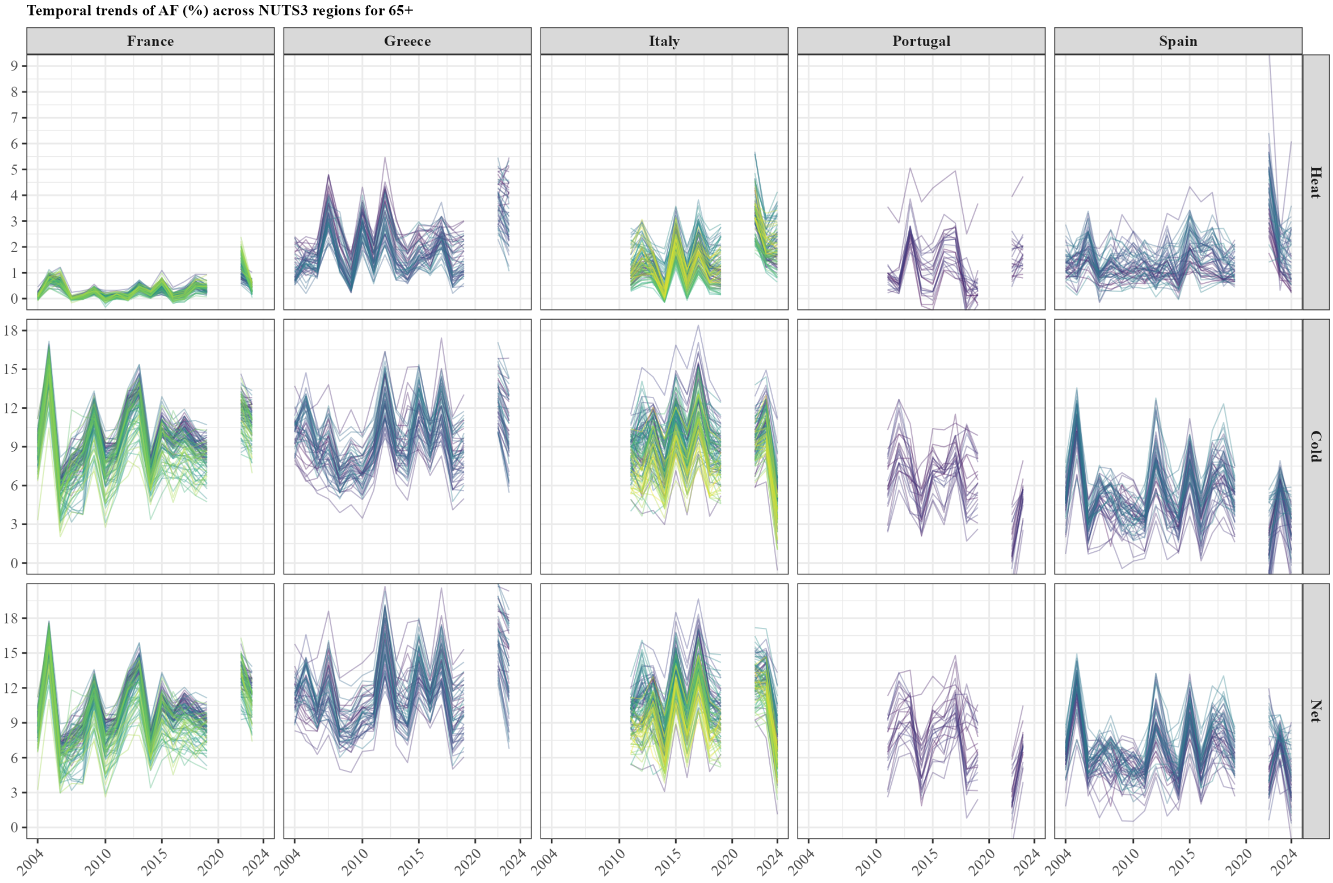

**Supplement Figure 14: Temporal trends of the heat-, cold-, and non-optimal-temperature-related AF (%) for people aged 65-84 [The solid lines show the median estimates, and the shaded areas represent the 95% CrIs; The minimum and maximum AF values for heat, cold, and net temperature effect in each country are highlighted.].**

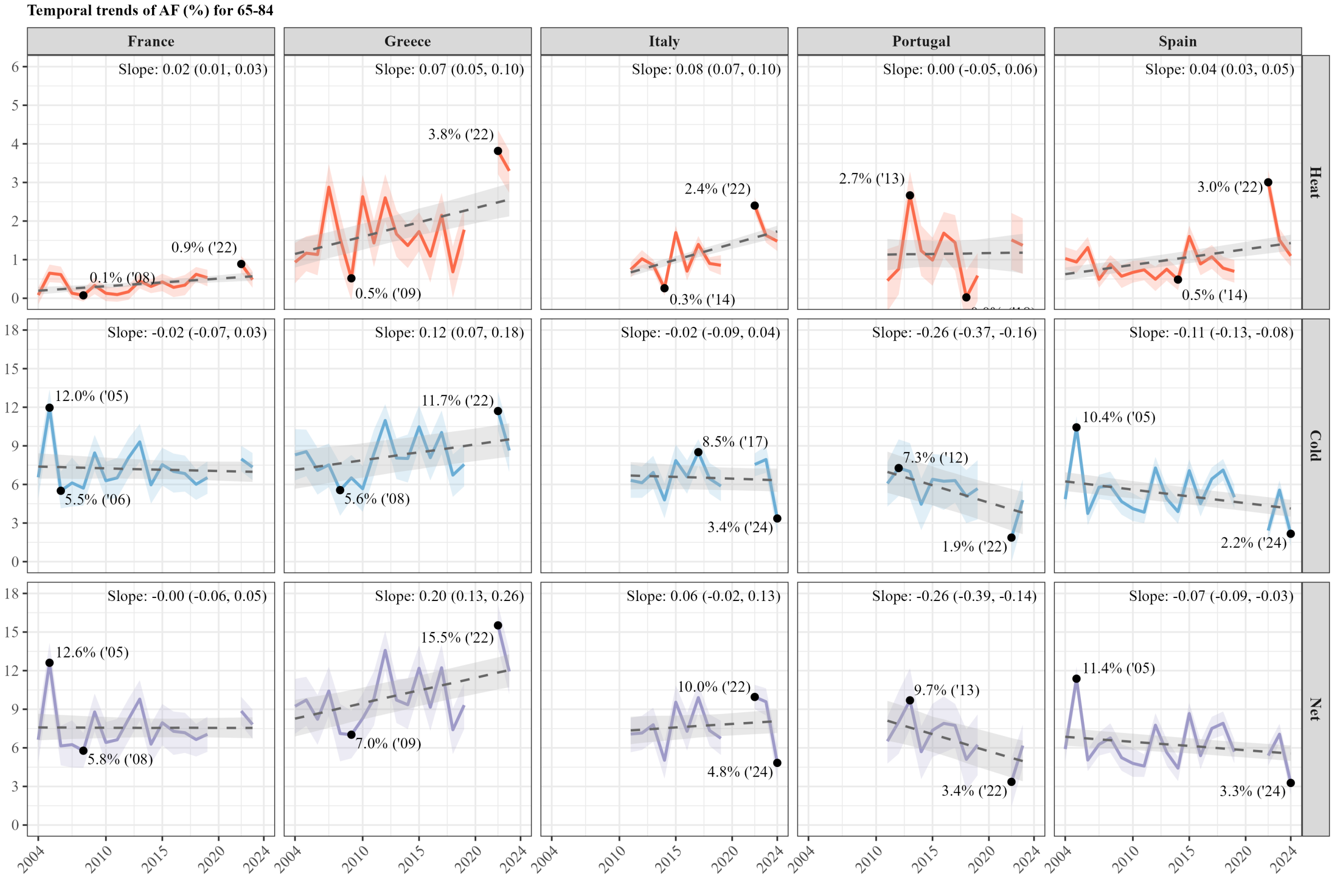

**Supplement Figure 15: Temporal trends of the heat-, cold-, and non-optimal-temperature-related AF (%) for people aged 85 years old and over [The solid lines show the median estimates, and the shaded areas represent the 95% CrIs; The minimum and maximum AF values for heat, cold, and net temperature effect in each country are highlighted.].**

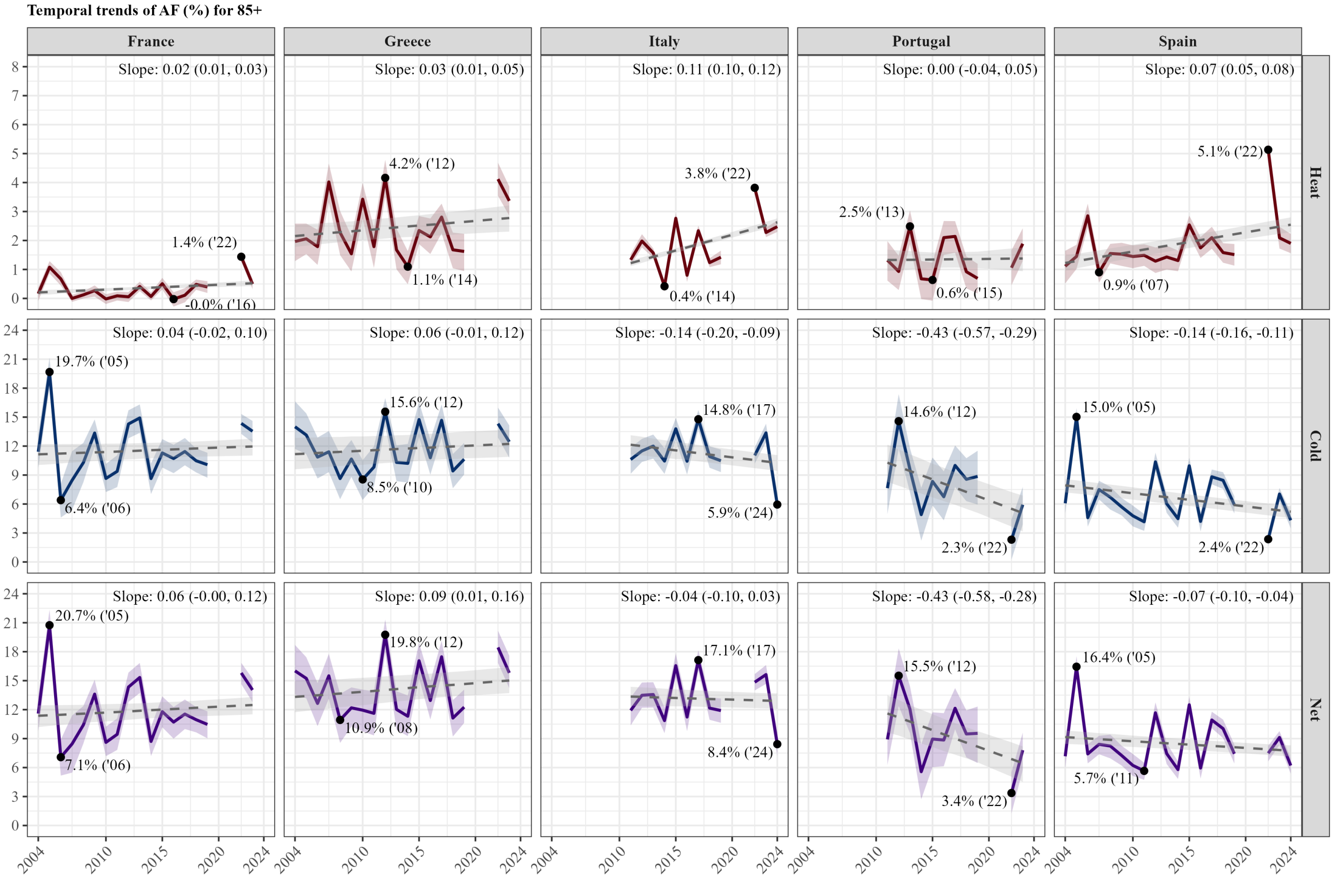

**Supplement Figure 16: Temporal trends of the heat-, cold-, and non-optimal-temperature-related loss in life expectancy (LLE, in months) across NUTS3 regions for people aged at 65.**

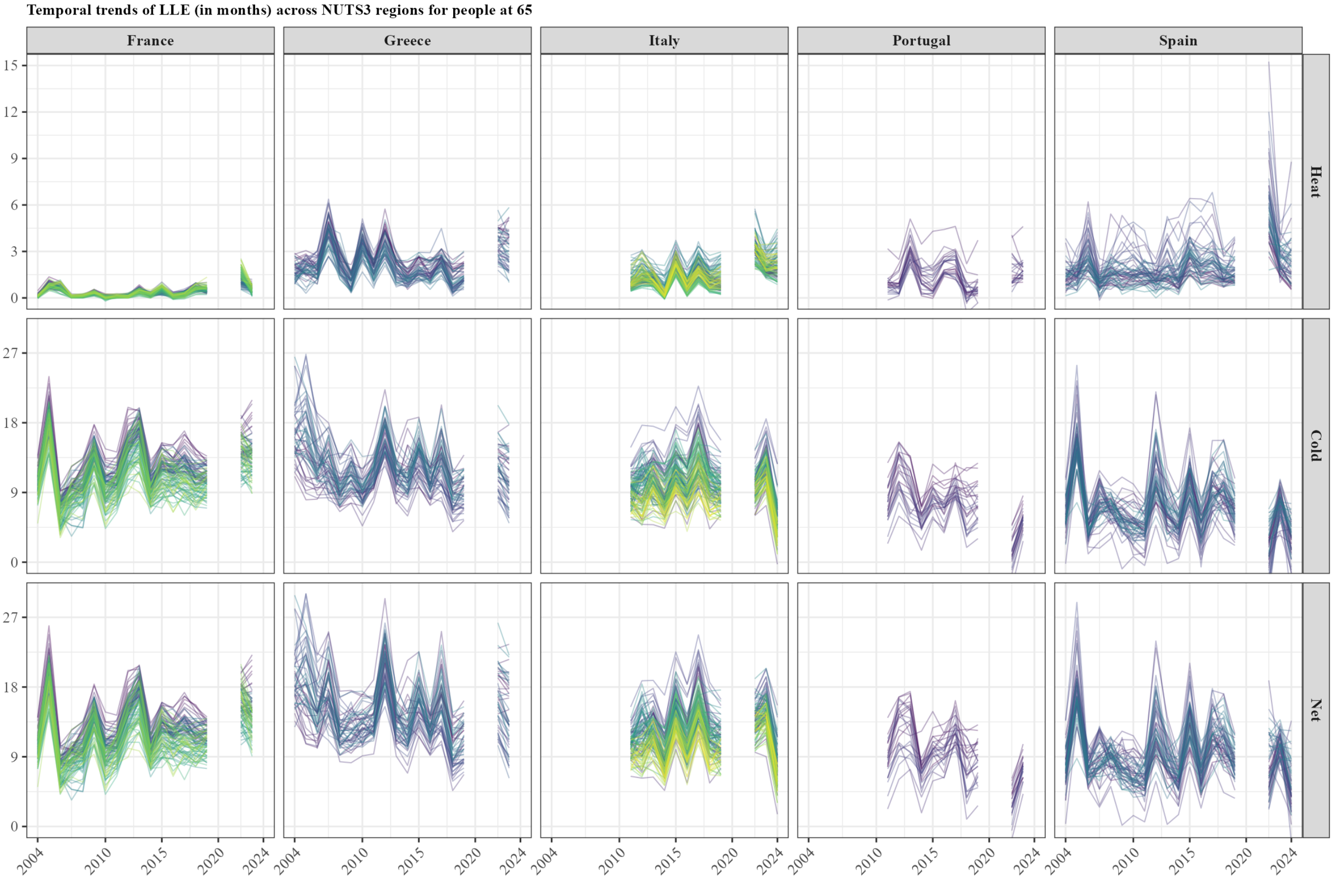

**Supplement Figure 17: A. Spatio-temporal distributions of median attributable fraction (AF, %) due to heat exposure for people aged 65 and over; B. The posterior probability of heat-related AF is higher than the overall mean for those aged 65+ across all countries.**

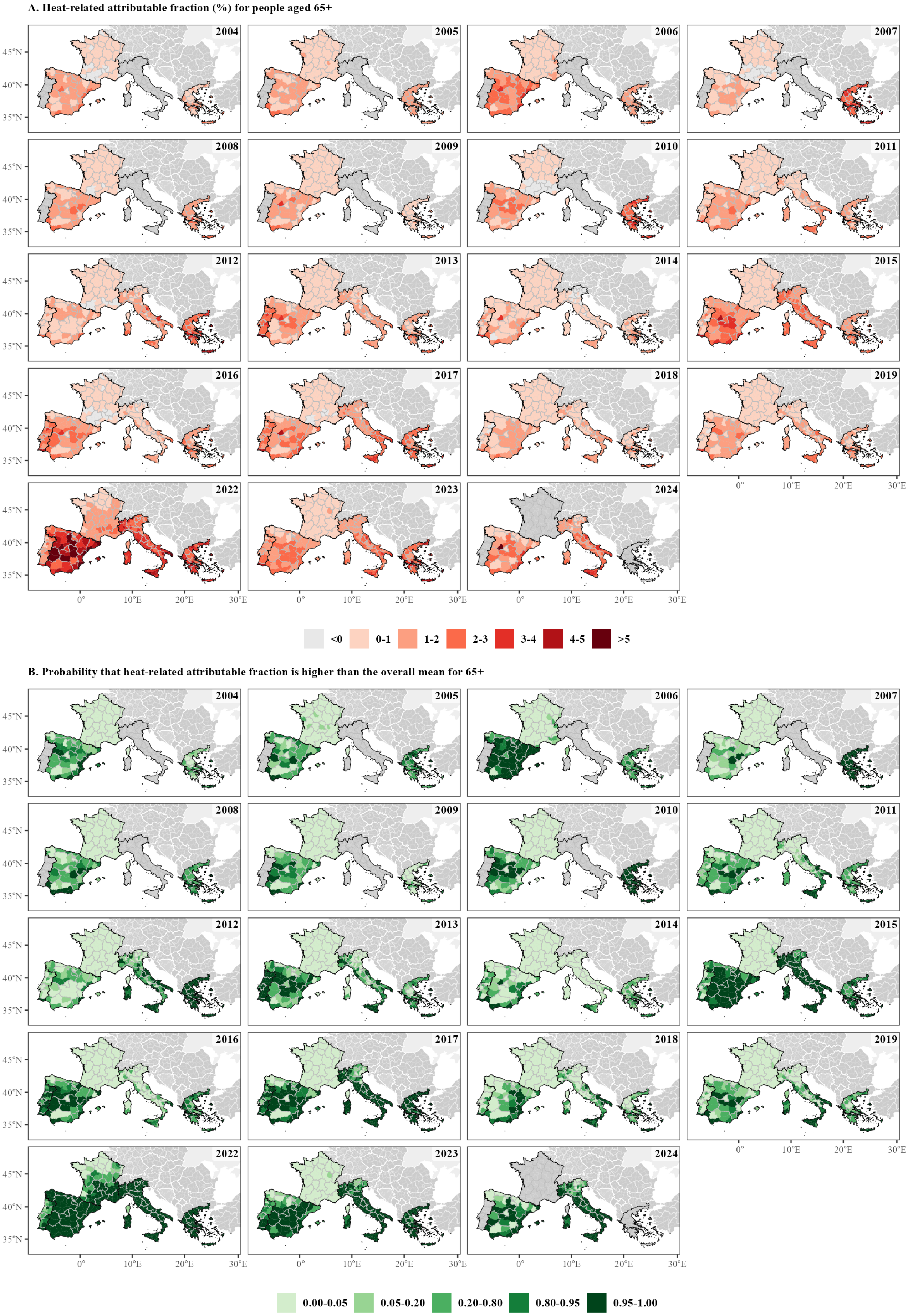

**Supplement Figure 18: A. Spatio-temporal distributions of median attributable fraction (AF, %) due to cold exposure for people aged 65 and over; B. The posterior probability of cold-related AF is higher than the overall mean for those aged 65+ across all countries.**

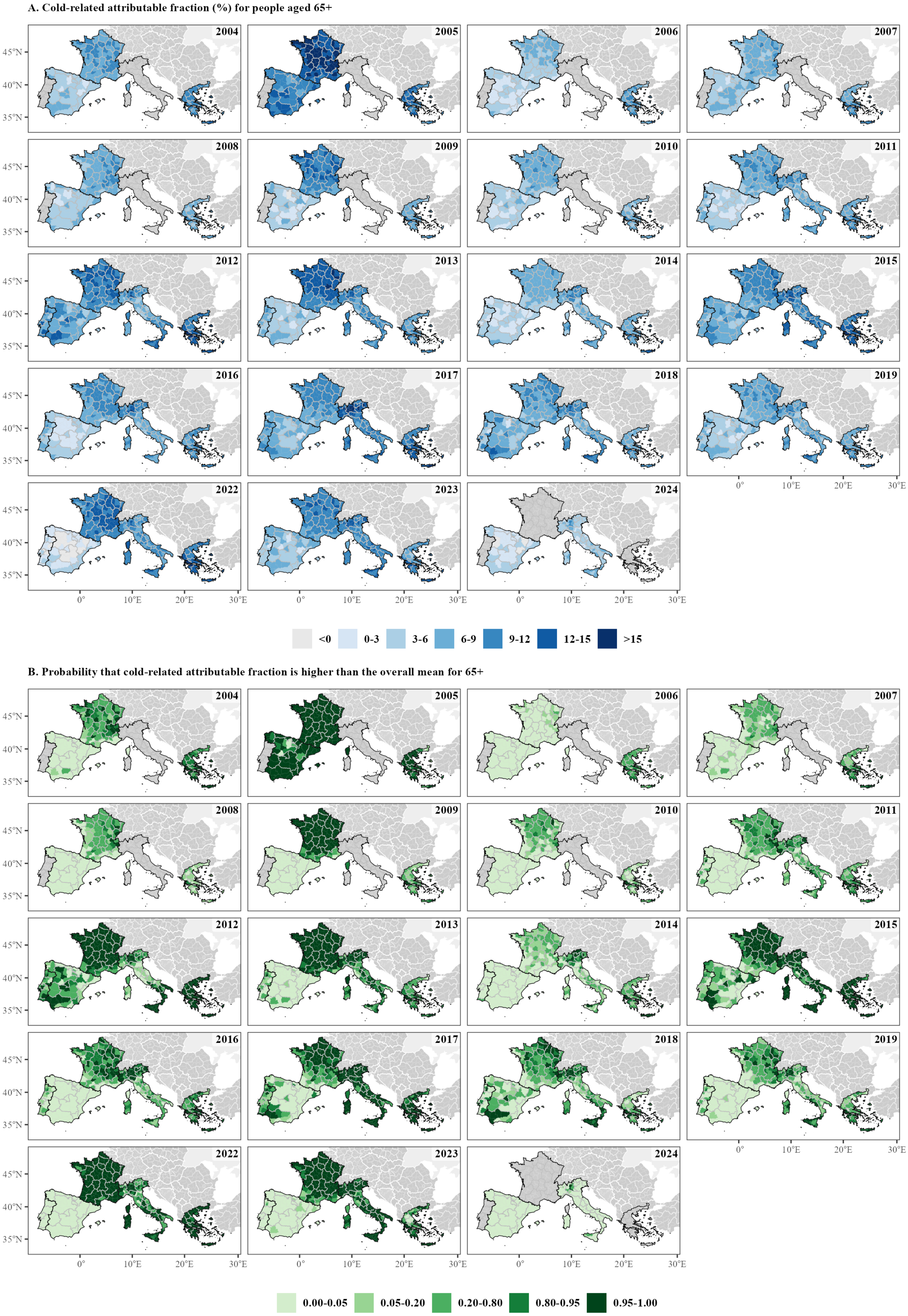

**Supplement Figure 19: A. Spatio-temporal distributions of median net attributable fraction (AF, %) due to non-optimal temperature exposure for people aged 65 and over; B. The posterior probability of net AF is higher than the overall mean for those aged 65+ across all countries.**

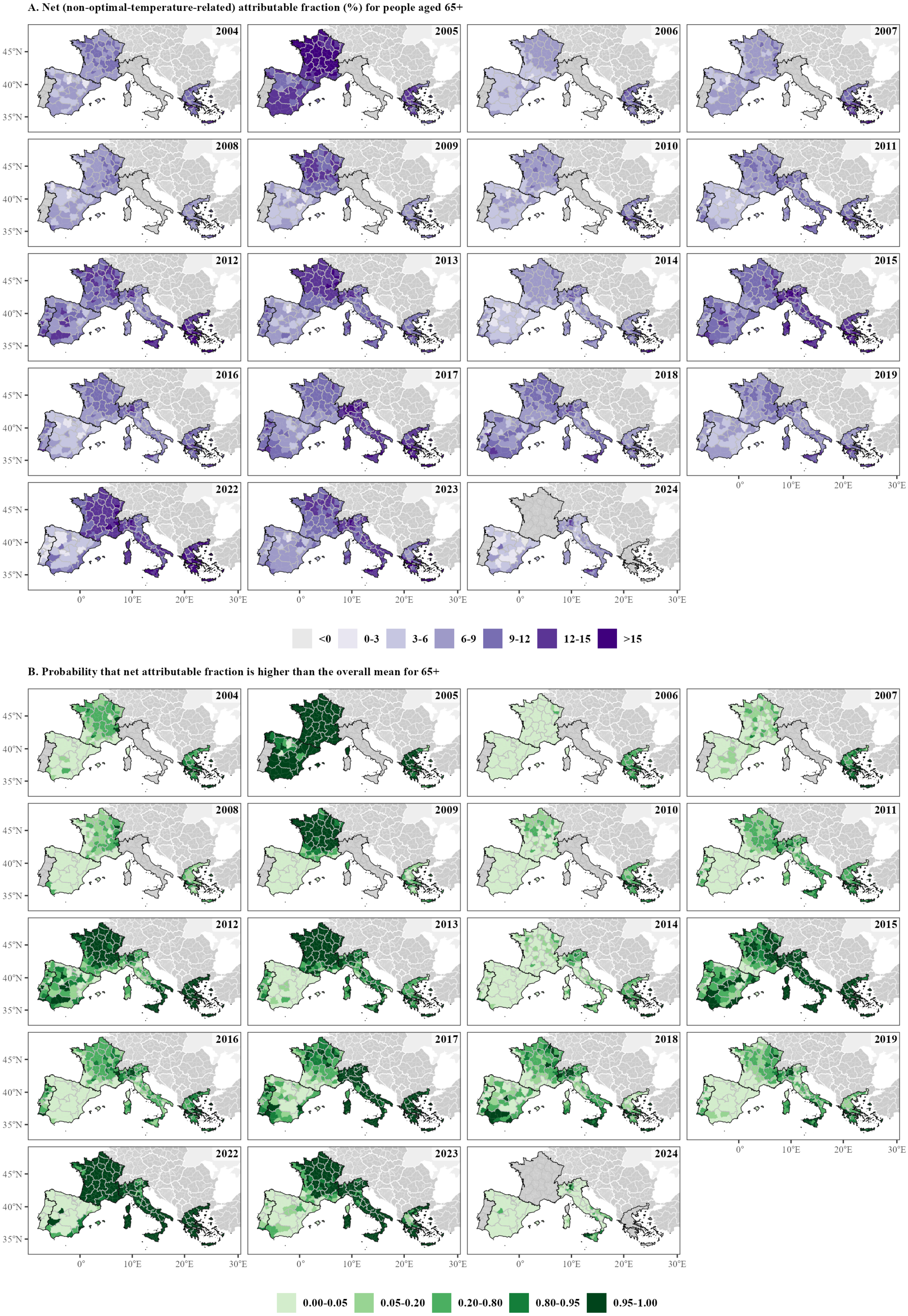

**Supplement Figure 20: A. Spatio-temporal distributions of median loss in life expectancy (LLE, in months) due to heat exposure for people aged at 65; B. The posterior probability of heat-related LLE is higher than the overall mean for those aged 65 across all countries.**

**A. Heat-related loss in life expectancy (in months) for people aged at 65**

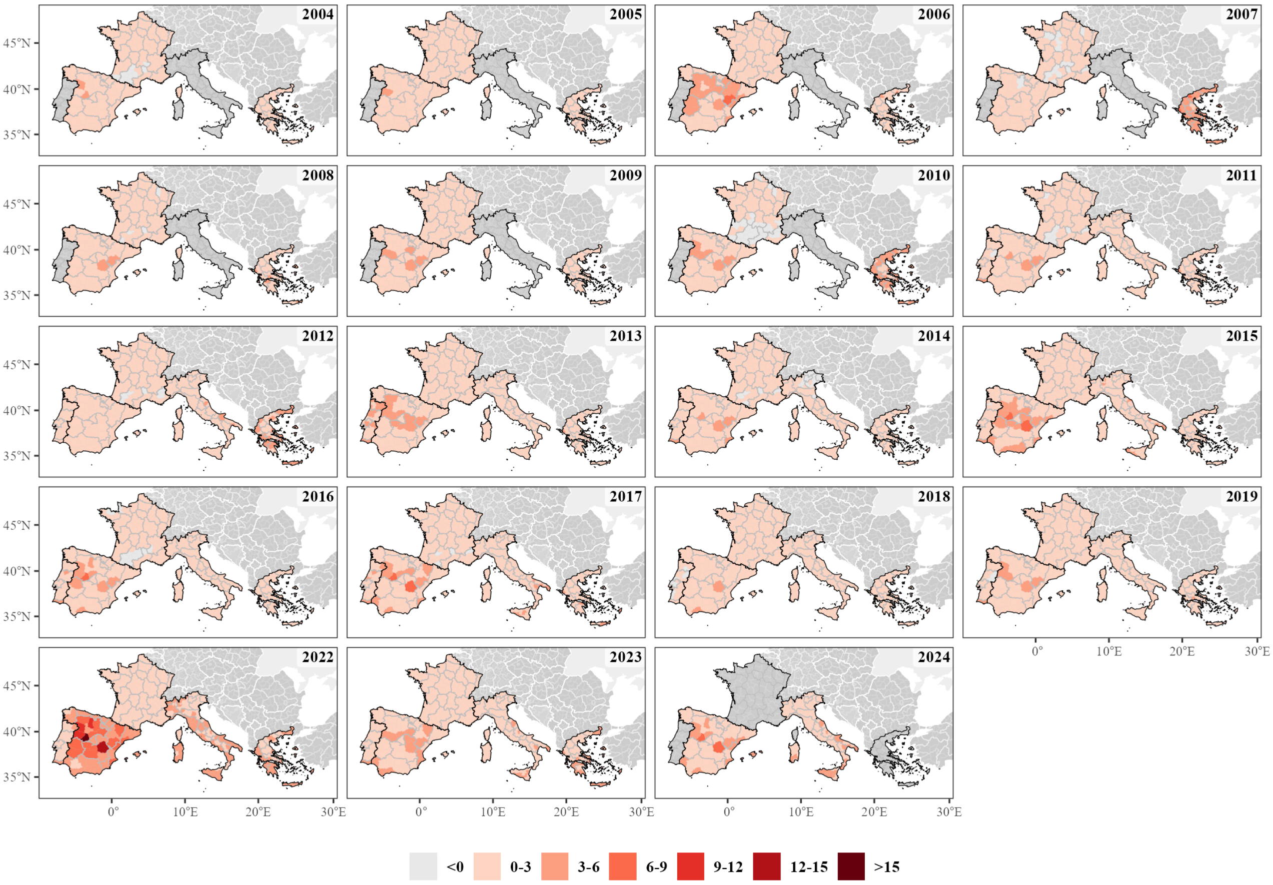


**B. Probability that heat-related loss in life expectancy is higher than the overall mean for people at 65**

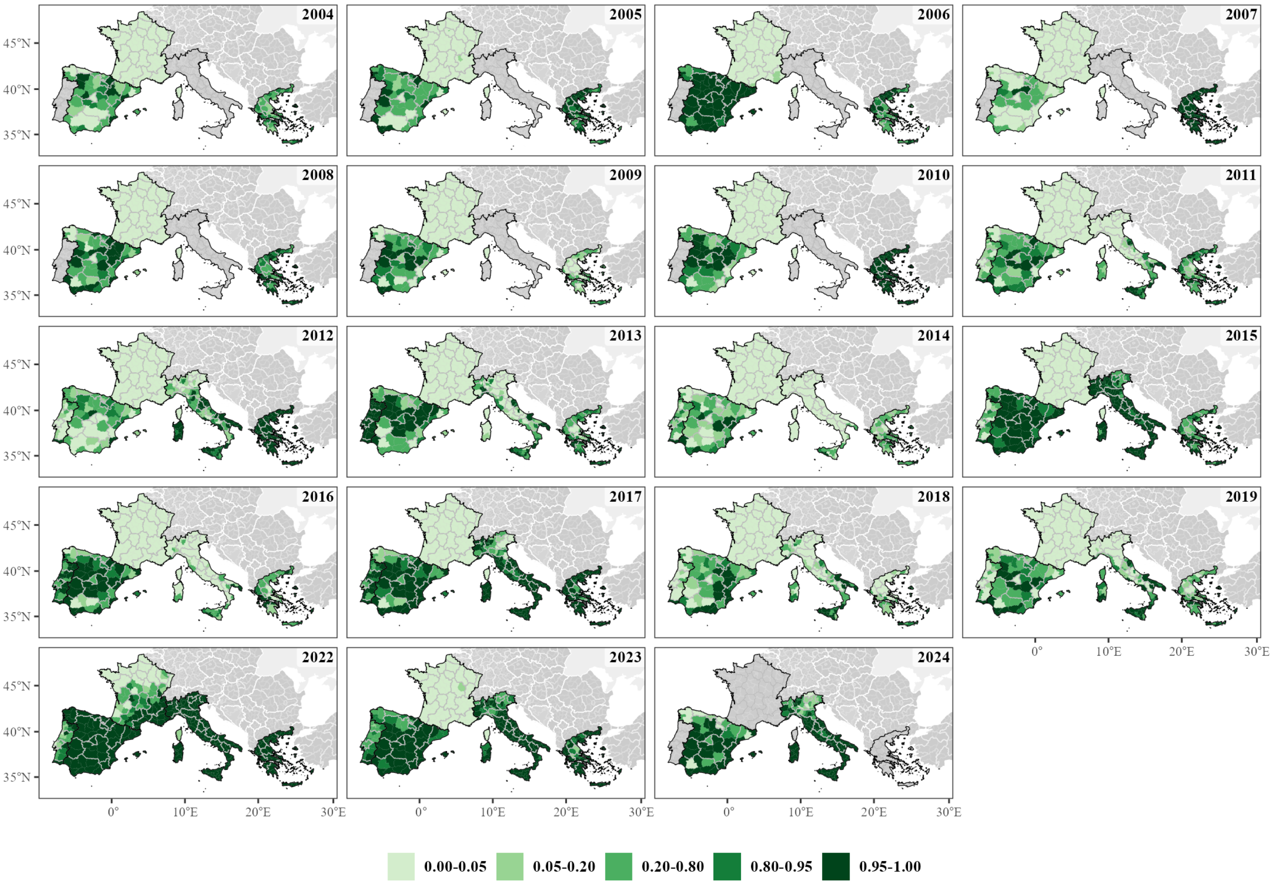

**Supplement Figure 21: A. Spatio-temporal distributions of median loss in life expectancy (LLE, in months) due to cold exposure for people aged at 65; B. The posterior probability of cold-related LLE is higher than the overall mean for those aged 65 across all countries.**

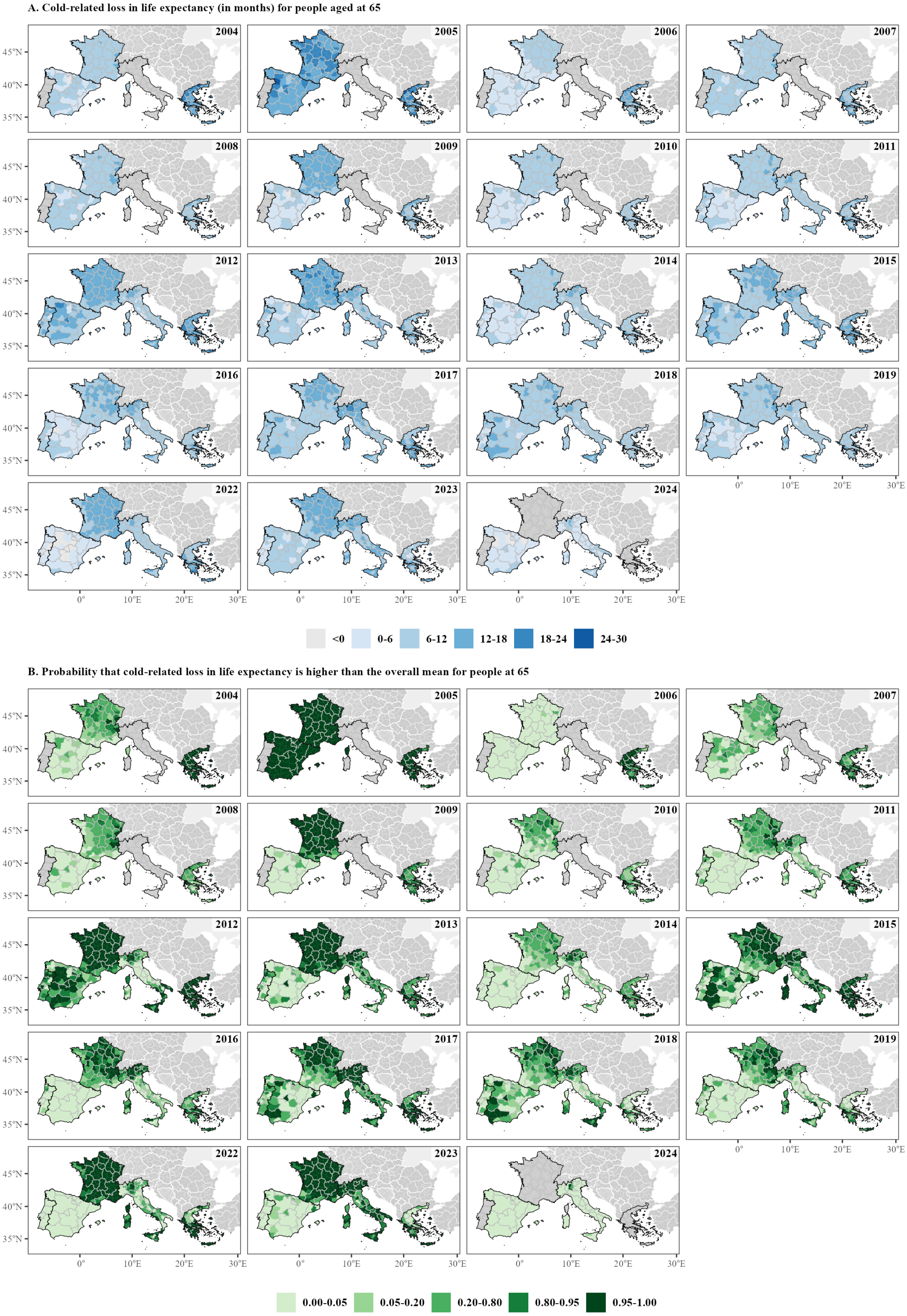

**Supplement Figure 22: A. Spatio-temporal distributions of median net loss in life expectancy (LLE, in months) due to non-optimal temperature exposure for people aged at 65; B. The posterior probability of net LLE is higher than the overall mean for those aged 65 across all countries.**

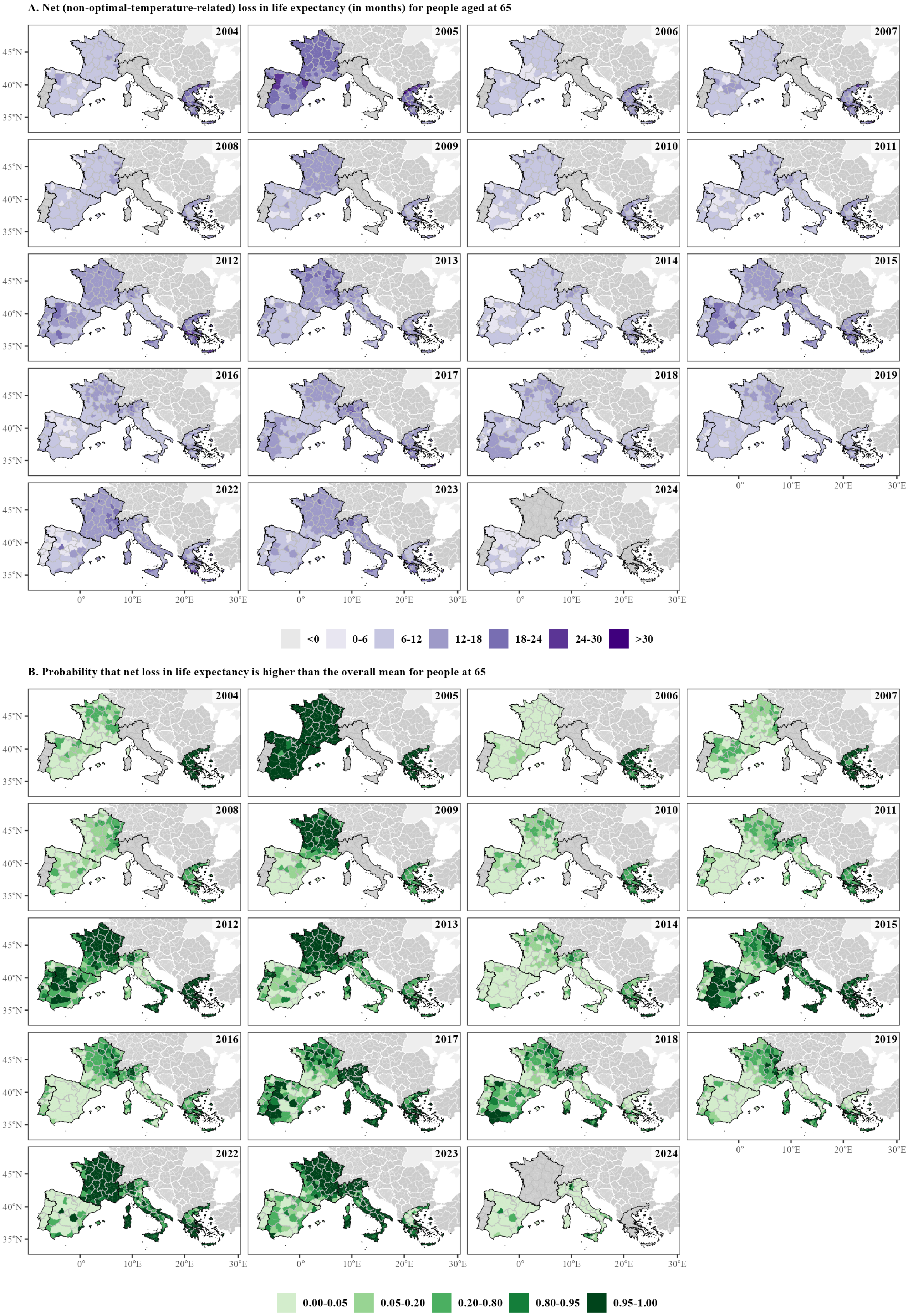
